# Cross-Validated Generalized Leverage and the Optimism of Naive Cross-Validation for Clinical Prediction Models with Fixed and Repeated-Measures Predictors

**DOI:** 10.64898/2026.12.27.26371548

**Authors:** Joseph L. Hagan

## Abstract

**Background:** Clinical prediction models are often developed from data in which each subject contributes repeated measurements, time-invariant (fixed) baseline characteristics, and a single binary outcome. Naive cross-validation assigns rows rather than subjects to folds, placing the same subject in training and held-out data.

**Methods:** A Monte Carlo simulation of 567 conditions compared naive and subject-level cross-validation for fixed-only, longitudinal-only, and mixed predictor sets under penalized logistic regression and gradient boosted trees. Cross-validated generalized leverage, the change in a subject’s held-out prediction when its outcome is changed, was related to Brier optimism through the covariance-penalty identity, verified in a separate simulation. A neonatal retinopathy of prematurity cohort illustrated the methods.

**Results:** Fixed-only naive optimism averaged +0.071 AUROC units under penalized logistic regression and +0.404 under gradient boosted trees, and longitudinal-only optimism at an intraclass correlation of 0.9 matched it under the linear learner. The identity held for both learners. The naive minus subject-level Brier gap overstated the penalty under penalized logistic regression (ratio 0.83 to 0.98) and could overstate or understate it under gradient boosted trees (0.87 to 1.20). For penalized logistic regression, a closed-form approximation in sample size, observations per subject, and within-subject dependence was within 8% of simulated leverage. Two fixed covariates identified every subject in the empirical cohort.

**Conclusions:** Fixed baseline covariates are a source of cross-validation leakage in their own right, the limiting case of within-subject dependence. Generalized leverage quantifies this leakage for any deterministic learner, and subject-level cross-validation, which removes it, is the recommended default.

## 1. Introduction

Time-invariant (fixed) baseline covariates are ordinarily regarded as innocuous adjustment variables whose inclusion carries no implication for internal validation. Where an analytic dataset is stored with one row per observation, as intensive care data ordinarily are, that view is mistaken. In the simulations reported here, a set of baseline covariates containing even a single continuous variable was sufficient, under a flexible learner, to drive cross-validated discrimination to the upper bound of its scale in the complete absence of any repeated-measures predictor. The leakage is created by the replication of rows rather than by the longitudinal predictors, and it therefore survives their removal. An investigator who, having understood that repeated measurements must not be split across cross-validation folds, removes them from the predictor set yet cross-validates the resulting baseline-covariate model on the unaltered row-per-observation file has not thereby escaped the problem.

Clinical prediction models are frequently developed from datasets in which each subject contributes a single binary outcome together with both fixed baseline characteristics and repeated measurements accumulated over time. In the neonatal intensive care unit, physiological indices of oxygenation derived from continuous monitoring are analyzed alongside birth weight, gestational age, and Apgar score, and the same structure arises wherever serial biomarkers or repeated clinic visits are combined with immutable subject-level attributes. This structure poses a specific problem for internal validation.

Valid cross-validation requires that training and test folds share no information (Kapoor and Narayanan, 2023). In the presence of repeated measurements, this requirement is violated by naive cross-validation, which assigns individual observations rather than subjects to folds, so that multiple observations from the same subject may be distributed across training and test folds. That such partitioning inflates apparent discrimination is well established, having been demonstrated for mobile-sensor and wearable data (Saeb et al., 2017), for repeated smartphone recordings (Tougui et al., 2021), for neuroimaging features (Rosenblatt et al., 2024), and for continuous physiological monitoring (Hagan, 2026a).

Chaibub Neto et al. (2019) named the underlying phenomenon identity confounding, quantified its magnitude by permutation, and separated the contributions of disease recognition and subject identification to the area under the curve. Subject-level partitioning, which assigns all observations from a subject to the same fold, is the standard remedy. The mechanism is treated here as a source of optimism in an internal validation estimate rather than as a confounder of an association.

What that literature locates in the repeated measurements themselves, and what is examined here, are not the same thing. A fixed covariate is constant across every observation from a subject, so its intraclass correlation attains its maximum value of one, while its lag-1 autocorrelation is undefined rather than equal to one. Each subject’s fixed-covariate values therefore constitute a fingerprint replicated identically across all of that subject’s observation rows, and under naive partitioning the same fingerprint necessarily appears in both the training and the test fold (Figure 1). Whether that fingerprint distinguishes one subject from another is a separate and graded property, governed by the number and resolution of the fixed covariates and by cohort size. In the data privacy literature, combinations of ordinary attributes single out individuals with surprising frequency, ZIP code, sex, and date of birth jointly identifying approximately 87% of the United States population (Sweeney, 2002); the equivalence classes and uniqueness measures of that literature, which concerns disclosure risk rather than cross-validation, are adopted here by analogy. Among extremely low birth weight neonates, birth weight and gestational age are jointly continuous and are typically unique to each subject within a single-center cohort.

**Figure 1.**
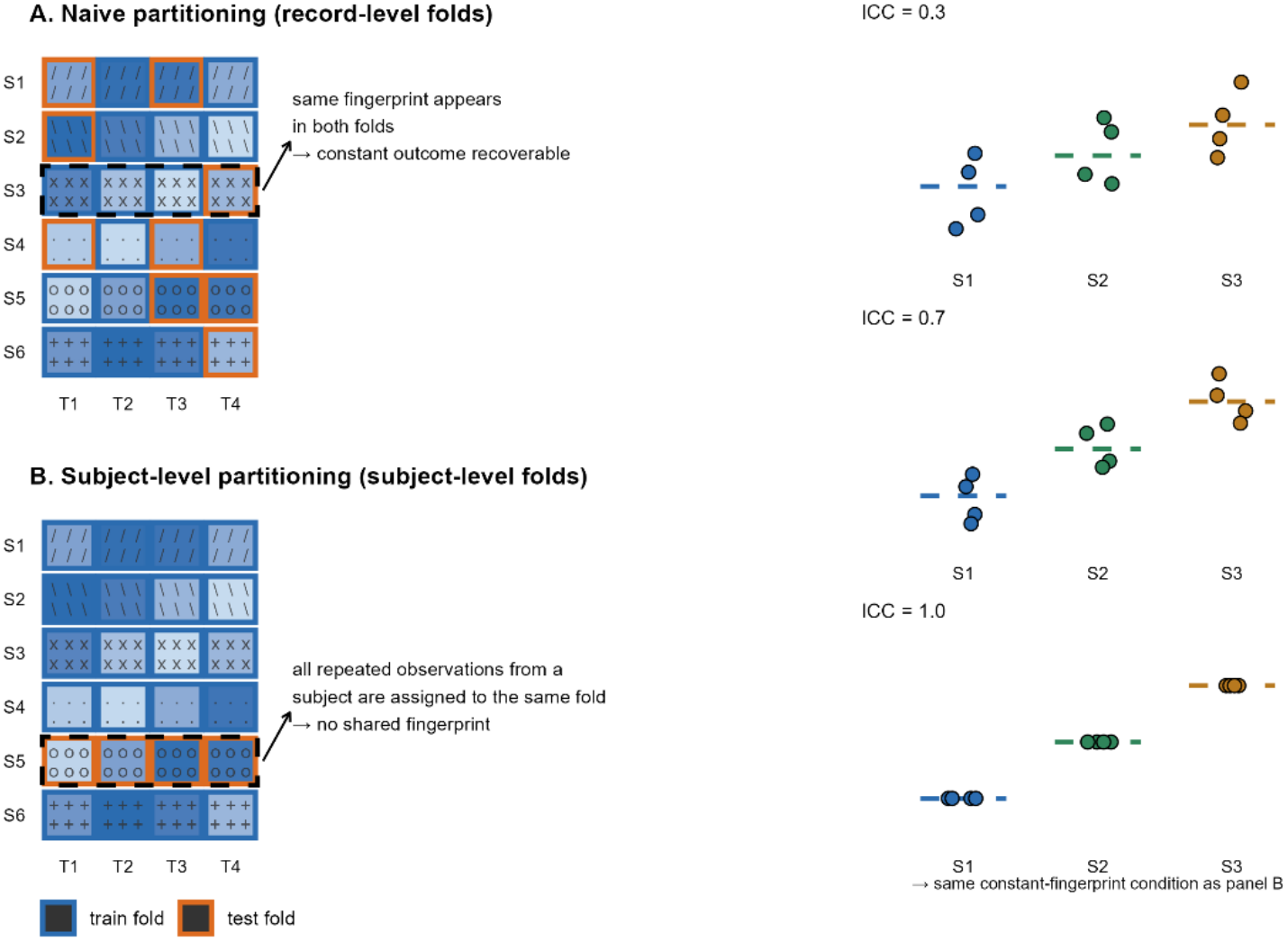
Mechanism of leakage from cross-fold subject overlap under naive partitioning. Conceptual schematic; values shown are illustrative and are not derived from the simulation described in Section 2 or from the empirical cohort described in Section 2.8. Six subjects (S1 to S6) each contribute four repeated observations (T1 to T4), shown as tiled rows. The repeating glyph within each tile represents the subject’s time-invariant fixed-covariate values, a fingerprint that is identical across every observation from that subject and distinct across subjects in this illustration; tile shading represents a longitudinal predictor value, which varies across time points within a subject and, at an intraclass correlation below one, across subjects. Tile border color denotes fold assignment (blue, train fold; orange, test fold). Panel A shows naive, record-level partitioning, under which individual observations are assigned to folds independently of subject membership; subject S3 (outlined) contributes observations to both folds, so its fingerprint appears on both sides of the partition and its outcome learned from the training-fold rows can thereby be associated with the test-fold rows bearing the same fingerprint. Panel B shows subject-level partitioning, under which all repeated observations from a subject are assigned to the same fold; subject S5 (outlined) illustrates that no fingerprint is shared across the partition. Panel C decomposes total predictor variance into its between-subject and within-subject components at intraclass correlations of 0.3, 0.7, and 1.0 for three subjects (S1 to S3); points denote repeated observations and dashed lines denote subject means. As the intraclass correlation approaches one, within-subject spread vanishes and subjects become fully separated, reproducing the constant-fingerprint condition of panels A and B.

This study reports three findings. First, in data structured as repeated observations clustered within subject, with a binary outcome fixed at the subject level, fixed baseline covariates alone produce substantial optimism under naive cross-validation, even when no repeated-measures predictor is included in the model.

Second, that optimism is not a separate phenomenon from the leakage already described for repeated measurements but its limiting case. Both arise from one structural source, cross-fold subject overlap, whose consequences are governed by within-subject dependence as indexed by the intraclass correlation, the fixed-covariate case being the limit in which within-subject constancy is complete. The central prediction of that account, that the two regimes converge as the intraclass correlation approaches one, was tested directly.

Third, that overlap is exploited through two pathways that are separated by learner flexibility. A learner that partitions the covariate space can isolate an individual fingerprint and recall its outcome, so its optimism is governed by whether subjects are recognizable; this recognition pathway corresponds to what Chaibub Neto et al. (2019) termed identity confounding. The optimism of a linear learner arises instead from cross-leverage, the dependence of a held-out prediction on the same subject’s training rows, and is largely indifferent to whether subjects are recognizable.

That row-level partitioning inflates estimated performance when subjects contribute multiple rows is established (Saeb et al., 2017; Chaibub Neto et al., 2019); the contribution here is to explain and quantify that inflation. These findings are given a formal basis through cross-validated generalized leverage, G_i_, the change in a subject’s held-out cross-validated prediction when that subject’s own outcome is changed. Through the covariance-penalty identity of Efron (2004), the expected same-predictor Brier optimism of a cross-validation procedure equals a penalty in G_i_, which is exactly zero under subject-level partitioning. The penalty is related exactly to the observed difference between naive and subject-level Brier scores, which it can exceed or fall short of depending on the learner, and for penalized logistic regression its expected size is approximated in closed form through the intraclass correlation and autocorrelation of the predictors, with fixed predictors as the limiting case. The approach is closely related to the covariance-based correction of cross-validation for correlated data (Rabinowicz and Rosset, 2022; Yuval and Rosset, 2025), and differs from it in applying exactly, by outcome flipping, to any deterministic learner when a binary outcome is shared by all rows of a subject.

A factorial Monte Carlo simulation was accordingly conducted across three predictor configurations, two learners, and a range of sample sizes, predictor counts, dependence parameters, signal strengths, and signal allocations, supplemented by two further factorials manipulating fixed-predictor composition and the degree of penalization, and a separate simulation verified the covariance-penalty identity and its decomposition for both learners. The framework was illustrated using a cohort of extremely low birth weight infants in whom fixed baseline characteristics and daily oxygenation measurements were used to predict retinopathy of prematurity. This study extends the companion paper (Hagan, 2026a), which characterized optimism under naive cross-validation for longitudinal-only predictor models, by examining fixed covariates as a source of the same optimism and by placing both within a common framework indexed by the intraclass correlation. Subject-level partitioning removed the problem in every configuration examined and follows as the practical recommendation.

## 2. Methods

The simulation study is described using the ADEMP structure (Morris et al., 2019). The aim was to quantify the optimism of naive cross-validation attributable to cross-fold subject overlap when predictors are fixed, longitudinal, or both, and to determine how that optimism depends on within-subject dependence and learner flexibility (Section 2.2). The data-generating mechanisms produced a subject-level binary outcome from fixed predictors, from longitudinal predictors with a specified intraclass correlation and lag-1 autocorrelation, or from both (Section 2.1), at fixed design points and not a random sample of conditions. The estimand was the out-of-sample discrimination (AUROC_ext_) and Brier score (Brier_ext_) of the model fitted to the full simulated cohort, evaluated on an independent cohort of 5,000 subjects generated from the same mechanism (Section 2.1). The methods evaluated were naive 10-fold and subject-level 10-fold cross-validation, applied to penalized logistic regression and gradient boosted trees (Section 2.3). The performance measure was optimism, the bias of the cross-validated estimate relative to the estimand, defined as the cross-validated AUROC minus AUROC_ext_ (and, on the Brier scale, Brier_ext_ minus the cross-validated Brier score, so that positive values denote optimism) and summarized as the mean across 500 iterations per condition together with its Monte Carlo standard error (Section 2.3). The number of iterations was chosen so that the Monte Carlo standard error of mean naive optimism would be small relative to the effects of interest (Section 3).

### 2.1 Data-generating model

For each simulated cohort of n subjects, p_F_ time-invariant fixed predictors were drawn independently from a standard normal distribution, each having an intraclass correlation of one by construction. For each subject, p_L_ longitudinal predictors were generated at T = 30 equally spaced time points as *x_ilt_* = *b_il_* + *e_ilt_*, with *b_il_* ∼ *N*(0, ICC) and e_ilt_ following an AR(1) process with lag-1 correlation ρ and innovation variance (the variance of the independent error increments at each time step) (1 − ICC)(1 − ρ^2^), so that the marginal variance equals one. The binary outcome was generated from a Bernoulli distribution with subject-level probability 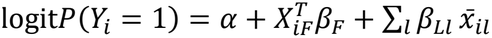, where x̄_il_ denotes the subject mean of longitudinal predictor l. The intercept was calibrated by bisection on an independent reference cohort of 5,000 subjects to achieve a target prevalence of 48.0%, deliberately anchored to the primary outcome rate in the complete-case analytic sample used for the empirical illustration (48 of 100 subjects, Section 2.8) rather than to the full enrolled cohort of 101. The realized mean across all conditions was 0.480 (range 0.472 to 0.487).

Coefficient vectors were derived in closed form from a target total R^2^ and a target signal allocation rather than by numerical solution. With *V_η_* = (*π*^2^/3)*R*^2^/(1 − *R*^2^) denoting the target variance of the linear predictor and q the target fixed-signal proportion, fixed coefficients were set to 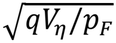 and longitudinal coefficients to 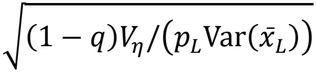, using the exact variance of an AR(1) subject mean,

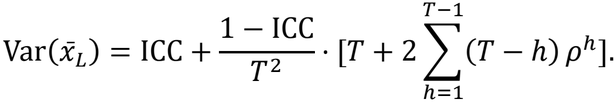

The approximate form ICC + (1 − ICC)/T, which holds only when ρ = 0, was not used because substituting it would confound signal strength with the dependence parameters. Because the longitudinal coefficients are scaled by the reciprocal square root of this variance, the variance of the linear predictor equals V_η_ exactly at every combination of ICC and ρ, so that the latent signal strength, and hence the Bayes-optimal discrimination attainable under the data-generating model, is fixed across the dependence parameters by construction and variation in optimism across ICC or ρ is attributable to the dependence structure itself. For each iteration the model was additionally fitted to the full simulated cohort and evaluated on an independent cohort of 5,000 subjects generated from the same model. The resulting quantity, denoted AUROC_ext_, is the out-of-sample discrimination of the full-data model, not the Bayes-optimal discrimination, and serves as the external benchmark against which cross-validated estimates are compared. The intercept-calibration and evaluation cohorts were regenerated within every iteration and seeded independently of each other and of the training cohort, as documented in the code repository.

### 2.2 Factorial design

Three arms isolate the two leakage regimes and their combination. In Arm A, only fixed predictors were included, and in Arm B, only longitudinal predictors were included, with the other predictor type absent from the design matrix entirely rather than present with zero coefficients, since a predictor replicated within subject can contribute to leakage regardless of its association with the outcome.

Arm A varied p_F_ ∈ {2, 5, 10}, *R*_total_^2^ ∈ {0.05, 0.15, 0.30}, and n ∈ {50, 100, 200}, yielding 27 conditions in which all optimism is attributable to cross-fold subject overlap acting on fixed covariates alone. Arm B varied p_L_ ∈ {2, 5}, ICC ∈ {0.3, 0.7, 0.9}, ρ ∈ {0.3, 0.7}, and the same R^2^ and n levels, yielding 108 conditions. The intraclass correlation of 0.9 was included specifically to test the limiting-case prediction: if the two regimes arise from a common structural source, Arm B optimism should increase monotonically with the intraclass correlation and approach Arm A values as that correlation approaches one. Arm C varied (p_F_, p_L_) ∈ {(2,2), (5,2), (5,5), (10,5)}, signal allocation ∈ {fixed-dominant (q = 0.7), longitudinal-dominant (q = 0.3), balanced (q = 0.5)}, ICC ∈ {0.3, 0.7}, ρ ∈ {0.3, 0.7}, and the same R^2^ and n levels, yielding 432 conditions. Each condition was evaluated across 500 iterations for each learner. Signal strength was varied to evaluate the generalizability of the leakage patterns across a range of predictive strength, and was not a primary focus of the study.

Because the three arms generate separate datasets with independently drawn outcomes, comparisons among arms are unpaired and are interpreted as comparisons of condition-level means rather than as paired contrasts. Arm C is used for descriptive characterization of optimism across the design space; redundancy between the two regimes is addressed by the model-free diagnostic of Section 2.5 and by the leverage measurements of the validation simulation (Section 2.7).

### 2.3 Learners and cross-validation

Two learners were evaluated. The lower-flexibility learner was logistic regression fitted in glmnet with a fixed ridge penalty λ = log(1 + 1/n)/n. Because log(1 + 1/n) is approximately 1/n, this rule yields a penalty of order n^−2^, which is numerically negligible: at n = 200 it is approximately 1.25 × 10^−5^. The penalty is retained for numerical stability rather than as a substantive shrinkage device, and the learner is therefore described as penalized logistic regression rather than as ridge logistic regression. A sensitivity analysis of the penalty rule for this learner is reported in Section 3.7. The higher-flexibility learner was gradient boosted trees (XGBoost) with maximum depth 4, learning rate 0.1, 50 rounds, and subsampling of 0.8 for both rows and columns.

Both learners were fitted on row-level data, with subject-level predictions obtained by averaging within-subject row predictions after each fold and after full-model evaluation on the test cohort. Hyperparameters were computed once from the full condition’s subject count and held fixed across the full fit and every fold under both cross-validation strategies, so that any difference between strategies is attributable to the partitioning and not to fold-size-dependent hyperparameter drift.

Naive 10-fold cross-validation assigned individual observations to folds at random, and subject-level 10-fold cross-validation assigned all observations from a subject to the same fold. With T = 30 rows per subject, naive assignment places the rows of essentially every subject in more than one fold (Appendix A.6), so that each subject contributes to both training and held-out data. The two strategies train on the same number of observation rows, approximately 90% of the total, and differ in the number of distinct subjects represented: subject-level folds train on approximately 90% of the subjects, whereas naive folds train on rows from essentially all subjects. Cross-validated AUROC was computed, as is conventional, from the held-out predictions pooled across folds. Pooling predictions from different fold models biases the AUROC downward even in the absence of leakage, because the class proportions of each training fold and its held-out fold are negatively correlated (Parker et al., 2007; Airola et al., 2011); in the limiting case of an intercept-only model under leave-one-cluster-out partitioning, every held-out event receives a lower predicted probability than every held-out nonevent and the pooled AUROC is 0. Small negative subject-level AUROC optimism is therefore expected. A diagnostic simulation in fixed-only conditions (p_F_ ∈ {2, 5}, *R*_total_^2^ ∈ {0, 0.05, 0.30}, n ∈ {50, 200}; 200 iterations per condition) separated this pooling effect from the effect of the smaller training sample, by also evaluating each subject-level fold model on the external cohort, and compared the pooled estimate with the mean within-fold AUROC and with leave-pair-out cross-validation, which holds out one event and one nonevent together and compares their predictions from the same model (Airola et al., 2011). Leave-one-cluster-out cross-validation was excluded from the simulation, its near-equivalence to subject-level 10-fold having been established across 162 conditions in the companion paper (Hagan, 2026a), and was retained for the empirical illustration only; optimism is accordingly not decomposed into a partitioning component and a residual internal-validation discrepancy as in the companion paper.

Optimism was additionally computed on the Brier scale, defined as Brier_ext_ (the Brier score of the full-data model evaluated on the same independent cohort used for AUROC_ext_) minus Brier_naive_ or Brier_subject_ (the cross-validated Brier score under the corresponding partitioning strategy), so that positive values again denote optimism. Although Brier scores are likewise bounded, the scale remains sensitive to the magnitude of predicted probabilities rather than only their rank order, so it continues to resolve leakage-driven optimism after AUROC approaches its upper bound. Area under the ROC curve was computed with the orientation of the curve fixed in advance rather than selected from the data; the consequences of the data-adaptive alternative are reported in Section 3.7.

### 2.4 Fixed-predictor composition and penalty factorials

Two supplementary factorials were conducted. The first manipulated the composition (the number of continuous versus binary variables) of the fixed-predictor set while holding the total at five predictors, so that composition is not confounded with dimensionality. Five compositions were evaluated: all continuous, three continuous with two binary, two continuous with three binary, one continuous with four binary, and all binary. Binary predictors were generated at a prevalence of 0.5, which maximizes the number of distinct equivalence classes and therefore gives categorical predictors their best opportunity to produce leakage, and were scaled to unit variance so that the coefficient derivation of Section 2.1 applies unchanged. These were crossed with n ∈ {50, 100, 200} and *R*_total_^2^ ∈ {0.05, 0.15, 0.30} across 500 iterations for both learners. Longitudinal predictors were absent, so this factorial isolates the fixed-covariate regime as Arm A does. The equivalence-class structure of each simulated cohort was recorded using raw unbinned predictor values, comprising three summaries: the proportion of subjects in a singleton class, the number of distinct classes, and the size of the largest class. The all-continuous composition reproduces the Arm A conditions at five predictors and served as an internal validation.

The second factorial evaluated the sensitivity of the results to the penalty rule, across twelve conditions spanning the extremes of Arms A and B, at six penalty levels comprising the rule of Section 2.3 together with λ ∈ {10^−4^, 10^−3^, 10^−2^, 5 × 10^−2^, 0.2}, for the lower-flexibility learner only. The L_2_ norm of the fitted slope coefficients was recorded at each level as direct verification that shrinkage varied as intended.

### 2.5 Subject recognizability diagnostics

Two quantities computable from the design matrix before any model is fitted were evaluated as a priori indicators of leakage risk. Subject uniqueness is the proportion of subjects occupying a singleton equivalence class, computed from raw values where predictors are discrete and from quartile or decile binning where they are continuous, whereas the number of distinct classes and the size of the largest class (Section 2.4) describe the same partition at the level of the class structure. A fingerprint is defined as the vector of values that identify a subject, comprising the time-invariant fixed covariate values, the subject mean of each longitudinal predictor over a specified set of rows, or both. Fingerprint stability is the proportion of subjects whose fold-specific fingerprint, computed over held-out rows, has that same subject’s training-fold fingerprint as its nearest neighbor in Euclidean distance. Uniqueness is computed within the training fold and measures whether a subject can be singled out in covariate space; stability compares a subject’s held-out fingerprint with its training-fold fingerprints and thereby measures whether the subject remains recognizable across the partition, the property that naive partitioning makes available to a flexible learner. Both diagnostics may be applied to fixed covariates, to longitudinal predictors, or to their combination.

Stability was evaluated across an expanded grid, with ICC ∈ {0, 0.1, 0.3, 0.5, 0.7, 0.9, 0.95, 0.99, 1} crossed with ρ ∈ {0.3, 0.7}, p_L_ ∈ {2, 5}, and n ∈ {50, 100, 200}, and separately for joint fixed-and-longitudinal fingerprints across six fixed-predictor compositions. These compositions comprised one continuous predictor, two continuous predictors, two continuous and three binary predictors, five continuous predictors, five binary predictors, and no fixed predictors. Fingerprint stability was computed for the fixed fingerprint alone (s_F_), the longitudinal fingerprint alone (s_L_), and the joint fingerprint formed by concatenating the fixed and longitudinal predictors (s_joint_). At ICC = 1 the within-subject error vanishes and the predictor is constant within subject, so that level reproduces the fixed-covariate case exactly and serves as a built-in anchor. No model is fitted at any point in this diagnostic.

### 2.6 Cross-validated generalized leverage

The optimism of naive cross-validation was formalized through the dependence of each subject’s held-out prediction on that subject’s own outcome. Let y_i_ denote the binary outcome of subject i (i = 1, …, n), recorded once per subject and shared by all T rows of that subject. The cross-validated prediction of subject i, ŷ_i_, was defined as the mean of the predicted probabilities for its held-out rows, each obtained from the model fitted to the training data of the fold in which that row was held out; this is the subject-level aggregation used for the Brier score throughout this study. With the fold assignment, hyperparameters, and random seeds held fixed, and with no step of the analysis using the outcomes other than model fitting within each training fold, ŷ_i_ is a deterministic function of the predictors and of the outcome vector. Cross-validated generalized leverage was defined as

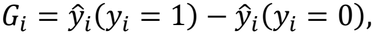

the change in the mean of subject i’s held-out predicted probabilities, each obtained from the model fitted to the corresponding training folds, when y_i_ is changed from 0 to 1 on all of its rows, with the outcomes of all other subjects unchanged. G_i_ is a finite-difference analogue of the generalized leverage of Wei et al. (1998), the derivative of a fitted value with respect to its own response, applied here to cross-validated rather than fitted predictions. It can be computed for any learner by repeating the cross-validation with the outcome flipped. Under subject-level partitioning all rows of subject i are held out together, the training data for that fold contain no information on y_i_, and G_i_ = 0 exactly. Under naive partitioning the rows of a subject are almost always divided among several folds (the probability is 1 − *k*^1−*T*^ for k folds and independent random assignment of rows), so the training data used to predict a held-out row include other rows of the same subject carrying the same outcome, and G_i_ is in general not zero. Leakage was accordingly defined as dependence of held-out predictions on their own outcomes (G_i_ not identically zero). G_i_ can be negative for an individual subject, so a nonzero G_i_ indicates leakage without guaranteeing positive optimism.

The consequence for optimism follows from the covariance-penalty identity of Efron (2004). Let p_i_ denote the probability that y_i_ = 1 given the quantities that generate the outcome. The same-predictor optimism of a cross-validated Brier score was defined as

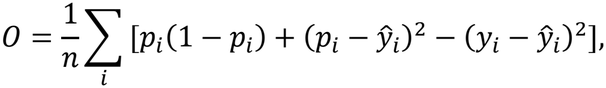

the expected Brier score of the same predictions against independent new outcomes at the same predictor values minus the observed cross-validated Brier score. Because a cross-validated prediction is linear in a binary own outcome, with slope G_i_, the optimism theorem of Efron (2004, equations 3.13 and 3.14) and the Bernoulli form of the conditional covariance (equation 3.21) give

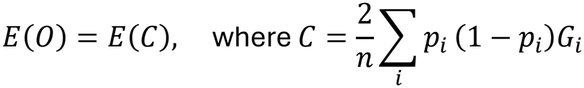

is the covariance penalty. The identity holds in expectation for any learner with fixed seeds, linear or adaptive, and requires no assumption about the learner. Under subject-level partitioning C = 0, so the expected same-predictor optimism of subject-level cross-validation is zero. The identity is due to Efron (2004); its application to the cross-validated prediction rule is what is used here. For a predictor that is linear in the outcomes, the penalty coincides with the covariance-based correction of cross-validation for correlated data derived by Rabinowicz and Rosset (2022), specialized to a binary outcome shared by all rows of a subject; the relation is discussed in Section 4.6.

The penalty was related to the quantity observed in practice, the difference between the subject-level and naive cross-validated Brier scores, Δ = B_S_ − B_N_, by an exact decomposition (Appendix A.5):

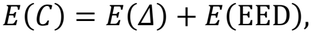

where 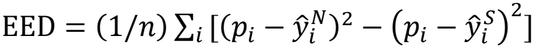 is the estimation-error difference between the naive and subject-level predictions. On average, the observed gap therefore overstates the optimism attributable to leakage when naive predictions are closer to the true probabilities than subject-level predictions (EED < 0), and understates it when they are farther away (EED > 0). Because the two procedures also differ in their training samples, EED describes the two procedures as run and does not isolate an effect of leakage.

Proposition 1 (first-order leverage of penalized logistic regression). Suppose that rows are assigned to folds of fixed size by exchangeable random partitioning, that the standardized predictors are mutually uncorrelated, that penalization is negligible relative to the likelihood curvature, and that the fitted Bernoulli variances are approximately constant.

Then, to first order and averaging over predictor generation and fold assignment as well as outcomes, *E*(*G_i_*) ≈ [(*T* − 1)/(*nT* − 1)](1 + ∑_*d*_ *r̄_d_*), where r̄_d_ is the average correlation of predictor d between distinct rows of the same subject: 1 for a fixed predictor and ICC + (1 − ICC)ρ̄_T_ for a longitudinal predictor, with ρ̄_T_ the average of ρ raised to the lag over pairs of rows (Appendix A.7). For an intercept-only model that predicts the training-fold event proportion the result is exact, E(G_i_) = (T − 1)/(nT − 1), so that even a model without predictors exploits cross-fold subject overlap. The between-subject (ICC) and within-subject (ρ) components of within-subject covariance therefore determine the size of G_i_ directly, and a fixed predictor contributes as a longitudinal predictor with ICC = 1. The approximation applies when the number of predictors is small relative to the number of subjects and slightly underestimates leverage when each subject contributes few rows (Section 3.5); for fixed predictors and large T it reduces to (p + 1)/n. For gradient boosted trees no closed form is available, and G_i_ was computed by outcome flipping.

The identity concerns same-predictor error (new outcomes at the same predictor values), which differs from the external benchmark used elsewhere in this study (new subjects and a model refitted to the full sample), and it applies to the Brier score, not to the AUROC. Three quantities are therefore distinguished: same-predictor Brier optimism, to which the identity applies exactly; external AUROC and Brier optimism, the quantities reported for the factorial simulation; and the observed naive-minus-subject-level gap, the only one available in practice. The difference between the same-predictor and external targets was estimated empirically (Section 3.5). In the simulation the true p_i_ were known. In the empirical illustration they were replaced by estimates, which corresponds to Efron’s plug-in estimate (equation 3.22, the “Steinian”), and the resulting penalty was treated as approximate. The notation used in Sections 2.6 and 2.7 and in Appendix A is summarized in Table 1.

**Table 1.** Notation for cross-validated generalized leverage (Sections 2.6 and 2.7, Appendix A).

| **Symbol** | **Definition** |
|---|---|
| $\hat{y}_i^N, \hat{y}_i^S$ | Subject-level cross-validated prediction under naive and subject-level partitioning |
| G<sub>i</sub> | Cross-validated generalized leverage, ŷ<sub>i</sub>(y<sub>i</sub> = 1) − ŷ<sub>i</sub>(y<sub>i</sub> = 0) |
| O<sub>N</sub>, O<sub>S</sub> | Same-predictor Brier optimism under naive and subject-level partitioning |
| C | Covariance penalty, (2/n) ∑ p<sub>i</sub>(1 − p<sub>i</sub>) G<sub>i</sub> |
| B<sub>N</sub>, B<sub>S</sub> | Cross-validated Brier score under naive and subject-level partitioning |
| Δ | Brier partitioning gap, B<sub>S</sub> − B<sub>N</sub> |
| EED | Estimation-error difference, $(1/n)\sum[(p_i - \hat{y}_i^N)^2 - \left(p_i - \hat{y}_i^S\right)^2]$ |
| Cross-fold subject overlap | A subject contributes rows to both the training and test folds |
| Row-level matching rate | Proportion of held-out rows whose nearest training row (standardized predictors) belongs to the same subject |

### 2.7 Validation of the covariance-penalty identity

A separate simulation was conducted to verify the identity of Section 2.6 for both learners, to estimate the components of the decomposition, and to evaluate the linear-learner approximation. The data-generating model, learners, hyperparameter rules, and 10-fold fold-assignment functions were those of Sections 2.1 to 2.3, with T = 30 rows per subject and a target prevalence of 0.48. Twenty-four main conditions crossed sample size (n = 50, 200) and total signal (R^2^ = 0.15, 0.30) with three predictor sets: fixed-only (p_F_ = 5), longitudinal-only (p_L_ = 5; ICC 0.3, 0.7, 0.9; ρ = 0.7), and mixed (p_F_ = p_L_ = 5 with balanced signal allocation; ICC 0.3, 0.7; ρ = 0.7). Four sensitivity conditions set ρ = 0.3 for the longitudinal-only and mixed sets at ICC 0.7 (n = 50, 200; R^2^ = 0.15). Each condition was replicated 100 times for each learner. An extension of eight conditions with n = 50 evaluated Proposition 1 as the number of rows per subject varied (T = 2, 5, and 10 at R² = 0.15) and evaluated the identity without signal (T = 30 and R² = 0), for the fixed-only (p_F_ = 5) and longitudinal-only (p_L_ = 5; ICC 0.7; ρ = 0.7) sets. Each extension condition was replicated 100 times for each learner, and the leverage of an intercept-only model was computed exactly from each realized fold assignment.

In each replicate, naive and subject-level cross-validated predictions were obtained, and G_i_ was computed for every subject by repeating the cross-validation with that subject’s outcome changed on all of its rows, holding the fold assignment, hyperparameters, and seeds fixed. Because the true probabilities p_i_ were known, the same-predictor optimism O and the covariance penalty C were computed directly, together with Δ and EED. As controls, G_i_ was also computed under subject-level partitioning for three subjects per replicate, where it must equal zero, and each naive cross-validation was repeated with the same seed to confirm that the learner was deterministic. External Brier optimism was computed against an independent cohort of 5,000 subjects with a model refitted to the full sample, as in the main simulation, and the difference between external and same-predictor optimism was recorded as the remainder. AUROC optimism and a row-level matching rate (the proportion of held-out rows whose nearest training row, in standardized predictors, belongs to the same subject, a row-level counterpart of the fingerprint stability statistic of Section 2.5) were recorded for comparison. Condition-level results are means over replicates, with Monte Carlo standard errors (MCSE) computed as the standard deviation divided by the square root of the number of replicates.

### 2.8 Empirical illustration

The framework was illustrated using a retrospective cohort of extremely low birth weight infants admitted to a tertiary neonatal intensive care unit between 2016 and 2020 (Srivatsa et al., 2022). Of the 101 infants who met the enrollment criteria in the source study (53 with no retinopathy of prematurity, 33 with mild disease, and 15 with severe disease), 100 remained after complete-case restriction across the fixed and longitudinal predictor sets, one subject having been excluded for a missing five-minute Apgar score. Daily simultaneous measurements of fractional inspired oxygen and peripheral oxygen saturation over the first 60 days of life yielded seven oxygenation predictors. The oxygenation predictors summarized the daily measurements through day 60 of life. The primary outcome was any retinopathy of prematurity (48 of 100 subjects) and the secondary outcome was severe retinopathy (15 of 100). Fixed predictors were birth weight, gestational age, five-minute Apgar score, Hispanic ethnicity, and four maternal race indicators; sex was unavailable, which is noted as a limitation. After complete-case restriction, 5,567 observation-rows from 100 subjects remained, with a median of 57 observations per subject. Of the 186 excluded observation-rows, 48 belonged to the subject with a missing five-minute Apgar score and 138 (from 39 other subjects) were days with a missing fractional inspired oxygen value or a dependent index.

Three predictor configurations, comprising fixed-only, longitudinal-only, and mixed, were evaluated under both learners and under three cross-validation strategies. Naive and subject-level fold assignments were replicated 50 times to obtain stable estimates, with percentile intervals summarizing variability across fold assignments conditional on the observed cohort; these are not confidence intervals for population performance. Leave-one-cluster-out cross-validation served as the reference estimator of out-of-sample performance, since by excluding each subject entirely from the data used to generate that subject’s predictions it eliminates leakage from cross-fold subject overlap by construction, and no independent test cohort was available. Because the leave-one-cluster-out AUROC pools predictions from different models, it shares the downward bias described in Section 2.3, so leave-pair-out estimates were also computed for the fixed-only configurations as a second reference without pooling bias. Ninety-five percent confidence intervals for the leave-one-cluster-out AUROC estimates were computed by the method of DeLong et al. (1988). Because each held-out prediction arises from a different fitted model, these intervals are approximate; in the companion paper, DeLong and subject-level bootstrap intervals for a leave-one-cluster-out AUROC nearly coincided (Hagan, 2026a). For comparison, the between-iteration variability of subject-level cross-validated AUROC across simulated cohorts of 100 subjects (fixed-only predictors, penalized logistic regression) is reported in Supplementary Table S11. A reduced configuration limited to birth weight and gestational age together with mean daily inspired oxygen and mean daily saturation was evaluated as a sensitivity analysis matched to a simulated condition; because this configuration did not require the five-minute Apgar score, all 101 subjects were retained.

### 2.9 Software

Analyses were conducted in R 4.6.1 using glmnet (Friedman et al., 2010; version 5.0), xgboost (Chen and Guestrin, 2016; version 3.2.1.1), and pROC (Robin et al., 2011; version 1.19.0.1), with the factorial parallelized across conditions using future (version 1.70.0) and furrr (version 0.4.0) and results written incrementally with checkpointing. The completed run comprised 567,000 result rows, with 500 valid iterations for every one of the 1,134 condition-by-learner combinations, verified free of duplicate or malformed keys before analysis. Simulation code is available at https://github.com/JosephHaganScD/mixed-predictors-cv (Hagan, 2026b). The cawCV package (Hagan, 2026d; DOI: 10.5281/zenodo.20789601) implements the subject-level cross-validation framework.

### 2.10 Use of artificial intelligence tools

The author wrote the initial version of the manuscript. Claude Opus 5.5 (Anthropic, San Francisco, CA, USA) was subsequently used to assist with revising and editing portions of the manuscript text, and troubleshooting and refining R code. The author designed the study, specified the simulation framework, conducted and verified all analyses, reviewed all AI-assisted revisions and code modifications, verified all reported numerical results against the underlying code output, and takes full responsibility for the integrity, accuracy, and interpretation of the work. No generative artificial intelligence tool was used to generate original research data, make autonomous analytic decisions, or was listed as an author.

## 3. Results

Monte Carlo standard errors for mean naive optimism did not exceed 0.0041 AUROC units in any condition and did not exceed 0.0062 units for subject-level optimism. Correlations across simulation conditions are reported descriptively rather than inferentially, since the conditions are fixed design points and not a random sample.

### 3.1 Leakage from fixed covariates in isolation

In Arm A, where no repeated-measures predictors were present and all optimism is therefore attributable to cross-fold subject overlap acting through replicated fixed covariates, mean naive optimism was +0.071 AUROC units under penalized logistic regression, ranging from +0.004 with two predictors at n = 200 and R^2^ = 0.30 to +0.228 with ten predictors at n = 50 and R^2^ = 0.05. Under gradient boosted trees the mean was +0.404 units, ranging from +0.295 to +0.477 across the same corner conditions. The flexible learner therefore exhibited approximately 5.7 times as much naive optimism from cross-fold subject overlap as the linear learner on the AUROC scale and approximately 7.1 times as much on the Brier scale (Table 2), the AUROC ratio being compressed by the ceiling of the scale. Full Arm A condition-level results appear in Supplementary Table S1.

**Table 2.** Naive and subject-level cross-validation optimism by simulation arm and learner, across 500 iterations per condition. Ranges are across conditions within the arm. LR denotes logistic regression with negligible ridge penalization. Ceiling denotes the percentage of conditions with mean naive AUROC at or above 0.999, in which AUROC optimism is limited by ceiling saturation and understates the leakage extracted. Brier-scale naive optimism is reported alongside so that the AUROC magnitudes affected by the ceiling are read against a measure that is not; it is defined as Brier_ext_ minus Brier_naive_, so that positive values again denote optimism. Values were computed from sim_results_v8.csv (the field name in the archived code remains brier_true, reflecting an earlier naming convention), by taking the condition-level mean across each condition’s 500 iterations and then the mean and range of those condition-level means within each arm and learner, mirroring the aggregation already used for the AUROC column. All 567,000 rows carried a clean warning_flags value; none were excluded.

| **Arm** | **Conditions** | **Learner** | **AUROC Δ<sub>naive</sub>, mean (range)** | **AUROC Δ<sub>subject</sub>, mean** | **Ceiling** | **Brier Δ<sub>naive</sub>, mean (range)** |
|---|---|---|---|---|---|---|
| A, fixed-only | 27 | LR | +0.071 (+0.004 to +0.228) | −0.030 | 0% | +0.037 (+0.005 to +0.116) |
| A, fixed-only | 27 | XGBoost | +0.404 (+0.295 to +0.477) | −0.019 | 85% | +0.264 (+0.152 to +0.362) |
| B, longitudinal-only | 108 | LR | +0.042 (+0.004 to +0.141) | −0.043 | 0% | +0.017 (+0.003 to +0.055) |
| B, longitudinal-only | 108 | XGBoost | +0.144 (+0.007 to +0.453) | −0.043 | 0% | +0.049 (+0.004 to +0.215) |
| C, mixed | 432 | LR | +0.107 (+0.011 to +0.299) | −0.029 | 0% | +0.046 (+0.007 to +0.160) |
| C, mixed | 432 | XGBoost | +0.436 (+0.302 to +0.493) | −0.020 | 92% | +0.273 (+0.147 to +0.368) |

Under penalized logistic regression, naive optimism increased monotonically with predictor count, rising at n = 50 from +0.038 with two fixed predictors to +0.109 with five and +0.198 with ten, and decreased with sample size and with signal strength (from +0.093 at R^2^ = 0.05 to +0.051 at R^2^ = 0.30, averaged over predictor count and sample size). Under gradient boosted trees the predictor-count relationship was flat (+0.423, +0.419, +0.432), but this reflects measurement rather than mechanism: naive AUROC was at or above 0.999 in 23 of the 27 conditions and never fell below 0.975, so optimism was limited by ceiling saturation. On the Brier scale, which is not compressed in that region, the predictor-count gradient is recovered and is monotone at every sample size, rising at n = 50 from +0.301 with two fixed predictors to +0.330 with five and +0.341 with ten (means across signal strength levels; Supplementary Table S4; full Brier-scale optimism for all three arms appears in Supplementary Table S10). On the same scale, optimism decreased only modestly with signal strength (+0.281 at R^2^ = 0.05 to +0.245 at R^2^ = 0.30).

Subject-level cross-validation removed the leakage from cross-fold subject overlap. Mean subject-level AUROC optimism was −0.030 units under penalized logistic regression and −0.019 under gradient boosted trees, negative in all 54 Arm A condition-by-learner values, and its magnitude declined with sample size. The diagnostic simulation attributes this pessimism almost entirely to the pooling of held-out predictions across fold models rather than to the smaller training sample (Section 3.7).

### 3.2 The intraclass correlation bridge

Arm B replicates and extends the companion paper’s characterization of the AR(1)/ICC-mediated regime (Hagan, 2026a). Mean naive optimism was +0.042 AUROC units under penalized logistic regression and +0.144 under gradient boosted trees, both smaller than the corresponding Arm A values, consistent with the longitudinal-only regime being an attenuated form of the same process. No Arm B condition approached the AUROC ceiling under either learner, the maximum observed naive AUROC being 0.993, so Arm B optimism magnitudes are free of ceiling saturation and directly comparable across conditions. Full Arm B condition-level results appear in Supplementary Table S2.

With the latent signal variance held fixed across levels by construction (Section 2.1), the intraclass correlation was the dominant dependence parameter under the flexible learner, naive optimism rising monotonically from +0.080 at 0.3, to +0.143 at 0.7, to +0.209 at 0.9. Under penalized logistic regression the same gradient was present but nearly flat on the AUROC scale (+0.039, +0.043, +0.044). The effect of the lag-1 autocorrelation was learner-dependent: negligible under penalized logistic regression at every level, but under gradient boosted trees raising ρ from 0.3 to 0.7 increased optimism by 45.6% at an intraclass correlation of 0.3, by 11.1% at 0.7, and by 4.8% at 0.9. Autocorrelation therefore contributes materially under a flexible learner when between-subject heterogeneity is low, and its contribution is progressively displaced as that heterogeneity rises. This extends the companion paper’s finding that the autocorrelation contribution diminishes as the intraclass correlation rises (Hagan, 2026a), showing that its marginal effect at low intraclass correlation is substantially larger under a flexible learner. These patterns were consistent in direction at each signal-strength level (script r2_robustness_check.R in the code repository).

The central test of the limiting-case account is the comparison of Arm B optimism at an intraclass correlation of 0.9 against Arm A optimism at matched predictor count and sample size (Figure 2; Supplementary Table S14). Under penalized logistic regression the two arms agreed to within 0.001 AUROC units, which is within Monte Carlo error, in five of the six comparisons and to within 0.003 units in the sixth, despite having been generated as entirely independent simulations with independently drawn outcomes and separately calibrated coefficient vectors. For a linear learner, a repeated-measures predictor with an intraclass correlation of 0.9 and a time-invariant baseline covariate were therefore nearly indistinguishable in their leakage behavior. On the Brier scale, which is not compressed in this region, penalized logistic regression optimism in Arm B was 44% to 71%, 71% to 88%, and 89% to 115% of the matched Arm A value at an intraclass correlation of 0.3, 0.7, and 0.9, respectively (Supplementary Table S10), a graded approach that the AUROC scale compresses.

**Figure 2.**
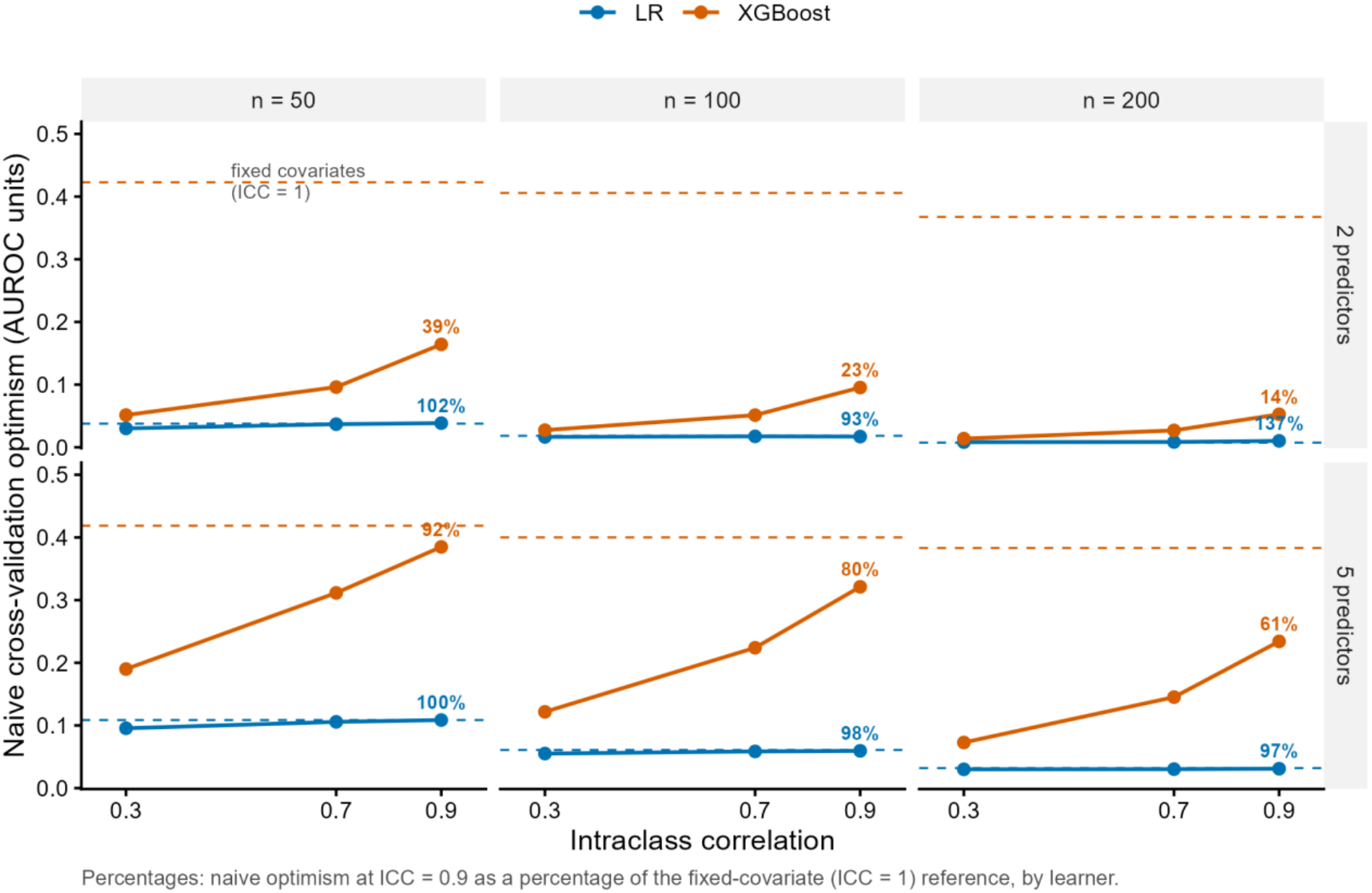
The intraclass correlation bridge. Mean naive cross-validation optimism (AUROC units) is shown as a function of intraclass correlation (0.3, 0.7, 0.9) for longitudinal-only predictors (Arm B), averaged over lag-1 autocorrelation and signal-strength levels. Panels are arranged in a two-by-three grid by predictor count (2 and 5) and sample size (50, 100, and 200). Lines correspond to penalized logistic regression (blue) and gradient boosted trees (orange). The orange dashed reference line in each panel is the corresponding Arm A (fixed-covariate, ICC = 1) reference value for XGBoost; percentages at ICC = 0.9 express XGBoost naive optimism as a proportion of that reference value. The blue dashed reference line is the corresponding Arm A reference value for penalized logistic regression, with percentages expressing LR naive optimism at ICC = 0.9 as a proportion of that reference value in the same way; these values are shown numerically in the figure and tabulated in Supplementary Table S14. LR, penalized logistic regression; XGB, gradient boosted trees.

Under gradient boosted trees the approach was monotone but distinctly incomplete, and the shortfall was structured. At five predictors and n = 50, optimism rose from +0.190 at an intraclass correlation of 0.3, to +0.311 at 0.7, to +0.385 at 0.9, against an Arm A value of +0.419, recovering approximately 92% of the limit, whereas at two predictors the same sequence was +0.051, +0.096, and +0.164 against +0.423, recovering only about 39%, and the shortfall widened at larger sample sizes. Because the Arm A reference is itself limited by the AUROC ceiling, these recovery fractions may overstate recovery; on the Brier scale, optimism at an intraclass correlation of 0.9 was 36% to 59% of the Arm A value at five predictors and 10% to 20% at two predictors across the three sample sizes (Supplementary Table S10). This asymmetry is explained in Section 4.2 and is quantified by the stability diagnostic in Section 3.4.

Subject-level cross-validation again removed the leakage from cross-fold subject overlap in every condition, with mean optimism of −0.043 units under both learners.

### 3.3 Mixed predictors and fixed-predictor composition

In Arm C, mean naive optimism was +0.107 AUROC units under penalized logistic regression and +0.436 under gradient boosted trees. Under the linear learner optimism increased strongly with joint predictor count, rising at n = 50 from +0.082 for two fixed and two longitudinal predictors to +0.258 for ten and five; under the flexible learner it was again flat and again limited by the ceiling, naive AUROC being at or above 0.999 in 396 of the 432 conditions. Optimism was slightly greater when the outcome signal was carried predominantly by the longitudinal rather than the fixed predictors (for example, +0.091 versus +0.077 under penalized logistic regression at R^2^ = 0.30), which is the opposite of what would be expected if a predictor’s contribution to leakage scaled with its predictive weight and is instead consistent with leakage arising from recognizability in covariate space. Full Arm C condition-level results appear in Supplementary Table S3.

The composition factorial manipulated recognizability directly while holding the predictor count fixed (Figure 3; Supplementary Tables S6 and S15). Every composition containing at least one continuous covariate produced complete subject uniqueness at every sample size (a near-certain consequence of drawing predictors from a continuous distribution and computing uniqueness on raw, unbinned values), with each subject occupying its own equivalence class. The all-binary composition produced 25.5, 30.7, and 32.0 distinct classes at n = 50, 100, and 200, approaching the maximum of 2^5^ = 32 that five binary predictors permit, with uniqueness of 0.212, 0.043, and 0.002 and a largest class containing 4.6, 7.3, and 12.0 subjects.

**Figure 3.**
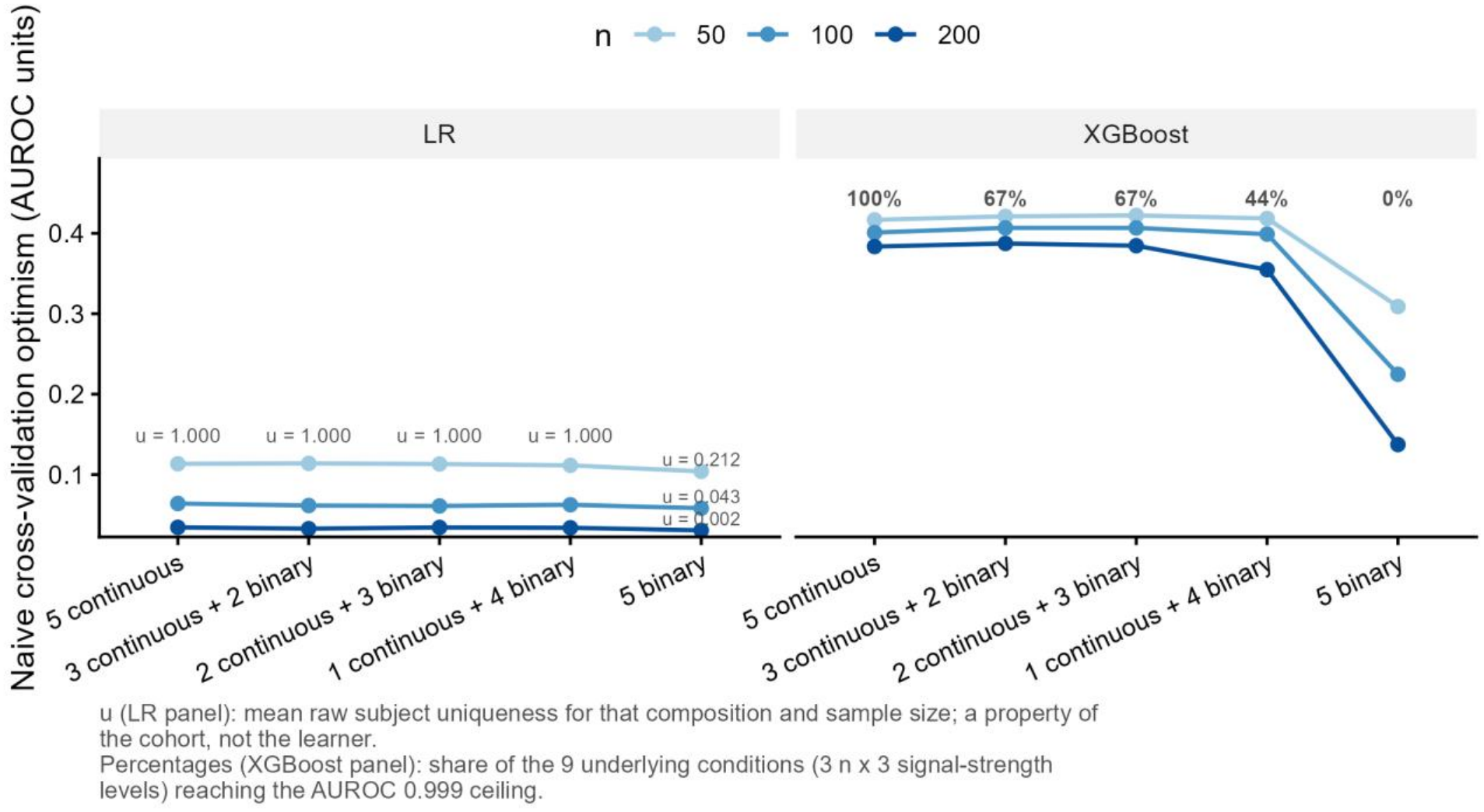
Leakage against fixed-predictor composition, by learner. Mean naive optimism (AUROC units) is shown as a function of predictor composition, ordered from all continuous (left) to all binary (right), for penalized logistic regression (left panel) and gradient boosted trees (right panel). Three lines within each panel correspond to sample sizes of 50, 100, and 200. The mean proportion of subjects occupying a singleton equivalence class (u) is annotated to the right of each line; u equals 1.000 for every composition containing at least one continuous predictor and declines to 0.212, 0.043, and 0.002 at sample sizes of 50, 100, and 200 for the all-binary composition. Percentages above the XGBoost lines indicate the proportion of conditions with mean naive AUROC at or above 0.999, the effective ceiling of the scale. Under penalized logistic regression, optimism is nearly invariant to composition. Under gradient boosted trees, optimism is flat across the four compositions containing a continuous predictor and falls sharply at the all-binary composition, where the AUROC ceiling is no longer reached. LR, penalized logistic regression; XGB, gradient boosted trees.

Under gradient boosted trees, leakage tracked that structure closely. Mean naive optimism was +0.400, +0.405, +0.405, and +0.391 AUROC units for the four compositions containing a continuous covariate, and +0.224 for the all-binary composition, a reduction of 44%, with mean naive AUROC falling from 0.9998 to 0.8421 and the proportion of conditions at or above 0.999 from 100% to zero. Within the all-binary composition, as the largest equivalence class grew from 4.6 to 12.0 subjects across the three sample sizes, optimism fell from +0.309 to +0.137, whereas the all-continuous composition fell only from +0.417 to +0.384 because uniqueness remained complete throughout. A single continuous fixed covariate therefore restored essentially all of the leakage (+0.391 with one continuous and four binary predictors, 98% of the all-continuous value), whereas a wholly categorical fixed-predictor set did not confer safety, optimism remaining +0.137 even where no subject was uniquely identified.

In the model-free fingerprint stability diagnostic, combining a fixed and a longitudinal fingerprint improved subject recognizability beyond the better of the two individual fingerprints only when the fixed covariates were wholly categorical. In the 144 mixed-fingerprint conditions in which the fixed set contained at least one continuous predictor, joint fingerprint stability was never greater than max(s_F_, s_L_), and it fell as low as 0.206 against a fixed-only stability of 1.000 when the fixed fingerprint rested on a single continuous predictor, because the joint key additionally required a match on the noisier longitudinal component. In the 36 conditions with five binary fixed predictors, by contrast, joint stability exceeded the better single fingerprint in every condition (by 0.019 to 0.605; Supplementary Table S8).

Under penalized logistic regression, composition was very nearly irrelevant. Mean naive optimism was +0.071, +0.069, +0.069, +0.069, and +0.064 across the five compositions, so that moving from complete subject uniqueness to essentially none reduced optimism by 9%. Across the 45 cells for each learner, the correlation between raw uniqueness and naive optimism was 0.095 under penalized logistic regression and 0.779 under gradient boosted trees, the latter to be read as a contrast rather than a graded association, since uniqueness is constant at 1.000 in four of five compositions.

Under penalized logistic regression, optimism declined by a factor of approximately 3.3 across the three sample sizes in every composition, including the all-binary composition in which no subject was recognizable at all (the interpretation is considered in Section 4.3 and Appendix A.7).

### 3.4 Diagnostics computable before fitting

Fingerprint stability behaved as a diagnostic of the identification pathway should. It equalled 1.000 exactly at an intraclass correlation of one, in all twelve fixed-covariate anchor conditions and for every composition containing a continuous covariate, and increased monotonically with the intraclass correlation across its full range, rising with two longitudinal predictors from 0.020 at zero to 0.207 at 0.7, 0.412 at 0.9, and 0.829 at 0.99. Its increase with the lag-1 autocorrelation decayed monotonically as between-subject heterogeneity rose (238% at an intraclass correlation of zero, 34% at 0.3, 8.1% at 0.7, 2.9% at 0.9, and exactly zero at one), mirroring the decay of the autocorrelation effect on optimism reported in Section 3.2. At an intraclass correlation of zero, where chance-level stability is the reciprocal of the sample size, the observed stability with five longitudinal predictors at n = 50 was 2.2 times chance at ρ = 0.3 and 8.4 times chance at ρ = 0.7, establishing that temporal dependence alone renders subjects recognizable across naive folds (Supplementary Table S5).

Across the 36 Arm B conditions matched to the stability grid, the statistic correlated with mean naive optimism at r = 0.942 under gradient boosted trees. It also accounts for the structured shortfall in the bridge: at an intraclass correlation of 0.9 fingerprint stability was 0.978, 0.961, and 0.934 with five longitudinal predictors across the three sample sizes but only 0.567, 0.419, and 0.295 with two, and across those six cells stability and the fraction of the fixed-only optimism recovered under gradient boosted trees correlated at r = 0.962. Under penalized logistic regression, recovery was between 93% and 137% in all six cells irrespective of stability.

Applied to joint fixed-and-longitudinal fingerprints, the diagnostic locates where the two regimes are redundant in identification capacity. Where the fixed covariates include a continuous variable, fixed-fingerprint stability attains its upper bound of one, and because a learner is free to disregard either predictor type, the longitudinal channel has no identification capacity to add; this is a property of the design matrix and the fold assignment, established without fitting a model. Where the fixed covariates are wholly categorical, the two channels combine rather than saturate: at n = 200 with two longitudinal predictors, fixed-only and longitudinal-only stability, averaged over the intraclass correlation and ρ levels, were 0.167 and 0.158, yet joint stability averaged 0.707. Whether this redundancy extends to optimism is considered in Section 4.4.

Uniqueness computed from binned continuous predictors understates the recognizability available to a learner that partitions a continuous scale, since such a learner is not restricted to the analyst’s bin boundaries: with two fixed predictors at n = 200, quartile-binned uniqueness was exactly zero while gradient boosted tree optimism ranged from +0.295 to +0.437.

### 3.5 Cross-validated generalized leverage

The controls behaved as required. G_i_ under subject-level partitioning was exactly zero in every check, and repeated naive cross-validation with the same seed reproduced the predictions exactly for both learners. The covariance-penalty identity held for both learners (Figure 4A; Supplementary Table S16). Pooled across conditions, the mean difference between same-predictor optimism and the covariance penalty was +0.0003 Brier units (MCSE 0.0004) for penalized logistic regression and −0.0001 (MCSE 0.0003) for gradient boosted trees, and the difference exceeded two MCSEs in 4 of the 56 condition-by-learner combinations (largest |z| 2.46), a frequency consistent with chance. Same-predictor optimism under subject-level partitioning was likewise indistinguishable from zero (pooled +0.0007, MCSE 0.0005, and +0.0003, MCSE 0.0007). The penalty ranged from 0.005 to 0.085 under penalized logistic regression and from 0.012 to 0.403 under gradient boosted trees, and mean G_i_ under gradient boosted trees was 1.9 to 19.8 times (median 4.7) that under penalized logistic regression in the same condition. G_i_ was nonnegative for every subject under penalized logistic regression and negative for at most 0.19% of subjects under gradient boosted trees.

**Figure 4.**
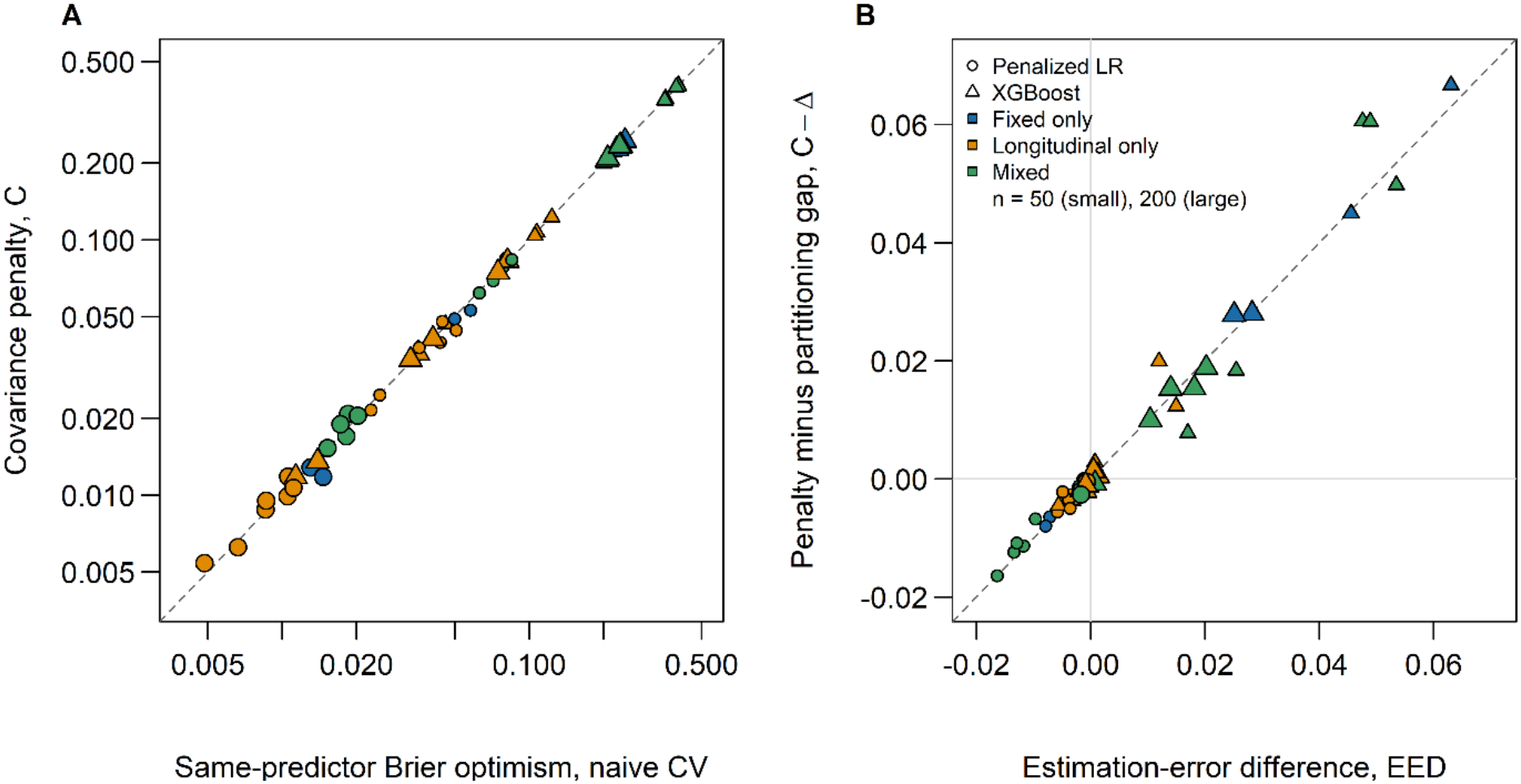
Validation of cross-validated generalized leverage, by condition and learner (100 replicates per condition). (A) Covariance penalty against same-predictor Brier optimism of naive cross-validation, on logarithmic axes. (B) Difference between the covariance penalty and the Brier partitioning gap against the estimation-error difference. The dashed lines are the lines of identity. Symbol shape denotes learner (circles, penalized logistic regression; triangles, gradient boosted trees), color denotes predictor set (blue, fixed-only; orange, longitudinal-only; green, mixed), and symbol size denotes sample size (small, n = 50; large, n = 200). Points to the right of zero in panel B are conditions in which the naive predictions were farther from the true probabilities than the subject-level predictions. LR, penalized logistic regression; XGBoost, gradient boosted trees.

The decomposition of Section 2.6 was verified numerically across all 56 combinations: the difference between the covariance penalty and the Brier partitioning gap tracked the estimation-error difference (correlation 0.9997; Figure 4B). The two learners differed in the sign of the estimation-error difference. Under penalized logistic regression it was negative in every condition (−0.016 to −0.001), so the observed gap overstated the optimism attributable to leakage, and the ratio of the penalty to the gap ranged from 0.83 to 0.98.

Under gradient boosted trees it ranged from −0.006 to +0.063 and was positive in 19 of 28 conditions; the ratio ranged from 0.87 to 1.20 and exceeded 1 only where the estimation-error difference was positive (18 conditions: every fixed-only condition, every longitudinal-only condition at ICC 0.9 and one at ICC 0.7, and 9 of 10 mixed conditions). The same cross-fold subject overlap therefore produced a penalty smaller than the observed gap in every condition for the linear learner and, in most conditions, larger than the gap for the adaptive learner, whose naive predictions moved toward the observed outcomes and away from the true probabilities. The pattern was unchanged in the sensitivity conditions with ρ = 0.3 (ratio 0.88 to 0.95 for penalized logistic regression and 0.97 to 1.18 for gradient boosted trees).

For penalized logistic regression, the first-order approximation of Appendix A.7 was within 7% of the simulated mean G_i_ in all 28 conditions (ratio 0.93 to 1.02, median 0.99; Figure 5A; Supplementary Table S12). The approximation was least accurate at R^2^ = 0.30 and n = 50. Consistent with the additive form of the approximation, mean G_i_ for the mixed set under penalized logistic regression was 0.88 to 0.92 times the sum of the fixed-only and longitudinal-only values in the same condition, close to the ratios of 0.89 and 0.91 implied by the approximation when the intercept is counted once, whereas under gradient boosted trees it was 0.91 to 0.99 times the fixed-only value alone. At an intraclass correlation of 0.9, mean G_i_ for the longitudinal-only set was 0.90 to 0.92 times the fixed-only value under penalized logistic regression (0.93 by the approximation) and 0.34 to 0.57 times under gradient boosted trees (Supplementary Table S13).

**Figure 5.**
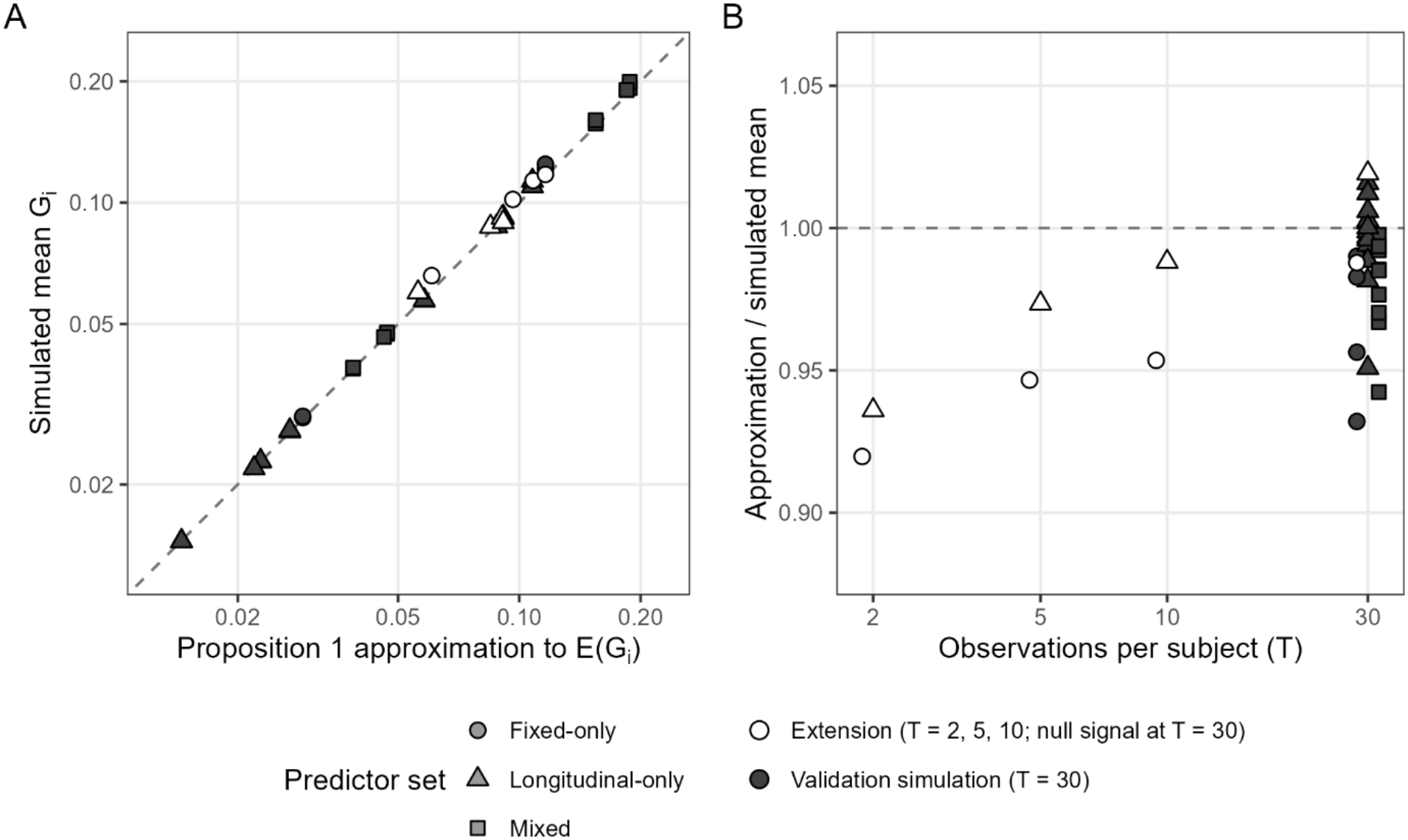
Accuracy of the first-order approximation to the expected cross-validated generalized leverage (Proposition 1) under penalized logistic regression. (A) Approximate E(G_i_) against the simulated mean G_i_ (logarithmic axes; dashed line, identity) for the 28 conditions of the validation simulation (T = 30; filled symbols) and the 8 conditions of its extension (T = 2, 5, and 10 at R² = 0.15, and T = 30 without signal; open symbols), by predictor set. (B) Ratio of the approximation to the simulated mean by the number of observations per subject; points are offset horizontally by predictor set. Values are means across 100 replicates per condition.

In the extension (Supplementary Table S18), the identity held in all 16 condition-by-learner combinations (largest |z| 1.92), and the intercept-only leverage computed from the realized fold assignments agreed with (T − 1)/(nT − 1) within Monte Carlo error at every T. For penalized logistic regression, the ratio of the Proposition 1 value to mean G_i_ was 0.92 to 0.94 at T = 2, 0.95 to 0.97 at T = 5, 0.95 to 0.99 at T = 10, and 0.99 to 1.02 at T = 30 without signal (Figure 5B), so that the approximation underestimated leverage when each subject contributed few rows even though the number of subjects was held fixed. Under gradient boosted trees, mean G_i_ was 2.5 to 7.9 times the Proposition 1 value. The ratio of the penalty to the Brier partitioning gap was 0.81 to 0.90 under penalized logistic regression and 0.89 to 1.19 under gradient boosted trees, and the remainder was at most 10% and 22% of external Brier optimism, respectively. Without signal, the external AUROC was 0.50 in every condition, whereas naive cross-validation produced AUROC of 0.67 (fixed-only) and 0.66 (longitudinal-only) under penalized logistic regression and 1.00 and 0.94 under gradient boosted trees, with external Brier optimism of 0.062, 0.046, 0.368, and 0.132, respectively; cross-fold subject overlap therefore produced apparent discrimination where none existed.

The Brier-scale penalty remained informative where the AUROC did not. Naive AUROC under gradient boosted trees was 0.99 or higher in 16 of 28 conditions, where AUROC optimism was bounded by the ceiling and varied mainly with the external AUROC (0.54 to 0.69), whereas the penalty in the same conditions varied twofold (0.199 to 0.403). Across conditions, the penalty was correlated with AUROC optimism (0.97 for penalized logistic regression and 0.90 for gradient boosted trees), and mean G_i_ was correlated with the row-level matching rate (0.50 and 0.86), consistent with the matching rate as a surrogate for, rather than a determinant of, leverage. The remainder between external and same-predictor optimism was at most 18% of external Brier optimism under penalized logistic regression and 21% under gradient boosted trees, and it was negative in 23 of 28 gradient boosted tree conditions and in 2 of 28 penalized logistic regression conditions (Supplementary Table S13).

### 3.6 Empirical illustration

In the cohort of 100 infants, the eight-predictor fixed covariate set uniquely identified 65.2% of subjects under quartile binning and 93.5% under decile binning, while birth weight and gestational age alone, at their raw continuous values, uniquely identified all 100.

For the primary outcome, penalized logistic regression under naive cross-validation produced AUROC of 0.792 for the fixed-only configuration against a leave-one-cluster-out estimate of 0.706 (95% CI 0.603 to 0.810), yielding naive optimism of +0.086 AUROC units; the longitudinal-only configuration yielded +0.076 and the mixed configuration +0.100 (Table 3; Supplementary Figure S1). Under gradient boosted trees, naive AUROC reached the maximum possible value of 1.000 for both the fixed-only and mixed configurations against leave-one-cluster-out estimates of 0.655 and 0.660, yielding optimism of +0.345 and +0.340, with the longitudinal-only configuration yielding +0.137. For the primary outcome, subject-level cross-validation produced estimates within 0.013 AUROC units of the corresponding leave-one-cluster-out estimates in every configuration under both learners, and the largest difference in the secondary and reduced-configuration analyses was 0.031 (Supplementary Table S9). Because both of these estimators pool predictions across models, they share a downward bias (Section 2.3); leave-pair-out estimates for the fixed-only configuration were 0.721 under penalized logistic regression and 0.661 under gradient boosted trees, 0.015 and 0.007 units above the leave-one-cluster-out values, giving naive optimism of +0.071 and +0.339. Results for the secondary outcome were consistent in direction but are regarded as descriptive, the 15 events yielding wide confidence intervals (Supplementary Table S9). In every learner-by-outcome combination, the optimism of the mixed configuration was smaller than the sum of the optimism of the fixed-only and longitudinal-only configurations (Table 3; Supplementary Table S9), although the gradient boosted tree values are constrained by the AUROC ceiling. Because no external cohort was available, empirical optimism is a discrepancy between validation strategies rather than a departure from known external performance, and the simulation provides the direct evidence of external optimism.

**Table 3.** Empirical illustration, primary outcome (any retinopathy of prematurity, 48 events among 100 subjects). LOCO denotes leave-one-cluster-out cross-validation, used as the reference estimator of out-of-sample performance. Naive and subject-level AUROC estimates are means across 50 replicated fold assignments. Optimism is the naive or subject-level estimate minus the LOCO estimate. The 95% confidence intervals shown for LOCO are DeLong intervals. Because LOCO pools predictions from different models, it is biased downward (Section 2.3); leave-pair-out AUROC for the fixed-only configuration, which avoids this bias, was 0.721 (LR) and 0.661 (XGBoost).

| **Learner** | **Configuration** | **AUROC<sub>naive</sub>** | **AUROC<sub>subject</sub>** | **AUROC<sub>LOCO</sub> (95% CI)** | **Δ<sub>naive</sub>** | **Δ<sub>subject</sub>** |
|---|---|---|---|---|---|---|
| LR | Fixed-only | 0.792 | 0.703 | 0.706 (0.603, 0.810) | +0.086 | −0.003 |
| LR | Longitudinal-only | 0.682 | 0.595 | 0.606 (0.494, 0.717) | +0.076 | −0.011 |
| LR | Mixed | 0.818 | 0.715 | 0.718 (0.616, 0.820) | +0.100 | −0.003 |
| XGBoost | Fixed-only | 1.000 | 0.650 | 0.655 (0.546, 0.764) | +0.345 | −0.004 |
| XGBoost | Longitudinal-only | 0.743 | 0.603 | 0.606 (0.493, 0.718) | +0.137 | −0.003 |
| XGBoost | Mixed | 1.000 | 0.647 | 0.660 (0.551, 0.769) | +0.340 | −0.013 |

In a reduced configuration limited to birth weight and gestational age together with two oxygenation measures, matched to a simulated condition, gradient boosted tree naive optimism for the fixed-only configuration was +0.537 AUROC units, exceeding the value obtained with the full eight-predictor set, and the corresponding leave-one-cluster-out AUROC was 0.456 (95% CI 0.340 to 0.571; leave-pair-out estimate, 0.462). Two continuous fixed predictors achieving complete raw-value uniqueness were therefore sufficient to produce a naive AUROC of 0.992 from a model with no demonstrated discrimination above chance, and the additional six predictors improved estimated out-of-sample discrimination rather than the magnitude of naive inflation. The simulation reproduces this pattern directly: with two continuous fixed predictors, gradient boosted tree naive AUROC was at or above 0.975 in every Arm A condition (Section 3.1).

An outcome-level reversal was observed: gradient boosted tree naive optimism fell from the primary to the secondary outcome in the fixed-only and mixed configurations of both predictor sets (full set, +0.345 to +0.256; reduced set, +0.537 to +0.350; Supplementary Table S9), whereas penalized logistic regression optimism rose in every configuration, as did gradient boosted tree optimism in the longitudinal-only configuration, where the ceiling was not reached. Cross-validated generalized leverage, which unlike the penalty does not require the true probabilities, was computed in the reduced configuration (Supplementary Text S1). It was zero under subject-level partitioning and nonnegative for every subject under naive partitioning, with means of 0.017 to 0.037 under penalized logistic regression; under gradient boosted trees the mean was 0.024 for the longitudinal-only sets but 0.48 for the fixed-only set and 0.56 for the mixed sets, so that changing an infant’s outcome moved that infant’s own naive held-out prediction by about half the probability scale once birth weight and gestational age were included.

### 3.7 Sensitivity of the results to analytic choices

Two analyses establish that the reported magnitudes do not depend on incidental specification choices, and two further analyses record measurement issues encountered in the course of the work.

The penalty rule of Section 2.3 imposes negligible shrinkage, so a sensitivity analysis evaluated six penalty levels across twelve conditions. Although the mean L_2_ norm of the fitted slope coefficients fell by a factor of between 1.9 and 3.6 from the smallest to the largest penalty, naive optimism was nearly unchanged, falling from +0.078 to +0.075 AUROC units in the fixed-only conditions and from +0.045 to +0.044 in the longitudinal-only conditions, because ridge penalization applied to a small number of predictors is very nearly a rescaling of the linear predictor, to which the AUROC is invariant. On the Brier scale the same manipulation reduced optimism by 48.0% and 34.7%, though part of that reduction is mechanical since heavy shrinkage draws both terms toward the value obtained by predicting the base rate. Subject-level optimism became more negative as the penalty rose, from −0.036 to −0.049 units (Supplementary Table S7).

The Brier scale was validated against Arm B, the only arm in which gradient boosted tree naive AUROC is free of ceiling saturation throughout, and reproduced every gradient identified on the AUROC scale, including the autocorrelation effect. It recovers what ceiling saturation suppresses, as reported in Section 3.1. It also reveals that AUROC under-resolves leakage gradients even where no ceiling operates: in Arm B under penalized logistic regression, raising the intraclass correlation from 0.3 to 0.9 increased optimism by 12% on the AUROC scale and by 84% on the Brier scale. Both scales are reported for every arm in Table 2, so that the reported AUROC magnitudes in the arms affected by the ceiling are read alongside a measure that is not, rather than in isolation.

A separate implementation issue also warrants attention. Widely used software selects the orientation of the ROC curve from the data by default, reflecting estimates below 0.5 upward. In the course of this work that default was found to bias subject-level estimates upward by as much as +0.09 AUROC units at n = 50, sufficient to reverse the sign of subject-level optimism and to make a leakage-free estimate appear optimistic. All values reported here were computed with the orientation fixed in advance.

A second measurement issue concerns the pooling of held-out predictions (Section 2.3). In the diagnostic simulation, the subject-level fold models, each fitted to approximately 90% of the subjects, lost at most 0.005 AUROC units on the external cohort relative to the full-sample model, whereas pooling their held-out predictions lowered the cross-validated AUROC by 0.004 to 0.082 units under penalized logistic regression and by 0.002 to 0.031 units under gradient boosted trees, the effect being largest at n = 50 and with weak signal (Supplementary Table S17). Under the null (true AUROC 0.5), the pooled subject-level AUROC averaged 0.417 for penalized logistic regression with two predictors at n = 50, and the pooled leave-one-cluster-out AUROC was lower still, by up to 0.106 units relative to the external value. The mean within-fold AUROC and the leave-pair-out estimate were within 0.012 units of the external AUROC in every condition, and subject-level optimism on the Brier scale ranged from −0.010 to +0.001, so the covariance-penalty results, which concern the Brier score, are unaffected. In the empirical illustration, leave-pair-out exceeded leave-one-cluster-out by 0.006 to 0.028 AUROC units, the largest difference arising for penalized logistic regression with birth weight and gestational age (0.637 against 0.609).

## 4. Discussion

### 4.1 Principal findings

Three principal findings emerged. In data structured as repeated observations clustered within subject, fixed baseline covariates alone produce substantial optimism under naive cross-validation. That optimism is the limiting case of within-subject dependence acting through a single structural source, cross-fold subject overlap, rather than a separate phenomenon, the two regimes converging closely under a linear learner as the intraclass correlation approaches one and approaching one another monotonically but incompletely under a flexible learner. That overlap is exploited through two learner-dependent pathways: recognition of individual subjects, which governs a learner able to memorize them, and cross-leverage, which governs a linear learner and is largely indifferent to whether any subject is recognizable. Subject-level partitioning removes the problem in every configuration examined and follows as the practical recommendation rather than as a fourth finding.

The covariance-penalty analysis places these findings on a formal footing. Cross-validated generalized leverage was exactly zero under subject-level partitioning, and the identity linking it to same-predictor Brier optimism held for both learners. The observed gap between naive and subject-level Brier scores consistently overstated the optimism attributable to leakage under penalized logistic regression but could overstate or understate it under gradient boosted trees. For the linear learner, Proposition 1 approximated the expected leverage within 8% in every condition examined (Figure 5), with a fixed predictor as the limiting case, and for the flexible learner the leverage of fixed and longitudinal predictors combined was no greater than that of continuous fixed predictors alone.

### 4.2 The limiting-case interpretation

The inclusion of an intraclass correlation of 0.9 was intended as a direct test of whether fixed-covariate and repeated-measures leakage arise from one structural source, cross-fold subject overlap, rather than from categorically distinct phenomena. The result is learner-dependent, and the split is itself informative (Figure 2).

Under penalized logistic regression the convergence is nearly complete, the two arms agreeing to within Monte Carlo error in five of six matched comparisons despite having been generated as independent simulations; the sixth, at two predictors and n = 200, recovers 137% of the reference value because both quantities are small for this learner (Table 2). The approach is graded on the Brier scale and nearly flat on the AUROC scale only because a rank-based measure under-resolves the gradient (Section 3.7). For this learner the limit also follows from Proposition 1, in which a longitudinal predictor contributes ICC + (1 − ICC)ρ̄_T_ to the expected leverage and a fixed predictor contributes 1, its value at ICC = 1, consistent with the single-predictor covariance decomposition of the companion paper (Hagan, 2026a, Appendix C). At ICC = 0.9, ρ = 0.7, and T = 30, five longitudinal predictors are expected to produce 93% of the leverage of five fixed predictors, and the simulated ratio was 0.90 to 0.92 (Section 3.5).

Under gradient boosted trees the approach was monotone but incomplete, and the shortfall was structured: at n = 50, recovering 92% of the reference value at five predictors and only 39% at two (59% and 20% on the Brier scale, which the ceiling compresses less). A fixed covariate is identical across all of a subject’s rows, so a single split threshold isolates that subject’s rows in both folds with certainty, whereas a longitudinal predictor at an intraclass correlation of 0.9 retains 10% within-subject variance so any threshold isolating a subject’s training rows misclassifies some held-out rows. The gap between 0.9 and 1.0 is small in variance terms but decisive for a pathway that depends on exact matching, most severely when few predictors are available (Section 3.4). The leverage shows the same structure: at an intraclass correlation of 0.9, mean G_i_ for the longitudinal-only set was 34% to 57% of the fixed-only value under gradient boosted trees, against 90% to 92% under penalized logistic regression (Section 3.5).

The limiting-case interpretation therefore requires a learner qualifier: the approach is smooth for a learner that aggregates linear evidence across rows and, for one that memorizes by partitioning, shallow through most of the intraclass correlation range and steep only as the intraclass correlation approaches one. Results obtained with highly stable repeated-measures predictors should accordingly not be assumed to transfer quantitatively to the fixed-covariate case when a flexible learner is used.

### 4.3 Learner flexibility, recognizability, and the limits of diagnosis

The disparity in optimism between learners was greater in the fixed-only arm than in the longitudinal-only arm (AUROC ratios of approximately 5.7 and 3.4, and Brier-scale ratios of approximately 7.1 and 2.9; Table 2). Under gradient boosted trees, two continuous baseline covariates sufficed to drive apparent discrimination to the upper bound of the scale, and an investigator observing such a value in practice could not distinguish genuine predictive performance from an artifact of subject recognition on the basis of the cross-validated estimate alone.

The composition factorial, in which recognizability was manipulated while the predictor count was held fixed, shows that the operative quantity differs by learner. For a flexible learner able to memorize individuals, subject recognizability governs leakage: removing it reduced leakage by 44% and eliminated the ceiling, while restoring it through a single continuous covariate recovered 98% of the leakage. For a linear learner the same manipulation reduced optimism by only 9%, because a model with six free parameters cannot memorize two hundred subjects. Its leakage is instead the cross-validated generalized leverage of Section 2.6, whose expectation for this learner (Proposition 1) declines approximately in inverse proportion to the number of subjects, increases with the number of predictors and their within-subject correlation, and does not depend on whether any subject can be identified, consistent with the monotone increase in linear-learner optimism across predictor counts (Section 3.1) and the approximately 3.3-fold decline across sample sizes in every composition (Section 3.3). The two pathways are not mutually exclusive mechanisms but two ways in which the same cross-fold subject overlap is exploited, and both are measured by G_i_.

This delimits the diagnostics correspondingly. Uniqueness and fingerprint stability are diagnostics for flexible learners, uniqueness distinguishing a wholly categorical predictor set from any set containing a continuous covariate, and stability correlating with naive optimism at r = 0.942 across the matched longitudinal conditions and accounting for both the intraclass correlation gradient and the autocorrelation effect. Where a flexible learner is intended, a high value on either is sufficient grounds to require subject-level partitioning. Where a regression model is intended, neither is informative and no reassurance should be taken from a low value, since leakage persisted at every composition examined, including the one in which no subject was recognizable at all.

A measurement constraint qualifies every gradient boosted tree magnitude in Arms A and C: with naive AUROC at or above 0.999 in most of those conditions, the reported optimism measures the distance between true performance and the bound, and the flat relationships with predictor count and intraclass correlation in those arms reflect the ceiling rather than the mechanism. Arm B and the Brier scale provide the comparisons on which the claims depend (Section 3.7, Table 2), and the outcome-level reversal in the empirical illustration (Section 3.6) is likewise attributable to ceiling saturation.

The decomposition of the penalty clarifies what the observed difference between naive and subject-level estimates represents (Section 3.5). Under penalized logistic regression, naive training folds include rows of every subject, so naive predictions were closer to the true probabilities than subject-level predictions in every condition and the observed gap overstated the optimism attributable to leakage (the penalty was 83% to 98% of the gap).

Under gradient boosted trees, naive predictions were usually drawn toward the observed outcomes and away from the true probabilities, so the gap understated the penalty in most conditions (up to 120% of the gap) and overstated it in the remainder (down to 87%). The observed difference, the only one of these quantities an investigator can compute, is therefore a useful but not interchangeable proxy for the penalty, and because the two procedures also differ in their training samples, these statements describe the procedures as run rather than isolating an effect of leakage. The penalty also remained measurable where AUROC optimism was bounded (Section 3.5).

The data-adaptive ROC orientation described in Section 3.7 compounds rather than offsets the leakage examined here: in the empirical illustration, the leave-one-cluster-out AUROC of gradient boosted trees with birth weight and gestational age alone was 0.456, below the chance value of 0.5. Confirming that the orientation is fixed in advance is a necessary precondition for interpreting any of the estimates discussed above.

### 4.4 Redundancy between the two regimes

Because the outcome is binary and constant within subject, identification through fixed-covariate fingerprints and identification through repeated-measures similarity are two routes to the same set of recoverable subjects, so their combined contribution was expected to saturate rather than add for a learner that exploits recognition. The leverage measurements support this for continuous fixed predictors: under gradient boosted trees, mean G_i_ for the mixed set was 91% to 99% of the fixed-only value, whereas under penalized logistic regression it was close to the sum of its components, as the additive form of Proposition 1 implies (Section 3.5). Redundancy is therefore a property of the recognition pathway and not of the leverage pathway, and the stability diagnostic (Section 3.4) indicates that it should be only partial where the fixed covariates are wholly categorical, a case the validation simulation did not examine. On the AUROC scale, the sub-additive optimism of the mixed configuration in the empirical illustration (Section 3.6) is consistent with this account, although for the linear learner it reflects the nonlinearity and bound of the AUROC rather than redundancy.

### 4.5 Subject-level cross-validation as the practical recommendation

Subject-level cross-validation eliminated leakage from cross-fold subject overlap across all configurations, both learners, and both performance scales. Subject-level AUROC optimism was negative in all 1,134 condition-by-learner combinations, a pessimism attributable almost entirely to the pooling of held-out predictions across fold models (Section 3.7), and subject-level Brier optimism was negative or within Monte Carlo error of zero in every condition (Supplementary Table S10). In the empirical illustration, subject-level estimates fell within 0.013 AUROC units of the leave-one-cluster-out estimates for the primary outcome, an agreement that partly reflects their shared pooling bias. Zero leverage and zero expected same-predictor optimism do not by themselves guarantee unbiased estimation of performance in new patients: subject-level partitioning does not address outcome-dependent preprocessing performed before partitioning, temporal leakage, or differences between development and target populations, whereas feature selection and hyperparameter tuning conducted entirely within training folds remain compatible with it.

Practitioners should adopt subject-level cross-validation as the default in this setting, whether the model includes primarily fixed or primarily longitudinal predictors, because the same partitioning controls leakage across the continuum without requiring the investigator to determine which regime dominates. Regularization is not a remedy under a linear learner (Section 3.7), and no a priori diagnostic establishes that risk is low for such a learner (Section 4.3). The near-equivalence of subject-level 10-fold and leave-one-cluster-out cross-validation replicates the companion paper’s finding, so leave-one-cluster-out, which becomes prohibitive as sample size grows, is not required; where it remains desirable, the clustered network information criterion of Qiu, Lake, and Henry (2024) approximates it without refitting the model once per cluster. Where AUROC is reported from subject-level cross-validation with a small sample or weak signal, averaging the AUROC within folds or using leave-pair-out cross-validation avoids the downward bias of pooled estimates.

When a model uses only fixed baseline covariates and the outcome is defined at the subject level, a simpler remedy is available: collapse the analytic dataset to one row per subject before fitting, which removes the row replication that creates the leakage rather than merely partitioning around it. Collapsing also avoids a second problem, in that a fixed-only model fitted to every row implicitly up-weights subjects who contributed more observations, since each row enters the likelihood separately, whereas one row per subject gives each subject equal weight. This option is not available once repeated-measures predictors are retained, since collapsing would discard the longitudinal information those predictors carry; subject-level partitioning remains necessary whenever any repeated-measures predictor is present in the model.

### 4.6 Relation to prior work

The phenomenon that models trained under record-wise partitioning can recognize subjects rather than learn diagnostic signal is not new. Saeb et al. (2017) demonstrated that record-wise cross-validation substantially overestimates accuracy relative to subject-wise cross-validation in wearable and mobile-sensor prediction, and the accompanying commentary of Little et al. (2017) argued that subject-wise partitioning does not by itself resolve the broader distribution-mismatch problem. Chaibub Neto et al. (2019), the nearest antecedent to the present study, named the phenomenon identity confounding and separated disease recognition from subject identification. Rosenblatt et al. (2024) evaluated repeated-subject leakage across connectome-based pipelines, and Kapoor and Narayanan (2023) provided the broader taxonomy.

That record-wise partitioning inflates estimated performance when subjects contribute multiple records is therefore established, and the contribution of the present study is not the existence of the problem but its explanation and quantification. It characterizes fixed covariates as the limiting case of within-subject dependence, separates the recognition and cross-leverage pathways, and, through cross-validated generalized leverage, gives an exact account of the resulting Brier optimism for any deterministic learner together with a closed-form approximation for a linear learner. Hornung et al. (2026), discussed below, previously reported, in clustered data outside a clinical prediction context, the role of cluster-constant covariates as a leakage source in their own right and the asymmetry between linear and flexible learners, but did not derive a unifying account for either.

A separate formal literature addresses cross-validation bias under correlated data by covariance-based correction rather than by partitioning. Rabinowicz and Rosset (2022) showed that standard k-fold cross-validation is unbiased when the dependence between training and held-out data matches that between the training data and the intended prediction points, and, for predictors linear in the outcomes, derived a corrected estimator whose correction for uncorrelated prediction points is the covariance penalty (2/n) tr[H_cv_ cov(y, y)]; Yuval and Rosset (2025) extended that framework to classification losses and general learners, estimating the correction by parametric bootstrap from a fitted model. Roberts et al. (2017) and a recent overview of generalization-error estimation in nonstandard settings (Hornung et al., 2026) recommended blocked or grouped partitioning for structured dependence, the latter explicitly setting aside clusters defined by repeated measurements on the same unit over time, the structure examined here. Reporting guidance does not yet address this structure: TRIPOD-Cluster (Debray et al., 2023) states that it is not intended for studies in which the clustering is determined by repeated measurements of the same individuals, and TRIPOD+AI (Collins et al., 2024) gives no guidance on the unit of partitioning for internal validation under that structure. Finally, fold-aware pipelines (Hurtado and Pancaldi, 2026) address leakage from feature construction performed before partitioning, which is eliminated by relocating computation inside the fold, and leakage-auditing software such as bioLeak (Korkmaz, 2026) provides subject-grouped partitioning and diagnostics for repeated measurements; neither quantifies how much optimism subject overlap produces or relates it to within-subject dependence, which is the contribution of the present formulation.

The covariance penalty of Section 2.6 is closely related to that correction. When every row of a subject carries the same binary outcome, the outcome covariance between two rows of subject i is p_i_(1 − p_i_), and for a predictor linear in the outcomes the correction of Rabinowicz and Rosset (2022), averaged over the nT rows, reduces exactly to C; penalized logistic regression satisfies the linearity only approximately (Appendix A.7). Their criterion likewise implies that naive cross-validation is appropriate only when the intended predictions concern new observations of subjects already in the data, whereas prediction for new patients requires that no subject contribute to both training and held-out data.

Three features of the present setting extend that framework. First, Yuval and Rosset (2025) expressed the bias for general learners as a covariance between cross-validated predictions and outcomes and estimated it by parametric bootstrap from a fitted model; when a single binary outcome is shared by all rows of a subject, the cross-validated prediction is exactly linear in that outcome for any deterministic learner, so that the covariance, and therefore the penalty, can be computed exactly by a single outcome flip per subject, without simulating outcomes from a fitted random-effects model. Second, the decomposition of the penalty into the observed partitioning gap and the estimation-error difference relates the correction to the quantity an investigator observes, and shows that the observed gap is not interchangeable with the penalty, exceeding it for a linear learner and, in most conditions, falling short of it for an adaptive learner. Third, the approximation of Appendix A.7 expresses the expected leverage of a linear learner through the intraclass correlation and autocorrelation of the predictors, with fixed predictors as the limiting case. Neither study related the correction to the covariance-penalty identity of Efron (2004), on which the present formulation rests and which holds for any learner without a model for the dependence among outcomes.

The clustered-data simulations of Hornung et al. (2026) showed that when a predictor is constant within cluster, standard cross-validation underestimates generalization error most severely for random forests, linear models being affected only when the number of clusters was small, a pattern the authors attribute to the local adaptivity of tree-based learners. The present study places that asymmetry within a common structural account, of which cluster-constant covariates are the limiting case, and interprets the linear learner’s comparative resistance as a cross-leverage effect quantified by G_i_ rather than as an unexplained empirical regularity.

An applied illustration of the same asymmetry, though not a controlled leakage experiment, comes from a neonatal mortality prediction competition in which five teams modeled a dataset combining fixed baseline covariates with daily repeated physiological measurements (Sullivan et al., 2024): the one team that used leave-one-cluster-out cross-validation with logistic regression had the smallest train-to-test gap in discrimination (0.855 to 0.818) and the best test discrimination, although the teams also differed in model class, feature engineering, and class balancing, so the comparison is offered only as qualitative corroboration.

### 4.7 Scope and generalizability

Cross-fold subject overlap is a property of the partitioning scheme relative to the data structure, not of the binary outcome or of the performance measures used here, and the two pathways through which it is exploited are likewise general. The qualitative conclusion is therefore expected to extend to other outcome types, although only binary outcomes were evaluated, and the redundancy and recognition-versus-leverage results may differ quantitatively for continuous or time-to-event outcomes. Calibration in this setting, where the target estimand is itself nontrivial to define, and the sample-size requirements for external validation are left to future work.

### 4.8 Limitations

Both learners were fitted without any adjustment for within-subject dependence, such as a random intercept or generalized estimating equations, because the objective was to isolate the effect of the partitioning strategy rather than to identify a correctly specified predictive model; mixed-effects learners under this data-generating process are reserved for subsequent work. Binary predictors were evaluated at a prevalence of 0.5, which maximizes the number of distinct equivalence classes, so the reduction in naive optimism observed under the flexible learner is a lower bound on the protection afforded by skewed binary predictors; categorical predictors with more than two levels were not evaluated. Gradient boosted tree magnitudes in the fixed-only and mixed arms are limited by ceiling saturation, a constraint the Brier-scale analysis mitigates without removing, and that learner used a fixed number of boosting rounds rather than early stopping, without a sensitivity analysis. The number of time points per subject was fixed at 30 in the factorial simulation and varied only in the validation extension, whereas the motivating dataset had a median of 57; the interaction of row multiplicity with learner subsampling was not evaluated.

Within each condition, all longitudinal predictors shared one intraclass correlation and one autocorrelation and the outcome depended on the subject mean alone; heterogeneous dependence across predictors, other temporal structures, and outcome dependence on within-subject trajectory features were not evaluated. Predictors were generated without missing values or measurement error. Outcome prevalence was held at a target of 48.0%, so the present simulation did not evaluate whether leakage magnitude depends on prevalence. In the companion paper, in which longitudinal predictors alone were analyzed under ridge logistic regression, the partitioning component of optimism increased as prevalence decreased from 35% to 10% (from +0.193 to +0.301 AUROC units; corrected values, manuscript under review), although prevalence could not be separated from event count in that design (Hagan, 2026a). Whether this pattern extends to fixed covariates or to learners able to memorize individuals remains to be determined. The empirical illustration is a single-center retrospective cohort of 100 subjects, sex was unavailable, and the secondary outcome yielded only 15 events, so those results are descriptive. Because the outcome was the most severe retinopathy stage recorded during the hospitalization, with screening following American Academy of Pediatrics guidelines, some diagnoses may have preceded day 60, in which case the illustration represents classification of concurrent disease rather than prediction of a future event; this does not affect its purpose of demonstrating leakage. Subject-level partitioning is not without cost: whole subjects are withheld from training in each fold, and leave-one-cluster-out estimation requires one fit per subject and can be unstable at very low events per variable (Hagan, 2026a). The fingerprint-stability diagnostic summarizes each longitudinal predictor by its subject mean, the only identity-bearing quantity in the data-generating process, and may understate recognizability in real data, where within-subject variance, trajectory shape, or timing can also identify subjects. Continuous predictors in the simulation were drawn from a standard normal distribution, so raw-value uniqueness was effectively guaranteed; continuous clinical predictors recorded at finite precision (for example, birth weight in grams) can produce ties and reduce uniqueness, although two such predictors at their recorded precision were sufficient to identify all 100 subjects in the cohort. Subject-level bootstrap optimism correction, adapted by Signorelli et al. (2021) for longitudinal high-dimensional predictors, was not evaluated; a fair comparison with cross-validation requires its own design choices and is planned as a separate study.

In the empirical illustration, subjects contributed 44 to 60 daily observations (median 57), so the implicit weighting described in Section 4.5 was present there; the simulation, in which every subject contributed exactly T rows, did not examine it.

The covariance-penalty analysis has limitations of its own. The identity concerns same-predictor error on the Brier scale and has no counterpart for the AUROC, and the remainder separating it from the external benchmark, although at most 22% of external Brier optimism in the validation simulation and its extension, has no fixed sign. The penalty requires the true outcome probabilities, which are available only in simulation; in data they must be estimated, the resulting penalty is approximate, and in the empirical illustration its value depended on the model used to estimate the probabilities (Supplementary Text S1). Computing G_i_ by outcome flipping requires one additional cross-validation per subject, which was feasible at the sample sizes examined here but grows with the number of subjects, and it requires that the learner be deterministic given its seed and that no step of the analysis other than model fitting use the outcomes. The validation simulation varied the number of time points only at n = 50 and used continuous fixed predictors throughout, so the leverage of wholly categorical fixed predictors, which bears on the boundary of the redundancy account in Section 4.4, was not examined.

### 4.9 Conclusions

The data structure examined here, in which repeated observations are clustered within subject and the binary outcome is fixed at the subject level, is not yet addressed by reporting guidance (Section 4.6), and the leakage characterized here, together with the subject-level partitioning that removes it, is directly relevant to that guidance.

The findings summarized in Section 4.1, together with the uniform effectiveness of subject-level cross-validation across all 1,134 condition-by-learner combinations on both performance scales, yield an actionable recommendation for investigators developing prediction models from datasets stored with one row per observation: partition by subject, and do not rely on discrimination alone to detect the consequences of failing to do so.

Where one additional cross-validation per subject is affordable, cross-validated generalized leverage provides a direct check on the partitioning: it is zero under subject-level partitioning, and under naive partitioning the corresponding covariance penalty, computed with estimated probabilities, approximates the optimism that subject overlap has introduced on the Brier scale.

## Acknowledgments

The author thanks Dr. Bharath Srivatsa for permission to use the retinopathy of prematurity dataset.

## Author contributions

Joseph L. Hagan: conceptualization, methodology, software, formal analysis, investigation, visualization, writing (original draft), and writing (review and editing).

## Ethics statement

The motivating clinical dataset was derived from a previously published retrospective study of oxygenation factors and retinopathy of prematurity among extremely low birth weight infants at Northside Hospital, Atlanta, Georgia (Srivatsa et al., 2022). The original study was approved by the Northside Hospital Institutional Review Board, which granted a waiver of informed consent. The author was a co-investigator and biostatistician on the original publication and received written permission from the original study investigator to use the de-identified dataset for this secondary methodological analysis. The present analysis used only de-identified data, involved no patient contact, no new data collection, and no attempt to re-identify participants. This secondary analysis of de-identified data did not require separate institutional review board review under Baylor College of Medicine policy.

## Data availability

The retinopathy of prematurity dataset used in this study cannot be made publicly available due to institutional review board policies protecting patient privacy and confidentiality. Simulation code is available at https://github.com/JosephHaganScD/mixed-predictors-cv (release v2.1.0, archived at Zenodo, DOI: **10.5281/zenodo.25652419)** and the cawCV package at https://github.com/JosephHaganScD/cawCV. The simulation results (iteration-level results of the main factorial in sim_results_v8.csv and the outputs of the validation and diagnostic simulations; Hagan, 2026c) are deposited in Zenodo (DOI: **10.5281/zenodo.25649798).**

## Appendix A. Cross-validated generalized leverage and the optimism of naive cross-validation

### A.1 Setting and assumptions

Subjects i = 1, …, n each contribute T rows of predictors and a single binary outcome y_i_. Conditional on the predictors and on the quantities that generate the outcome (in the simulation, the subject-level predictor values entering the true model), the outcomes are independent across subjects, with P(y_i_ = 1) = p_i_. All expectations below are conditional on this information and on the fold assignment, except in A.7, which additionally averages over predictor generation and random fold assignment. A cross-validation procedure is defined by a fold assignment, a learner with fixed hyperparameters, and fixed random seeds. It is assumed that no step of the procedure other than model fitting within a training fold uses the outcomes: the fold assignment is not stratified on the outcome, and there is no outcome-based tuning, early stopping, feature selection, or supervised preprocessing. In this study the fold functions did not depend on the outcome (verified by regenerating folds after flipping every outcome), hyperparameters were functions of n only, and the number of boosting rounds was fixed. Under these conditions the vector of subject-level cross-validated predictions, ŷ = (ŷ_1_, …, ŷ_n_), is a deterministic function of the outcome vector y.

### A.2 Linearity in the own outcome

Write y_(i)_ for the outcomes of all subjects other than i, and a_i_ = ŷ_i_(y_(i)_, 0), b_i_ = ŷ_i_(y_(i)_, 1). Because y_i_ takes only the values 0 and 1,

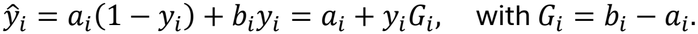

G_i_ depends on y_(i)_ and on the predictors but not on y_i_, and it lies in [−1, 1] for probability predictions. No differentiability, monotonicity, or linearity of the learner is required; the representation holds for any deterministic procedure, including tree ensembles, provided both counterfactual fits are defined.

### A.3 The covariance-penalty identity

For each subject, with *y_i_*^0^ an independent copy of y_i_,

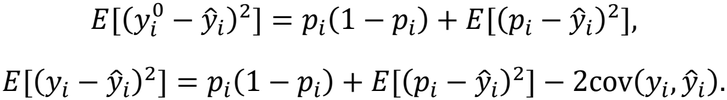

Averaging the difference over subjects gives E(O) = (2/n) ∑_i_ cov(y_i_, ŷ_i_), the optimism theorem of Efron (2004, equations 3.13 and 3.14) for squared-error loss. Conditional on y_(i)_, ŷ_i_ = a_i_ + y_i_ G_i_ with a_i_ and G_i_ fixed, and y_i_ is independent of y_(i)_, so cov(y_i_, ŷ_i_ | y_(i)_) = G_i_ var(y_i_) = p_i_(1 − p_i_) G_i_ (Efron, 2004, equation 3.21). Because E(y_i_ | y_(i)_) = p_i_ does not depend on y_(i)_, the law of total covariance gives cov(y_i_, ŷ_i_) = E[p_i_(1 − p_i_) G_i_], and therefore

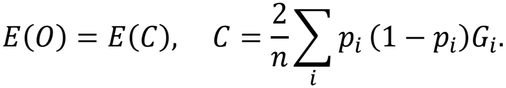

The equality holds between expectations, not for each data set. When p_i_ is replaced by an estimate, C becomes Efron’s plug-in estimate (equation 3.22, the “Steinian”).

### A.4 Subject-level partitioning

Under subject-level partitioning every row of subject i lies in the same held-out fold, and the model that predicts those rows is fitted to data that exclude all rows of subject i. Under A.1, *ŷ*_i_*^S^* therefore does not depend on y_i_, so *G*_i_*^S^* = 0 for every subject and data set (pointwise), and E(O_S_) = 0 by A.3 (in expectation). Subject-level cross-validated AUROC is nevertheless typically pessimistic relative to an external benchmark, mainly because pooling held-out predictions from different fold models biases a pooled AUROC downward (Section 2.3) and to a lesser extent because each model is fitted to about (1 − 1/k)n subjects (training-size pessimism; Hastie et al., 2009, Section 7.10.1); neither reflects same-predictor optimism.

### A.5 Decomposition of the penalty

Write 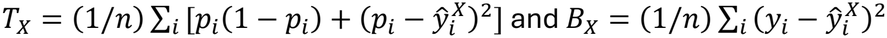 for X = N (naive) or S (subject-level), so that O_X_ = T_X_ − B_X_. Then, for every data set,

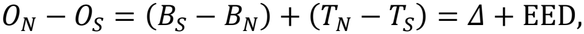

with 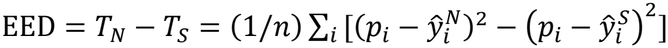; the p_i_(1 − p_i_) terms cancel because both procedures use the same subjects and aggregation. Taking expectations and using E(O_N_) = E(C) (A.3) and E(O_S_) = 0 (A.4),

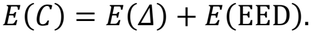

The expected penalty equals the expected observed Brier gap plus the expected extra squared distance of the naive predictions from p_i_ relative to the subject-level predictions. Naive and subject-level training folds contain about the same number of rows, but naive folds include rows of every subject (including the subject being predicted), whereas subject-level folds exclude about 1/k of the subjects entirely. EED is negative when the naive predictions are on average closer to p_i_, and positive when the dependence of the naive predictions on the subject’s own outcome moves them away from p_i_ on average. Because the two procedures also differ in their training samples, EED describes the two procedures as run and does not isolate an effect of leakage.

### A.6 Probability of cross-fold subject overlap

If each row independently receives one of k equally likely fold labels, the probability that all T rows of a subject receive the same label is *k*(1/*k*)*^T^* = *k*^1−*T*^. Cross-fold subject overlap therefore occurs with probability 1 − *k*^1−*T*^, which is at least 0.999999 for k = 10 and T ≥ 7. Exactly balanced or otherwise constrained allocations give slightly different values.

### A.7 Penalized logistic regression: first-order approximation

Consider a held-out row j of subject i in fold f, with predictor vector x_j_ (including the intercept), and let 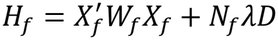 be the penalized information matrix at the fitted model for fold f’s training rows, where W_f_ contains the fitted Bernoulli variances, N_f_ is the number of training rows, λ is the penalty, and D is the penalty matrix after standardization (with no penalty on the intercept). Taking the expansion about the fit obtained with y_i_ = 0, changing y_i_ to 1 changes the outcome of each of subject i’s training rows, R_f_(i), by one, and changes the score at that fit by ∑*_k_*_∈*R*_*_f_*_(_*_i_*_)_ *x_k_*. A single Newton step gives the change in the coefficient vector as 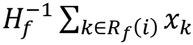 and the change in the predicted probability of row j as

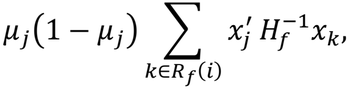

a sum of cross-leverage terms between the held-out row and the subject’s own training rows. Averaging over the subject’s held-out rows gives a first-order approximation to G_i_. It requires a converged fit and an invertible H_f_, and it neglects the curvature of the fit over a unit change in T related outcomes.

Unlike A.3 to A.5, the following averages over predictor generation and random fold assignment as well as outcomes. An approximation to E(G_i_) follows under further simplifications: the penalty is small relative to the likelihood curvature, the fitted variances are approximately constant (so that μ_j_(1 − μ_j_) and W_f_ cancel), and the standardized predictors are mutually uncorrelated, so that H_f_ is replaced by N_f_ w̄ I. Then *x_j_’H_f_*^-1^*x_k_* ≈ 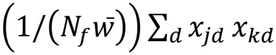, with E(x_jd_ x_kd_) = r_d_(j, k), the correlation between rows j and k of the same subject on predictor d (and 1 for the intercept). For a given held-out row, only the T − 1 other rows of subject i can appear in its training fold, and under random row assignment to folds of fixed size the expected proportion of training rows belonging to subject i is (T − 1)/(nT − 1). Averaging over predictors and fold assignment,

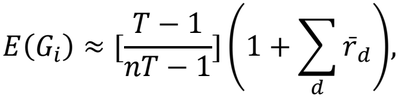

where r̄_d_ is the average of r_d_(j, k) over pairs of rows of the same subject. The factor is approximately 1/n for large T and gives E(G_i_) = 0 when T = 1, as it must. For an intercept-only model that predicts the training-fold event proportion the result is exact: flipping y_i_ changes that proportion by m_if_/N_f_, where m_if_ is the number of subject i’s rows in the training fold, and with folds of fixed size E(m_if_)/N_f_ = (T − 1)/(nT − 1), so that E(G_i_) = (T − 1)/(nT − 1). For a fixed predictor, r̄_d_ = 1. For a longitudinal predictor with unit variance, between-subject variance ICC, and within-subject AR(1) correlation ρ, r_d_(j, k) = ICC + (1 − ICC)*ρ*^|*tj*−*tk*|^, and there are T – ℓ pairs at lag ℓ among T(T − 1)/2 pairs, so 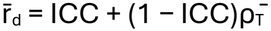 with *ρ̄_T_* = [2/ 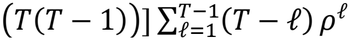. A fixed predictor therefore contributes as much as a longitudinal predictor with ICC = 1 (the limiting case), and a longitudinal predictor contributes in proportion to its within-subject correlation. The additive form depends on the simplifications above and need not hold with strongly correlated predictors, substantial shrinkage, or widely varying fitted probabilities. It also requires the number of predictors to be small relative to the number of subjects: for fixed predictors and large T it reduces to (p + 1)/n, which cannot be extrapolated to p comparable to n, and because rows of the same subject are dependent, the accuracy of replacing 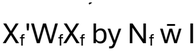 depends mainly on the number of subjects rather than the number of rows. In the validation simulation the correlation structure assumed here was confirmed for the data-generating model, and the approximation was within 7% of the simulated mean G_i_ in all 28 conditions (ratio 0.93 to 1.02, median 0.99; Supplementary Table S12). The approximation was least accurate when the signal was stronger and the sample smaller (ratios 0.93 and 0.94 for the fixed-only and mixed conditions at R^2^ = 0.30 and n = 50), consistent with its assumption of approximately constant fitted variances, and the differences exceeded Monte Carlo error in most conditions. In an extension with n = 50 held fixed (Supplementary Table S18), the approximation underestimated mean G_i_ by 6% to 8% at T = 2 and by 1% to 5% at T = 5 and 10, so that the number of rows per subject also affects its accuracy when that number is small, possibly because the inverse of the expected information understates the expected inverse when each training fold contains few rows; the intercept-only result was confirmed as exact.

### A.8 Adaptive learners

For gradient boosted trees G_i_ has no closed form and was computed by outcome flipping, which is exact for the procedure as run (A.2) provided the learner is deterministic given its seed; determinism was verified by repeating each naive cross-validation run with the same seed (maximum difference 0). G_i_ can be negative for individual subjects, and positive and negative values can cancel. A tree ensemble can give G_i_ approaching 1 when it effectively learns subject-specific outcomes; whether it does depends on the number of subjects, how distinguishable subjects are in predictor space, tree depth, regularization, and subsampling. The row-level matching rate (Section 2.7) was used as a descriptive surrogate for distinguishability; it is not a determinant of G_i_.

### A.9 Scope

The identity in A.3 concerns same-predictor Brier error; no corresponding identity for the AUROC follows from it. For naive cross-validation, the expected external Brier optimism equals E(C) plus a remainder reflecting new predictor values and the full-sample refit, whose sign is not fixed; the remainder was estimated in the simulation. The penalty requires the true p_i_, which are known only in simulation. In data they must be estimated, which introduces error in either direction. In the empirical illustration, where G_i_ was nonnegative for every subject, estimates from an adaptive learner’s own leak-free predictions were noisy and close to 0 or 1, which reduces p_i_(1 − p_i_); estimates from penalized logistic regression with subject-level cross-validation were therefore used as the primary choice, with the learner’s own and leave-one-cluster-out estimates as sensitivity analyses (Supplementary Text S1). Efron (2004, Remark A) notes that the model used to estimate a covariance penalty need not be the rule under assessment; the choice between plug-in models is a matter of calibration and is not settled by the identity.

## References

Airola, A., Pahikkala, T., Waegeman, W., De Baets, B., and Salakoski, T. (2011). An experimental comparison of cross-validation techniques for estimating the area under the ROC curve. Computational Statistics and Data Analysis, 55(4), 1828–1844.

Chaibub Neto, E., Pratap, A., Perumal, T.M., et al. (2019). Detecting the impact of subject characteristics on machine learning-based diagnostic applications. npj Digital Medicine, 2, 99.

Chen, T., and Guestrin, C. (2016). XGBoost: a scalable tree boosting system. In Proceedings of the 22nd ACM SIGKDD International Conference on Knowledge Discovery and Data Mining, 785–794.

Collins, G.S., Moons, K.G.M., Dhiman, P., et al. (2024). TRIPOD+AI statement: updated guidance for reporting clinical prediction models that use regression or machine learning methods. BMJ, 385, e078378.

Debray, T.P.A., Collins, G.S., Riley, R.D., et al. (2023). Transparent reporting of multivariable prediction models developed or validated using clustered data (TRIPOD-Cluster): explanation and elaboration. BMJ, 380, e071018.

DeLong, E.R., DeLong, D.M., and Clarke-Pearson, D.L. (1988). Comparing the areas under two or more correlated receiver operating characteristic curves: a nonparametric approach. Biometrics, 44(3), 837–845.

Efron, B. (2004). The estimation of prediction error: covariance penalties and cross-validation. Journal of the American Statistical Association, 99(467), 619–632.

Friedman, J., Hastie, T., and Tibshirani, R. (2010). Regularization paths for generalized linear models via coordinate descent. Journal of Statistical Software, 33(1), 1–22.

Hagan, J.L. (2026a). Quantifying the optimism of naive cross-validation for binary outcome prediction with repeated-measures predictors. medRxiv. DOI: 10.64898/2026.05.27.26354222.

Hagan, J.L. (2026b). mixed-predictors-cv: code for “Cross-Validated Generalized Leverage and the Optimism of Naive Cross-Validation for Clinical Prediction Models with Fixed and Repeated-Measures Predictors”, version v2.1.0. GitHub/Zenodo. DOI: 10.5281/zenodo.25652419.

Hagan, J.L. (2026c). Simulation results for “Cross-Validated Generalized Leverage and the Optimism of Naive Cross-Validation for Clinical Prediction Models with Fixed and Repeated-Measures Predictors.” Zenodo. DOI: 10.5281/zenodo.25649798.

Hagan, J.L. (2026d). cawCV: Cluster-Aware Cross-Validation Partitioning for Repeated-Measures Predictors, R package, version 0.1.0. Zenodo. DOI: 10.5281/zenodo.20789601.

Hastie, T., Tibshirani, R., and Friedman, J. (2009). The Elements of Statistical Learning: Data Mining, Inference, and Prediction (2nd ed.). Springer, New York.

Hornung, R., Nalenz, M., Schneider, L., Bender, A., Bothmann, L., Dumpert, F., Bischl, B., Augustin, T., and Boulesteix, A.-L. (2026). Evaluating machine learning models in nonstandard settings: an overview and new findings. Statistical Science, 41(3), 524–560. DOI: 10.1214/25-STS984.

Hurtado, M. and Pancaldi, V. (2026). A new pipeline for cross-validation fold-aware machine learning prediction of clinical outcomes addresses hidden data-leakage in omics based ‘predictors’. bioRxiv. DOI: 10.64898/2026.03.12.711429.

Kapoor, S. and Narayanan, A. (2023). Leakage and the reproducibility crisis in machine-learning-based science. Patterns, 4(9), 100804.

Korkmaz, S. (2026). bioLeak: leakage-aware modeling and diagnostics for machine learning in R. arXiv:2604.10965.

Little, M.A., Varoquaux, G., Saeb, S., et al. (2017). Using and understanding cross-validation strategies: perspectives on Saeb et al. GigaScience, 6(5), gix020.

Morris, T.P., White, I.R., and Crowther, M.J. (2019). Using simulation studies to evaluate statistical methods. Statistics in Medicine, 38(11), 2074–2102. DOI: 10.1002/sim.8086.

Parker, B.J., Günter, S., and Bedo, J. (2007). Stratification bias in low signal microarray studies. BMC Bioinformatics, 8, 326.

Qiu, J., Lake, D.E., and Henry, T.R. (2024). Fast leave-one-cluster-out cross-validation by clustered Network Information Criteria (NICc). arXiv:2405.20400.

Rabinowicz, A. and Rosset, S. (2022). Cross-validation for correlated data. Journal of the American Statistical Association, 117(538), 718–731.

Roberts, D.R., Bahn, V., Ciuti, S., et al. (2017). Cross-validation strategies for data with temporal, spatial, hierarchical, or phylogenetic structure. Ecography, 40(8), 913–929.

Robin, X., Turck, N., Hainard, A., et al. (2011). pROC: an open-source package for R and S+ to analyze and compare ROC curves. BMC Bioinformatics, 12, 77.

Rosenblatt, M., Tejavibulya, L., Jiang, R., et al. (2024). Data leakage inflates prediction performance in connectome-based machine learning models. Nature Communications, 15, 1829.

Saeb, S., Lonini, L., Jayaraman, A., Mohr, D.C., and Kording, K.P. (2017). The need to approximate the use-case in clinical machine learning. GigaScience, 6(5), gix019.

Signorelli, M., Spitali, P., Al-Khalili Szigyarto, C., The MARK-MD Consortium, and Tsonaka, R. (2021). Penalized regression calibration: a method for the prediction of survival outcomes using complex longitudinal and high-dimensional data. Statistics in Medicine, 40(27), 6178–6196.

Srivatsa, B., Hagan, J.L., Clark, R.H., and Kupke, K.G. (2022). Oxygenation factors associated with retinopathy of prematurity in infants of extremely low birth weight. Journal of Pediatrics. DOI: 10.1016/j.jpeds.2022.03.057.

Sullivan, B.A., Moreira, A.G., McAdams, R.M., et al. (2024). Comparing machine learning techniques for neonatal mortality prediction: insights from a modeling competition. Pediatric Research. DOI: 10.1038/s41390-024-03773-5.

Sweeney, L. (2002). k-anonymity: a model for protecting privacy. International Journal of Uncertainty, Fuzziness and Knowledge-Based Systems, 10(5), 557–570.

Tougui, I., Jilbab, A., and El Mhamdi, J. (2021). Impact of the choice of cross-validation techniques on the results of machine learning-based diagnostic applications. Healthcare Informatics Research, 27(3), 189–199.

Wei, B.-C., Hu, Y.-Q., and Fung, W.-K. (1998). Generalized leverage and its applications. Scandinavian Journal of Statistics, 25(1), 25–37.

Yuval, O. and Rosset, S. (2025). Cross validation for correlated data in classification models. Proceedings of Machine Learning Research (AISTATS 2025), 258, 1702–1710.

