## Supplementary Tables for "Cross-Validated Generalized Leverage and the Optimism of Naive Cross-Validation for Clinical Prediction Models with Fixed and Repeated-Measures Predictors"

Supplementary Table S1. Full Arm A condition-level results, 27 conditions ($p_F$ in {2, 5, 10}, n in {50, 100, 200}, $R^2$ in {0.05, 0.15, 0.30}), both learners, 500 iterations per condition. $AUROC_{ext}$ is the mean out-of-sample AUROC on the independent 5,000-subject reference cohort. Delta values are optimism relative to $AUROC_{ext}$. MCSE, Monte Carlo standard error. LR, penalized logistic regression.

| Learner | n | $p_F$ | $R_2$ | $AUROC_{ext}$ | AUROC naive | AUROC subject | Delta naive | Delta subject | MCSE naive | MCSE subject |
|---|---|---|---|---|---|---|---|---|---|---|
| LR | 50 | 2 | 0.05 | 0.581 | 0.643 | 0.511 | +0.063 | -0.070 | 0.00317 | 0.00589 |
| | | | 0.15 | 0.674 | 0.708 | 0.620 | +0.034 | -0.054 | 0.00334 | 0.00494 |
| | | | 0.30 | 0.759 | 0.775 | 0.713 | +0.016 | -0.046 | 0.00288 | 0.00380 |
| | | 5 | 0.05 | 0.559 | 0.701 | 0.515 | +0.142 | -0.044 | 0.00273 | 0.00495 |
| | | | 0.15 | 0.640 | 0.748 | 0.593 | +0.108 | -0.048 | 0.00317 | 0.00524 |
| | | | 0.30 | 0.726 | 0.802 | 0.679 | +0.076 | -0.047 | 0.00283 | 0.00421 |
| | | 10 | 0.05 | 0.541 | 0.769 | 0.501 | +0.228 | -0.040 | 0.00275 | 0.00485 |
| | | | 0.15 | 0.611 | 0.812 | 0.577 | +0.201 | -0.034 | 0.00301 | 0.00483 |
| | | | 0.30 | 0.691 | 0.855 | 0.650 | +0.164 | -0.041 | 0.00281 | 0.00443 |
| | 100 | 2 | 0.05 | 0.595 | 0.627 | 0.552 | +0.032 | -0.043 | 0.00242 | 0.00385 |
| | | | 0.15 | 0.685 | 0.700 | 0.657 | +0.014 | -0.029 | 0.00227 | 0.00281 |
| | | | 0.30 | 0.764 | 0.773 | 0.745 | +0.009 | -0.020 | 0.00205 | 0.00231 |
| | | 5 | 0.05 | 0.574 | 0.657 | 0.538 | +0.083 | -0.036 | 0.00223 | 0.00379 |
| | | | 0.15 | 0.667 | 0.723 | 0.639 | +0.057 | -0.028 | 0.00224 | 0.00324 |
| | | | 0.30 | 0.749 | 0.792 | 0.732 | +0.043 | -0.017 | 0.00212 | 0.00267 |
| | | 10 | 0.05 | 0.559 | 0.705 | 0.538 | +0.146 | -0.021 | 0.00210 | 0.00350 |
| | | | 0.15 | 0.642 | 0.756 | 0.622 | +0.114 | -0.020 | 0.00215 | 0.00322 |
| | | | 0.30 | 0.727 | 0.809 | 0.699 | +0.081 | -0.029 | 0.00201 | 0.00296 |
| | 200 | 2 | 0.05 | 0.605 | 0.618 | 0.578 | +0.012 | -0.027 | 0.00181 | 0.00254 |

| Learner | n | $p_F$ | $R_2$ | $AUROC_{ext}$ | AUROC naive | AUROC subject | Delta naive | Delta subject | MCSE naive | MCSE subject |
|---|---|---|---|---|---|---|---|---|---|---|
| | | | 0.15 | 0.690 | 0.696 | 0.675 | +0.006 | -0.014 | 0.00162 | 0.00182 |
| | | | 0.30 | 0.767 | 0.771 | 0.757 | +0.004 | -0.010 | 0.00151 | 0.00163 |
| | | 5 | 0.05 | 0.590 | 0.637 | 0.568 | +0.047 | -0.022 | 0.00163 | 0.00254 |
| | | | 0.15 | 0.679 | 0.709 | 0.666 | +0.030 | -0.013 | 0.00163 | 0.00201 |
| | | | 0.30 | 0.760 | 0.779 | 0.750 | +0.020 | -0.010 | 0.00146 | 0.00167 |
| | | 10 | 0.05 | 0.575 | 0.663 | 0.560 | +0.088 | -0.015 | 0.00155 | 0.00236 |
| | | | 0.15 | 0.664 | 0.727 | 0.651 | +0.063 | -0.013 | 0.00155 | 0.00210 |
| | | | 0.30 | 0.748 | 0.792 | 0.736 | +0.044 | -0.012 | 0.00150 | 0.00188 |
| XGBoost | 50 | 2 | 0.05 | 0.525 | 1.000 | 0.509 | +0.475 | -0.016 | 0.00102 | 0.00474 |
| | | | 0.15 | 0.573 | 1.000 | 0.542 | +0.427 | -0.030 | 0.00153 | 0.00479 |
| | | | 0.30 | 0.634 | 1.000 | 0.611 | +0.366 | -0.023 | 0.00172 | 0.00445 |
| | | 5 | 0.05 | 0.528 | 1.000 | 0.497 | +0.472 | -0.031 | 0.00100 | 0.00512 |
| | | | 0.15 | 0.577 | 1.000 | 0.540 | +0.423 | -0.037 | 0.00156 | 0.00466 |
| | | | 0.30 | 0.639 | 1.000 | 0.600 | +0.361 | -0.039 | 0.00161 | 0.00459 |
| | | 10 | 0.05 | 0.523 | 1.000 | 0.497 | +0.477 | -0.026 | 0.00091 | 0.00531 |
| | | | 0.15 | 0.565 | 1.000 | 0.534 | +0.435 | -0.031 | 0.00126 | 0.00522 |
| | | | 0.30 | 0.616 | 1.000 | 0.582 | +0.384 | -0.035 | 0.00129 | 0.00492 |
| | 100 | 2 | 0.05 | 0.532 | 0.999 | 0.518 | +0.467 | -0.013 | 0.00089 | 0.00340 |
| | | | 0.15 | 0.588 | 0.999 | 0.569 | +0.411 | -0.019 | 0.00121 | 0.00310 |
| | | | 0.30 | 0.661 | 1.000 | 0.645 | +0.339 | -0.016 | 0.00121 | 0.00305 |
| | | 5 | 0.05 | 0.534 | 1.000 | 0.520 | +0.466 | -0.014 | 0.00088 | 0.00353 |
| | | | 0.15 | 0.596 | 1.000 | 0.576 | +0.404 | -0.019 | 0.00112 | 0.00337 |
| | | | 0.30 | 0.670 | 1.000 | 0.650 | +0.330 | -0.020 | 0.00108 | 0.00316 |

| Learner | n | $p_F$ | $R_2$ | $AUROC_{ext}$ | AUROC naive | AUROC subject | Delta naive | Delta subject | MCSE naive | MCSE subject |
|---|---|---|---|---|---|---|---|---|---|---|
| | | 10 | 0.05 | 0.532 | 1.000 | 0.519 | +0.468 | -0.013 | 0.00078 | 0.00365 |
| | | | 0.15 | 0.584 | 1.000 | 0.570 | +0.416 | -0.014 | 0.00099 | 0.00335 |
| | | | 0.30 | 0.646 | 1.000 | 0.622 | +0.354 | -0.024 | 0.00101 | 0.00317 |
| | 200 | 2 | 0.05 | 0.538 | 0.975 | 0.528 | +0.437 | -0.010 | 0.00084 | 0.00237 |
| | | | 0.15 | 0.605 | 0.975 | 0.593 | +0.370 | -0.013 | 0.00103 | 0.00235 |
| | | | 0.30 | 0.685 | 0.980 | 0.676 | +0.295 | -0.009 | 0.00084 | 0.00215 |
| | | 5 | 0.05 | 0.542 | 0.999 | 0.531 | +0.457 | -0.011 | 0.00074 | 0.00253 |
| | | | 0.15 | 0.613 | 0.999 | 0.602 | +0.386 | -0.011 | 0.00085 | 0.00235 |
| | | | 0.30 | 0.693 | 0.999 | 0.680 | +0.306 | -0.013 | 0.00074 | 0.00201 |
| | | 10 | 0.05 | 0.538 | 1.000 | 0.529 | +0.462 | -0.009 | 0.00071 | 0.00250 |
| | | | 0.15 | 0.602 | 1.000 | 0.595 | +0.398 | -0.007 | 0.00085 | 0.00244 |
| | | | 0.30 | 0.674 | 1.000 | 0.664 | +0.326 | -0.010 | 0.00075 | 0.00220 |

Supplementary Table S2. Full Arm B condition-level results, 108 conditions ($p_L$ in {2, 5}, ICC in {0.3, 0.7, 0.9}, ρ in {0.3, 0.7}, n in {50, 100, 200}), both learners, averaged over signal strength ($R^2$ in {0.05, 0.15, 0.30}), 500 iterations per condition. Delta values are mean naive and subject-level optimism relative to $AUROC_{ext}$. MCSE, Monte Carlo standard error (mean across $R^2$ levels). LR, penalized logistic regression.

| Learner | $p_L$ | ICC | rho | n | Delta naive | Delta subject | MCSE naive | MCSE subject |
|---|---|---|---|---|---|---|---|---|
| LR | 2 | 0.3 | 0.3 | 50 | +0.028 | -0.120 | 0.00340 | 0.00585 |
| | | | | 100 | +0.016 | -0.066 | 0.00237 | 0.00362 |
| | | | | 200 | +0.008 | -0.033 | 0.00165 | 0.00221 |
| | | | 0.7 | 50 | +0.032 | -0.100 | 0.00325 | 0.00545 |
| | | | | 100 | +0.017 | -0.054 | 0.00226 | 0.00335 |
| | | | | 200 | +0.008 | -0.028 | 0.00162 | 0.00211 |
| | | 0.7 | 0.3 | 50 | +0.038 | -0.067 | 0.00310 | 0.00506 |
| | | | | 100 | +0.018 | -0.036 | 0.00218 | 0.00305 |
| | | | | 200 | +0.009 | -0.018 | 0.00164 | 0.00203 |
| | | | 0.7 | 50 | +0.036 | -0.067 | 0.00309 | 0.00495 |
| | | | | 100 | +0.017 | -0.036 | 0.00227 | 0.00316 |
| | | | | 200 | +0.008 | -0.020 | 0.00164 | 0.00201 |
| | | 0.9 | 0.3 | 50 | +0.038 | -0.058 | 0.00310 | 0.00484 |
| | | | | 100 | +0.017 | -0.033 | 0.00219 | 0.00302 |
| | | | | 200 | +0.012 | -0.013 | 0.00157 | 0.00188 |
| | | | 0.7 | 50 | +0.039 | -0.055 | 0.00304 | 0.00485 |
| | | | | 100 | +0.017 | -0.032 | 0.00223 | 0.00306 |
| | | | | 200 | +0.009 | -0.017 | 0.00159 | 0.00191 |

| Learner | $p_L$ | ICC | rho | n | Delta naive | Delta subject | MCSE naive | MCSE subject |
|---|---|---|---|---|---|---|---|---|
| | 5 | 0.3 | 0.3 | 50 | +0.093 | -0.093 | 0.00298 | 0.00533 |
| | | | | 100 | +0.053 | -0.054 | 0.00218 | 0.00352 |
| | | | | 200 | +0.029 | -0.031 | 0.00159 | 0.00221 |
| | | | 0.7 | 50 | +0.098 | -0.080 | 0.00293 | 0.00526 |
| | | | | 100 | +0.057 | -0.043 | 0.00216 | 0.00338 |
| | | | | 200 | +0.031 | -0.026 | 0.00156 | 0.00217 |
| | | 0.7 | 0.3 | 50 | +0.106 | -0.050 | 0.00289 | 0.00490 |
| | | | | 100 | +0.059 | -0.030 | 0.00217 | 0.00323 |
| | | | | 200 | +0.029 | -0.021 | 0.00161 | 0.00213 |
| | | | 0.7 | 50 | +0.106 | -0.053 | 0.00285 | 0.00488 |
| | | | | 100 | +0.058 | -0.033 | 0.00214 | 0.00328 |
| | | | | 200 | +0.031 | -0.017 | 0.00154 | 0.00204 |
| | | 0.9 | 0.3 | 50 | +0.110 | -0.044 | 0.00295 | 0.00492 |
| | | | | 100 | +0.059 | -0.027 | 0.00211 | 0.00305 |
| | | | | 200 | +0.031 | -0.016 | 0.00159 | 0.00207 |
| | | | 0.7 | 50 | +0.108 | -0.046 | 0.00293 | 0.00489 |
| | | | | 100 | +0.060 | -0.029 | 0.00217 | 0.00322 |
| | | | | 200 | +0.031 | -0.017 | 0.00156 | 0.00205 |
| XGBoost | 2 | 0.3 | 0.3 | 50 | +0.042 | -0.122 | 0.00352 | 0.00553 |
| | | | | 100 | +0.023 | -0.068 | 0.00242 | 0.00352 |
| | | | | 200 | +0.012 | -0.036 | 0.00165 | 0.00221 |

| Learner | $p_L$ | ICC | rho | n | Delta naive | Delta subject | MCSE naive | MCSE subject |
|---|---|---|---|---|---|---|---|---|
| | | | 0.7 | 50 | +0.061 | -0.103 | 0.00317 | 0.00526 |
| | | | | 100 | +0.031 | -0.058 | 0.00228 | 0.00334 |
| | | | | 200 | +0.016 | -0.031 | 0.00158 | 0.00214 |
| | | 0.7 | 0.3 | 50 | +0.091 | -0.070 | 0.00276 | 0.00488 |
| | | | | 100 | +0.047 | -0.041 | 0.00208 | 0.00311 |
| | | | | 200 | +0.026 | -0.021 | 0.00154 | 0.00206 |
| | | | 0.7 | 50 | +0.101 | -0.071 | 0.00274 | 0.00488 |
| | | | | 100 | +0.056 | -0.040 | 0.00203 | 0.00314 |
| | | | | 200 | +0.028 | -0.023 | 0.00150 | 0.00205 |
| | | 0.9 | 0.3 | 50 | +0.157 | -0.057 | 0.00264 | 0.00476 |
| | | | | 100 | +0.090 | -0.037 | 0.00197 | 0.00315 |
| | | | | 200 | +0.051 | -0.017 | 0.00142 | 0.00202 |
| | | | 0.7 | 50 | +0.171 | -0.051 | 0.00247 | 0.00484 |
| | | | | 100 | +0.101 | -0.034 | 0.00197 | 0.00321 |
| | | | | 200 | +0.054 | -0.022 | 0.00146 | 0.00210 |
| | 5 | 0.3 | 0.3 | 50 | +0.156 | -0.092 | 0.00261 | 0.00517 |
| | | | | 100 | +0.099 | -0.053 | 0.00190 | 0.00344 |
| | | | | 200 | +0.056 | -0.032 | 0.00150 | 0.00222 |
| | | | 0.7 | 50 | +0.224 | -0.076 | 0.00222 | 0.00500 |
| | | | | 100 | +0.145 | -0.043 | 0.00168 | 0.00334 |
| | | | | 200 | +0.089 | -0.024 | 0.00134 | 0.00217 |
| | | 0.7 | 0.3 | 50 | +0.299 | -0.046 | 0.00187 | 0.00477 |

| Learner | $p_L$ | ICC | rho | n | Delta naive | Delta subject | MCSE naive | MCSE subject |
| --- | --- | --- | --- | --- | --- | --- | --- | --- |
| | | | | 100 | +0.211 | -0.030 | 0.00152 | 0.00331 |
| | | | | 200 | +0.135 | -0.021 | 0.00119 | 0.00219 |
| | | | 0.7 | 50 | +0.324 | -0.048 | 0.00177 | 0.00472 |
| | | | | 100 | +0.236 | -0.031 | 0.00132 | 0.00324 |
| | | | | 200 | +0.155 | -0.019 | 0.00112 | 0.00214 |
| | | 0.9 | 0.3 | 50 | +0.383 | -0.036 | 0.00155 | 0.00491 |
| | | | | 100 | +0.314 | -0.022 | 0.00127 | 0.00321 |
| | | | | 200 | +0.227 | -0.015 | 0.00107 | 0.00226 |
| | | | 0.7 | 50 | +0.387 | -0.030 | 0.00149 | 0.00474 |
| | | | | 100 | +0.328 | -0.023 | 0.00127 | 0.00321 |
| | | | | 200 | +0.241 | -0.014 | 0.00102 | 0.00217 |

Supplementary Table S3. Full Arm C condition-level results, summarized from 432 conditions (four ($p_F$, $p_L$) pairs: (2, 2), (5, 2), (5, 5), and (10, 5); n in {50, 100, 200}; ICC in {0.3, 0.7}; ρ in {0.3, 0.7}; $R^2$ in {0.05, 0.15, 0.30}; signal allocation fixed-dominant, longitudinal-dominant, or balanced), both learners, averaged over dependence parameters, signal strength, and signal allocation, 500 iterations per condition. Delta values are mean naive and subject-level optimism relative to $AUROC_{ext}$. MCSE, Monte Carlo standard error (mean across collapsed levels). LR, penalized logistic regression.

| Learner | $p_F$ | $p_L$ | n | Delta naive | Delta subject | MCSE naive | MCSE subject |
| --- | --- | --- | --- | --- | --- | --- | --- |
| LR | 2 | 2 | 50 | +0.082 | -0.055 | 0.00295 | 0.00502 |
| | | | 100 | +0.044 | -0.033 | 0.00215 | 0.00322 |
| | | | 200 | +0.023 | -0.018 | 0.00157 | 0.00206 |
| | 5 | | 50 | +0.148 | -0.042 | 0.00288 | 0.00500 |
| | | | 100 | +0.085 | -0.029 | 0.00211 | 0.00335 |
| | | | 200 | +0.048 | -0.016 | 0.00154 | 0.00215 |
| | | 5 | 50 | +0.180 | -0.041 | 0.00279 | 0.00503 |
| | | | 100 | +0.107 | -0.026 | 0.00203 | 0.00332 |
| | | | 200 | +0.060 | -0.017 | 0.00152 | 0.00220 |
| | 10 | | 50 | +0.258 | -0.034 | 0.00271 | 0.00500 |
| | | | 100 | +0.156 | -0.025 | 0.00202 | 0.00346 |
| | | | 200 | +0.092 | -0.015 | 0.00148 | 0.00226 |
| XGBoost | 2 | 2 | 50 | +0.440 | -0.032 | 0.00129 | 0.00467 |
| | | | 100 | +0.426 | -0.018 | 0.00102 | 0.00330 |
| | | | 200 | +0.394 | -0.013 | 0.00086 | 0.00233 |
| | 5 | | 50 | +0.452 | -0.031 | 0.00112 | 0.00501 |
| | | | 100 | +0.438 | -0.020 | 0.00094 | 0.00352 |
| | | | 200 | +0.419 | -0.012 | 0.00078 | 0.00243 |

| Learner | $p_F$ | $p_L$ | n | Delta naive | Delta subject | MCSE naive | MCSE subject |
|---|---|---|---|---|---|---|---|
| | | 5 | 50 | +0.452 | -0.030 | 0.00112 | 0.00500 |
| | | | 100 | +0.439 | -0.018 | 0.00093 | 0.00351 |
| | | | 200 | +0.423 | -0.012 | 0.00076 | 0.00242 |
| | 10 | | 50 | +0.462 | -0.030 | 0.00098 | 0.00516 |
| | | | 100 | +0.450 | -0.018 | 0.00084 | 0.00360 |
| | | | 200 | +0.435 | -0.011 | 0.00072 | 0.00249 |

Supplementary Table S4. Brier-scale optimism for Arm A (fixed-only predictors), 27 conditions, both learners. Brier Delta naive is the mean of ($Brier_{ext} - Brier_{naive}$) across 500 iterations; positive values indicate optimism. The predictor-count gradient is recovered on this scale in conditions where AUROC naive is censored near 1.000. MCSE, Monte Carlo standard error of the naive Brier optimism. LR, penalized logistic regression.

| Learner | n | $p_F$ | $R_2$ | Brier Delta naive | Brier Delta subject | MCSE |
|---|---|---|---|---|---|---|
| LR | 50 | 2 | 0.05 | +0.029 | -0.001 | 0.00117 |
| | | | 0.15 | +0.026 | -0.002 | 0.00138 |
| | | | 0.30 | +0.021 | -0.005 | 0.00139 |
| | | 5 | 0.05 | +0.060 | -0.003 | 0.00154 |
| | | | 0.15 | +0.057 | -0.003 | 0.00170 |
| | | | 0.30 | +0.049 | -0.008 | 0.00161 |
| | | 10 | 0.05 | +0.116 | -0.012 | 0.00214 |
| | | | 0.15 | +0.115 | -0.007 | 0.00236 |
| | | | 0.30 | +0.109 | -0.011 | 0.00236 |
| | 100 | 2 | 0.05 | +0.014 | -0.000 | 0.00069 |
| | | | 0.15 | +0.012 | -0.002 | 0.00080 |
| | | | 0.30 | +0.011 | -0.001 | 0.00090 |
| | | 5 | 0.05 | +0.028 | -0.002 | 0.00091 |
| | | | 0.15 | +0.027 | -0.002 | 0.00096 |
| | | | 0.30 | +0.026 | +0.000 | 0.00109 |
| | | 10 | 0.05 | +0.056 | -0.002 | 0.00108 |
| | | | 0.15 | +0.052 | -0.003 | 0.00115 |
| | | | 0.30 | +0.045 | -0.007 | 0.00117 |

| Learner | n | $p_F$ | $R_2$ | Brier Delta naive | Brier Delta subject | MCSE |
|---|---|---|---|---|---|---|
| | 200 | 2 | 0.05 | +0.006 | -0.001 | 0.00039 |
| | | | 0.15 | +0.006 | -0.000 | 0.00052 |
| | | | 0.30 | +0.005 | -0.001 | 0.00063 |
| | | 5 | 0.05 | +0.014 | -0.001 | 0.00047 |
| | | | 0.15 | +0.013 | -0.001 | 0.00060 |
| | | | 0.30 | +0.012 | -0.001 | 0.00065 |
| | | 10 | 0.05 | +0.026 | -0.002 | 0.00057 |
| | | | 0.15 | +0.026 | -0.001 | 0.00067 |
| | | | 0.30 | +0.023 | -0.002 | 0.00075 |
| XGBoost | 50 | 2 | 0.05 | +0.322 | +0.001 | 0.00106 |
| | | | 0.15 | +0.302 | -0.007 | 0.00109 |
| | | | 0.30 | +0.278 | -0.003 | 0.00111 |
| | | 5 | 0.05 | +0.354 | -0.007 | 0.00094 |
| | | | 0.15 | +0.332 | -0.010 | 0.00107 |
| | | | 0.30 | +0.304 | -0.011 | 0.00104 |
| | | 10 | 0.05 | +0.362 | -0.003 | 0.00096 |
| | | | 0.15 | +0.343 | -0.004 | 0.00109 |
| | | | 0.30 | +0.317 | -0.007 | 0.00106 |
| | 100 | 2 | 0.05 | +0.244 | -0.003 | 0.00098 |
| | | | 0.15 | +0.233 | -0.005 | 0.00093 |
| | | | 0.30 | +0.216 | -0.004 | 0.00086 |

| Learner | n | $p_F$ | $R_2$ | Brier Delta naive | Brier Delta subject | MCSE |
|---|---|---|---|---|---|---|
| | | 5 | 0.05 | +0.294 | -0.005 | 0.00084 |
| | | | 0.15 | +0.277 | -0.006 | 0.00076 |
| | | | 0.30 | +0.253 | -0.005 | 0.00071 |
| | | 10 | 0.05 | +0.311 | -0.003 | 0.00074 |
| | | | 0.15 | +0.293 | -0.004 | 0.00070 |
| | | | 0.30 | +0.269 | -0.008 | 0.00067 |
| | 200 | 2 | 0.05 | +0.171 | -0.003 | 0.00068 |
| | | | 0.15 | +0.163 | -0.004 | 0.00064 |
| | | | 0.30 | +0.152 | -0.002 | 0.00061 |
| | | 5 | 0.05 | +0.223 | -0.004 | 0.00071 |
| | | | 0.15 | +0.212 | -0.003 | 0.00063 |
| | | | 0.30 | +0.194 | -0.004 | 0.00055 |
| | | 10 | 0.05 | +0.246 | -0.004 | 0.00065 |
| | | | 0.15 | +0.237 | -0.001 | 0.00057 |
| | | | 0.30 | +0.219 | -0.003 | 0.00047 |

Supplementary Table S5. Fingerprint stability and subject uniqueness across the full intraclass correlation grid, 108 conditions ($p_L$ in {2, 5}, ICC in {0, 0.1, 0.3, 0.5, 0.7, 0.9, 0.95, 0.99, 1}, ρ in {0.3, 0.7}, n in {50, 100, 200}). u (Q4) and u (Q10) are the mean proportion of subjects occupying a singleton equivalence class under quartile and decile binning, respectively. Stability is the mean fingerprint stability statistic, computed by nearest-neighbor matching of subject-level fingerprint means across naive folds; it does not use binning, which applies only to the uniqueness columns. MCSE, Monte Carlo standard error.

| $p_L$ | rho | n | ICC | u (Q4) | u (Q10) | Stability (Q4) | Stability (Q10) | MCSE stab (Q4) | MCSE stab (Q10) |
|---|---|---|---|---|---|---|---|---|---|
| 2 | 0.3 | 50 | 0.00 | 0.036 | 0.714 | 0.090 | 0.016 | 0.00108 | 0.00050 |
| | | | 0.10 | 0.035 | 0.718 | 0.148 | 0.031 | 0.00136 | 0.00070 |
| | | | 0.30 | 0.035 | 0.709 | 0.241 | 0.060 | 0.00178 | 0.00092 |
| | | | 0.50 | 0.036 | 0.714 | 0.334 | 0.091 | 0.00238 | 0.00118 |
| | | | 0.70 | 0.033 | 0.718 | 0.450 | 0.149 | 0.00291 | 0.00170 |
| | | | 0.90 | 0.034 | 0.718 | 0.640 | 0.298 | 0.00255 | 0.00205 |
| | | | 0.95 | 0.035 | 0.713 | 0.724 | 0.398 | 0.00266 | 0.00286 |
| | | | 0.99 | 0.036 | 0.721 | 0.847 | 0.626 | 0.00186 | 0.00261 |
| | | | 1.00 | 0.036 | 0.722 | 1.000 | 1.000 | 0.00000 | 0.00000 |
| | | 100 | 0.00 | 0.001 | 0.428 | 0.089 | 0.016 | 0.00077 | 0.00036 |
| | | | 0.10 | 0.001 | 0.424 | 0.149 | 0.031 | 0.00101 | 0.00048 |
| | | | 0.30 | 0.001 | 0.425 | 0.241 | 0.059 | 0.00135 | 0.00069 |
| | | | 0.50 | 0.000 | 0.427 | 0.337 | 0.097 | 0.00180 | 0.00082 |
| | | | 0.70 | 0.001 | 0.423 | 0.459 | 0.157 | 0.00180 | 0.00111 |
| | | | 0.90 | 0.001 | 0.432 | 0.659 | 0.314 | 0.00195 | 0.00171 |
| | | | 0.95 | 0.001 | 0.425 | 0.746 | 0.432 | 0.00181 | 0.00174 |
| | | | 0.99 | 0.001 | 0.421 | 0.868 | 0.668 | 0.00144 | 0.00212 |

| $p_L$ | rho | n | ICC | u (Q4) | u (Q10) | Stability (Q4) | Stability (Q10) | MCSE stab (Q4) | MCSE stab (Q10) |
|---|---|---|---|---|---|---|---|---|---|
| | | | 1.00 | 0.001 | 0.428 | 1.000 | 1.000 | 0.00000 | 0.00000 |
| | | 200 | 0.00 | 0.000 | 0.149 | 0.088 | 0.016 | 0.00058 | 0.00027 |
| | | | 0.10 | 0.000 | 0.147 | 0.149 | 0.032 | 0.00073 | 0.00034 |
| | | | 0.30 | 0.000 | 0.148 | 0.242 | 0.060 | 0.00095 | 0.00047 |
| | | | 0.50 | 0.000 | 0.146 | 0.342 | 0.097 | 0.00110 | 0.00063 |
| | | | 0.70 | 0.000 | 0.149 | 0.466 | 0.159 | 0.00135 | 0.00083 |
| | | | 0.90 | 0.000 | 0.148 | 0.669 | 0.327 | 0.00141 | 0.00119 |
| | | | 0.95 | 0.000 | 0.149 | 0.759 | 0.450 | 0.00120 | 0.00132 |
| | | | 0.99 | 0.000 | 0.148 | 0.882 | 0.699 | 0.00084 | 0.00123 |
| | | | 1.00 | 0.000 | 0.147 | 1.000 | 1.000 | 0.00000 | 0.00000 |
| | 0.7 | 50 | 0.00 | 0.036 | 0.719 | 0.163 | 0.036 | 0.00152 | 0.00076 |
| | | | 0.10 | 0.036 | 0.713 | 0.205 | 0.050 | 0.00175 | 0.00090 |
| | | | 0.30 | 0.036 | 0.713 | 0.279 | 0.073 | 0.00201 | 0.00112 |
| | | | 0.50 | 0.036 | 0.714 | 0.368 | 0.108 | 0.00233 | 0.00124 |
| | | | 0.70 | 0.035 | 0.716 | 0.479 | 0.167 | 0.00268 | 0.00155 |
| | | | 0.90 | 0.035 | 0.718 | 0.664 | 0.320 | 0.00249 | 0.00224 |
| | | | 0.95 | 0.035 | 0.716 | 0.740 | 0.423 | 0.00233 | 0.00261 |
| | | | 0.99 | 0.036 | 0.722 | 0.856 | 0.639 | 0.00174 | 0.00273 |
| | | | 1.00 | 0.032 | 0.718 | 1.000 | 1.000 | 0.00000 | 0.00000 |
| | | 100 | 0.00 | 0.001 | 0.427 | 0.163 | 0.036 | 0.00117 | 0.00054 |
| | | | 0.10 | 0.001 | 0.425 | 0.204 | 0.048 | 0.00133 | 0.00066 |
| | | | 0.30 | 0.001 | 0.427 | 0.285 | 0.076 | 0.00145 | 0.00078 |

| $p_L$ | rho | n | ICC | u (Q4) | u (Q10) | Stability (Q4) | Stability (Q10) | MCSE stab (Q4) | MCSE stab (Q10) |
|---|---|---|---|---|---|---|---|---|---|
| | | | 0.50 | 0.000 | 0.425 | 0.373 | 0.112 | 0.00177 | 0.00099 |
| | | | 0.70 | 0.001 | 0.428 | 0.493 | 0.178 | 0.00204 | 0.00122 |
| | | | 0.90 | 0.001 | 0.425 | 0.679 | 0.339 | 0.00176 | 0.00145 |
| | | | 0.95 | 0.001 | 0.427 | 0.764 | 0.459 | 0.00167 | 0.00188 |
| | | | 0.99 | 0.001 | 0.423 | 0.877 | 0.687 | 0.00124 | 0.00162 |
| | | | 1.00 | 0.001 | 0.422 | 1.000 | 1.000 | 0.00000 | 0.00000 |
| | | 200 | 0.00 | 0.000 | 0.148 | 0.162 | 0.035 | 0.00075 | 0.00039 |
| | | | 0.10 | 0.000 | 0.148 | 0.204 | 0.048 | 0.00086 | 0.00044 |
| | | | 0.30 | 0.000 | 0.149 | 0.285 | 0.076 | 0.00101 | 0.00053 |
| | | | 0.50 | 0.000 | 0.148 | 0.380 | 0.116 | 0.00118 | 0.00059 |
| | | | 0.70 | 0.000 | 0.147 | 0.497 | 0.180 | 0.00130 | 0.00087 |
| | | | 0.90 | 0.000 | 0.148 | 0.691 | 0.355 | 0.00127 | 0.00125 |
| | | | 0.95 | 0.000 | 0.148 | 0.773 | 0.477 | 0.00127 | 0.00139 |
| | | | 0.99 | 0.000 | 0.149 | 0.889 | 0.713 | 0.00088 | 0.00123 |
| | | | 1.00 | 0.000 | 0.150 | 1.000 | 1.000 | 0.00000 | 0.00000 |
| 5 | 0.3 | 50 | 0.00 | 0.967 | 1.000 | 0.002 | 0.000 | 0.00016 | 0.00002 |
| | | | 0.10 | 0.968 | 1.000 | 0.009 | 0.000 | 0.00032 | 0.00005 |
| | | | 0.30 | 0.966 | 1.000 | 0.030 | 0.001 | 0.00058 | 0.00012 |
| | | | 0.50 | 0.968 | 1.000 | 0.067 | 0.003 | 0.00111 | 0.00018 |
| | | | 0.70 | 0.966 | 1.000 | 0.142 | 0.010 | 0.00163 | 0.00037 |
| | | | 0.90 | 0.969 | 1.000 | 0.337 | 0.054 | 0.00242 | 0.00087 |
| | | | 0.95 | 0.970 | 1.000 | 0.456 | 0.107 | 0.00248 | 0.00142 |

| $p_L$ | rho | n | ICC | u (Q4) | u (Q10) | Stability (Q4) | Stability (Q10) | MCSE stab (Q4) | MCSE stab (Q10) |
|---|---|---|---|---|---|---|---|---|---|
| | | | 0.99 | 0.965 | 1.000 | 0.668 | 0.314 | 0.00240 | 0.00223 |
| | | | 1.00 | 0.962 | 1.000 | 1.000 | 1.000 | 0.00000 | 0.00000 |
| | | 100 | 0.00 | 0.925 | 0.999 | 0.003 | 0.000 | 0.00012 | 0.00001 |
| | | | 0.10 | 0.924 | 1.000 | 0.009 | 0.000 | 0.00023 | 0.00003 |
| | | | 0.30 | 0.924 | 0.999 | 0.031 | 0.001 | 0.00046 | 0.00007 |
| | | | 0.50 | 0.924 | 0.999 | 0.071 | 0.003 | 0.00070 | 0.00015 |
| | | | 0.70 | 0.926 | 1.000 | 0.151 | 0.011 | 0.00121 | 0.00026 |
| | | | 0.90 | 0.921 | 1.000 | 0.361 | 0.061 | 0.00167 | 0.00067 |
| | | | 0.95 | 0.920 | 0.999 | 0.488 | 0.129 | 0.00186 | 0.00112 |
| | | | 0.99 | 0.922 | 0.999 | 0.708 | 0.371 | 0.00165 | 0.00160 |
| | | | 1.00 | 0.924 | 0.999 | 1.000 | 1.000 | 0.00000 | 0.00000 |
| | | 200 | 0.00 | 0.841 | 0.998 | 0.002 | 0.000 | 0.00008 | 0.00001 |
| | | | 0.10 | 0.840 | 0.998 | 0.009 | 0.000 | 0.00015 | 0.00002 |
| | | | 0.30 | 0.840 | 0.998 | 0.031 | 0.001 | 0.00032 | 0.00005 |
| | | | 0.50 | 0.841 | 0.999 | 0.072 | 0.003 | 0.00056 | 0.00010 |
| | | | 0.70 | 0.843 | 0.998 | 0.156 | 0.011 | 0.00082 | 0.00021 |
| | | | 0.90 | 0.842 | 0.999 | 0.376 | 0.068 | 0.00131 | 0.00048 |
| | | | 0.95 | 0.839 | 0.999 | 0.508 | 0.146 | 0.00133 | 0.00081 |
| | | | 0.99 | 0.841 | 0.999 | 0.730 | 0.412 | 0.00110 | 0.00118 |
| | | | 1.00 | 0.843 | 0.999 | 1.000 | 1.000 | 0.00000 | 0.00000 |
| | 0.7 | 50 | 0.00 | 0.968 | 1.000 | 0.011 | 0.000 | 0.00038 | 0.00006 |
| | | | 0.10 | 0.965 | 1.000 | 0.020 | 0.001 | 0.00046 | 0.00008 |

| $p_L$ | rho | n | ICC | u (Q4) | u (Q10) | Stability (Q4) | Stability (Q10) | MCSE stab (Q4) | MCSE stab (Q10) |
|---|---|---|---|---|---|---|---|---|---|
| | | | 0.30 | 0.965 | 1.000 | 0.046 | 0.002 | 0.00090 | 0.00014 |
| | | | 0.50 | 0.967 | 1.000 | 0.090 | 0.005 | 0.00111 | 0.00024 |
| | | | 0.70 | 0.968 | 1.000 | 0.170 | 0.014 | 0.00162 | 0.00041 |
| | | | 0.90 | 0.968 | 1.000 | 0.360 | 0.061 | 0.00265 | 0.00093 |
| | | | 0.95 | 0.967 | 1.000 | 0.478 | 0.124 | 0.00255 | 0.00147 |
| | | | 0.99 | 0.967 | 1.000 | 0.684 | 0.341 | 0.00245 | 0.00231 |
| | | | 1.00 | 0.966 | 1.000 | 1.000 | 1.000 | 0.00000 | 0.00000 |
| | | 100 | 0.00 | 0.923 | 1.000 | 0.012 | 0.000 | 0.00029 | 0.00004 |
| | | | 0.10 | 0.922 | 0.999 | 0.021 | 0.001 | 0.00037 | 0.00006 |
| | | | 0.30 | 0.923 | 0.999 | 0.047 | 0.002 | 0.00057 | 0.00011 |
| | | | 0.50 | 0.924 | 0.999 | 0.093 | 0.005 | 0.00085 | 0.00017 |
| | | | 0.70 | 0.925 | 0.999 | 0.180 | 0.016 | 0.00122 | 0.00032 |
| | | | 0.90 | 0.921 | 1.000 | 0.391 | 0.076 | 0.00182 | 0.00073 |
| | | | 0.95 | 0.923 | 1.000 | 0.511 | 0.149 | 0.00196 | 0.00110 |
| | | | 0.99 | 0.925 | 1.000 | 0.721 | 0.392 | 0.00162 | 0.00174 |
| | | | 1.00 | 0.925 | 0.999 | 1.000 | 1.000 | 0.00000 | 0.00000 |
| | | 200 | 0.00 | 0.842 | 0.998 | 0.011 | 0.000 | 0.00021 | 0.00003 |
| | | | 0.10 | 0.841 | 0.999 | 0.020 | 0.001 | 0.00025 | 0.00004 |
| | | | 0.30 | 0.839 | 0.999 | 0.048 | 0.002 | 0.00041 | 0.00008 |
| | | | 0.50 | 0.842 | 0.998 | 0.095 | 0.005 | 0.00065 | 0.00014 |
| | | | 0.70 | 0.842 | 0.999 | 0.185 | 0.016 | 0.00104 | 0.00022 |
| | | | 0.90 | 0.842 | 0.998 | 0.403 | 0.083 | 0.00121 | 0.00051 |

| $p_L$ | rho | n | ICC | u (Q4) | u (Q10) | Stability (Q4) | Stability (Q10) | MCSE stab (Q4) | MCSE stab (Q10) |
|---|---|---|---|---|---|---|---|---|---|
| | | | 0.95 | 0.838 | 0.998 | 0.529 | 0.167 | 0.00143 | 0.00089 |
| | | | 0.99 | 0.837 | 0.999 | 0.748 | 0.438 | 0.00129 | 0.00127 |
| | | | 1.00 | 0.843 | 0.998 | 1.000 | 1.000 | 0.00000 | 0.00000 |

Supplementary Table S6. Composition factorial, full breakdown by sample size and signal strength, all five predictor compositions, both learners. u is the mean raw subject uniqueness proportion. AUROC naive and AUROC subject are means across 500 iterations. Delta naive is optimism relative to $AUROC_{ext}$. At ceiling indicates whether mean naive AUROC reached or exceeded 0.999. LR, penalized logistic regression.

| Learner | Composition | n | $R^2$ | u | AUROC naive | AUROC subject | Delta naive | At ceiling |
|---|---|---|---|---|---|---|---|---|
| LR | 5 continuous | 50 | 0.05 | 1.000 | 0.706 | 0.516 | +0.148 | No |
| | | | 0.15 | 1.000 | 0.753 | 0.598 | +0.112 | No |
| | | | 0.30 | 1.000 | 0.810 | 0.692 | +0.081 | No |
| | | 100 | 0.05 | 1.000 | 0.662 | 0.541 | +0.086 | No |
| | | | 0.15 | 1.000 | 0.727 | 0.645 | +0.064 | No |
| | | | 0.30 | 1.000 | 0.791 | 0.729 | +0.042 | No |
| | | 200 | 0.05 | 1.000 | 0.640 | 0.572 | +0.049 | No |
| | | | 0.15 | 1.000 | 0.710 | 0.665 | +0.031 | No |
| | | | 0.30 | 1.000 | 0.783 | 0.752 | +0.023 | No |
| | 3 continuous + 2 binary | 50 | 0.05 | 1.000 | 0.706 | 0.509 | +0.147 | No |
| | | | 0.15 | 1.000 | 0.753 | 0.594 | +0.109 | No |
| | | | 0.30 | 1.000 | 0.817 | 0.697 | +0.086 | No |
| | | 100 | 0.05 | 1.000 | 0.664 | 0.543 | +0.087 | No |
| | | | 0.15 | 1.000 | 0.722 | 0.635 | +0.057 | No |
| | | | 0.30 | 1.000 | 0.792 | 0.730 | +0.041 | No |
| | | 200 | 0.05 | 1.000 | 0.639 | 0.568 | +0.047 | No |
| | | | 0.15 | 1.000 | 0.711 | 0.667 | +0.030 | No |
| | | | 0.30 | 1.000 | 0.782 | 0.751 | +0.021 | No |

| Learner | Composition | n | $R^2$ | u | AUROC naive | AUROC subject | Delta naive | At ceiling |
|---|---|---|---|---|---|---|---|---|
| | 2 continuous + 3 binary | 50 | 0.05 | 1.000 | 0.707 | 0.515 | +0.147 | No |
| | | | 0.15 | 1.000 | 0.757 | 0.601 | +0.110 | No |
| | | | 0.30 | 1.000 | 0.813 | 0.688 | +0.082 | No |
| | | 100 | 0.05 | 1.000 | 0.664 | 0.543 | +0.087 | No |
| | | | 0.15 | 1.000 | 0.726 | 0.639 | +0.059 | No |
| | | | 0.30 | 1.000 | 0.790 | 0.727 | +0.037 | No |
| | | 200 | 0.05 | 1.000 | 0.641 | 0.572 | +0.050 | No |
| | | | 0.15 | 1.000 | 0.712 | 0.668 | +0.033 | No |
| | | | 0.30 | 1.000 | 0.783 | 0.751 | +0.021 | No |
| | 1 continuous + 4 binary | 50 | 0.05 | 1.000 | 0.702 | 0.504 | +0.142 | No |
| | | | 0.15 | 1.000 | 0.755 | 0.601 | +0.111 | No |
| | | | 0.30 | 1.000 | 0.814 | 0.692 | +0.082 | No |
| | | 100 | 0.05 | 1.000 | 0.668 | 0.549 | +0.089 | No |
| | | | 0.15 | 1.000 | 0.725 | 0.638 | +0.055 | No |
| | | | 0.30 | 1.000 | 0.795 | 0.734 | +0.043 | No |
| | | 200 | 0.05 | 1.000 | 0.639 | 0.568 | +0.047 | No |
| | | | 0.15 | 1.000 | 0.713 | 0.669 | +0.032 | No |
| | | | 0.30 | 1.000 | 0.785 | 0.754 | +0.022 | No |
| | 5 binary | 50 | 0.05 | 0.212 | 0.699 | 0.508 | +0.138 | No |
| | | | 0.15 | 0.210 | 0.745 | 0.589 | +0.100 | No |
| | | | 0.30 | 0.213 | 0.809 | 0.693 | +0.075 | No |
| | | 100 | 0.05 | 0.043 | 0.659 | 0.540 | +0.083 | No |

| Learner | Composition | n | $R^2$ | u | AUROC naive | AUROC subject | Delta naive | At ceiling |
|---|---|---|---|---|---|---|---|---|
| | | | 0.15 | 0.044 | 0.722 | 0.639 | +0.054 | No |
| | | | 0.30 | 0.043 | 0.790 | 0.730 | +0.037 | No |
| | | 200 | 0.05 | 0.002 | 0.639 | 0.571 | +0.047 | No |
| | | | 0.15 | 0.002 | 0.708 | 0.664 | +0.027 | No |
| | | | 0.30 | 0.002 | 0.781 | 0.749 | +0.019 | No |
| XGBoost | 5 continuous | 50 | 0.05 | 1.000 | 1.000 | 0.499 | +0.470 | Yes |
| | | | 0.15 | 1.000 | 1.000 | 0.541 | +0.424 | Yes |
| | | | 0.30 | 1.000 | 1.000 | 0.618 | +0.356 | Yes |
| | | 100 | 0.05 | 1.000 | 1.000 | 0.520 | +0.466 | Yes |
| | | | 0.15 | 1.000 | 1.000 | 0.583 | +0.404 | Yes |
| | | | 0.30 | 1.000 | 1.000 | 0.650 | +0.332 | Yes |
| | | 200 | 0.05 | 1.000 | 0.999 | 0.533 | +0.457 | Yes |
| | | | 0.15 | 1.000 | 1.000 | 0.604 | +0.387 | Yes |
| | | | 0.30 | 1.000 | 1.000 | 0.682 | +0.307 | Yes |
| | 3 continuous + 2 binary | 50 | 0.05 | 1.000 | 1.000 | 0.497 | +0.474 | Yes |
| | | | 0.15 | 1.000 | 1.000 | 0.542 | +0.426 | Yes |
| | | | 0.30 | 1.000 | 1.000 | 0.609 | +0.363 | Yes |
| | | 100 | 0.05 | 1.000 | 1.000 | 0.523 | +0.469 | Yes |
| | | | 0.15 | 1.000 | 1.000 | 0.571 | +0.413 | Yes |
| | | | 0.30 | 1.000 | 1.000 | 0.643 | +0.339 | Yes |
| | | 200 | 0.05 | 1.000 | 0.998 | 0.529 | +0.460 | No |

| Learner | Composition | n | $R^2$ | u | AUROC naive | AUROC subject | Delta naive | At ceiling |
|---|---|---|---|---|---|---|---|---|
| | | | 0.15 | 1.000 | 0.998 | 0.597 | +0.392 | No |
| | | | 0.30 | 1.000 | 0.999 | 0.675 | +0.310 | No |
| | 2 continuous + 3 binary | 50 | 0.05 | 1.000 | 1.000 | 0.492 | +0.475 | Yes |
| | | | 0.15 | 1.000 | 1.000 | 0.540 | +0.427 | Yes |
| | | | 0.30 | 1.000 | 1.000 | 0.611 | +0.365 | Yes |
| | | 100 | 0.05 | 1.000 | 1.000 | 0.513 | +0.469 | Yes |
| | | | 0.15 | 1.000 | 1.000 | 0.569 | +0.413 | Yes |
| | | | 0.30 | 1.000 | 1.000 | 0.639 | +0.338 | Yes |
| | | 200 | 0.05 | 1.000 | 0.995 | 0.529 | +0.457 | No |
| | | | 0.15 | 1.000 | 0.995 | 0.597 | +0.389 | No |
| | | | 0.30 | 1.000 | 0.996 | 0.676 | +0.307 | No |
| | 1 continuous + 4 binary | 50 | 0.05 | 1.000 | 1.000 | 0.502 | +0.474 | Yes |
| | | | 0.15 | 1.000 | 1.000 | 0.547 | +0.425 | Yes |
| | | | 0.30 | 1.000 | 1.000 | 0.613 | +0.356 | Yes |
| | | 100 | 0.05 | 1.000 | 0.997 | 0.518 | +0.464 | No |
| | | | 0.15 | 1.000 | 0.998 | 0.570 | +0.404 | No |
| | | | 0.30 | 1.000 | 0.999 | 0.652 | +0.329 | Yes |
| | | 200 | 0.05 | 1.000 | 0.965 | 0.531 | +0.424 | No |
| | | | 0.15 | 1.000 | 0.971 | 0.598 | +0.360 | No |
| | | | 0.30 | 1.000 | 0.978 | 0.684 | +0.281 | No |
| | 5 binary | 50 | 0.05 | 0.213 | 0.892 | 0.503 | +0.359 | No |
| | | | 0.15 | 0.210 | 0.907 | 0.572 | +0.314 | No |

| Learner | Composition | n | $R^2$ | u | AUROC naive | AUROC subject | Delta naive | At ceiling |
|---|---|---|---|---|---|---|---|---|
| | | | 0.30 | 0.207 | 0.925 | 0.640 | +0.254 | No |
| | | 100 | 0.05 | 0.043 | 0.809 | 0.520 | +0.269 | No |
| | | | 0.15 | 0.043 | 0.839 | 0.595 | +0.226 | No |
| | | | 0.30 | 0.043 | 0.875 | 0.676 | +0.179 | No |
| | | 200 | 0.05 | 0.002 | 0.731 | 0.536 | +0.176 | No |
| | | | 0.15 | 0.002 | 0.775 | 0.620 | +0.137 | No |
| | | | 0.30 | 0.002 | 0.827 | 0.710 | +0.099 | No |

Supplementary Table S7. Penalty sensitivity analysis. Six penalty levels evaluated across 12 conditions spanning the extremes of Arms A and B. $\|\beta\|$ is the mean $L_2$ coefficient norm. Main rule identifies the penalty used in the primary analysis ($\lambda = \log(1+1/n)/n$). Delta values are optimism relative to $AUROC_{ext}$. LR only (penalized logistic regression).

| Condition | Lambda | Main rule | $\|\beta\|$ | AUROC naive | Delta naive | Delta subject |
|---|---|---|---|---|---|---|
| A (fixed), $p_F=2$, $n=50$, $R^2=0.05$ | 1.00e-04 | No | 0.588 | 0.644 | +0.067 | -0.074 |
| | 3.96e-04 | Yes | 0.587 | 0.644 | +0.067 | -0.074 |
| | 1.00e-03 | No | 0.585 | 0.644 | +0.067 | -0.074 |
| | 1.00e-02 | No | 0.556 | 0.644 | +0.067 | -0.076 |
| | 5.00e-02 | No | 0.461 | 0.643 | +0.066 | -0.082 |
| | 2.00e-01 | No | 0.292 | 0.643 | +0.066 | -0.106 |
| A (fixed), $p_F=10$, $n=50$, $R^2=0.05$ | 1.00e-04 | No | 1.506 | 0.775 | +0.228 | -0.043 |
| | 3.96e-04 | Yes | 1.498 | 0.775 | +0.228 | -0.043 |
| | 1.00e-03 | No | 1.482 | 0.775 | +0.228 | -0.043 |
| | 1.00e-02 | No | 1.310 | 0.775 | +0.228 | -0.042 |
| | 5.00e-02 | No | 0.958 | 0.774 | +0.226 | -0.044 |
| | 2.00e-01 | No | 0.552 | 0.769 | +0.219 | -0.057 |
| A (fixed), $p_F=2$, $n=200$, $R^2=0.05$ | 2.49e-05 | Yes | 0.446 | 0.619 | +0.013 | -0.028 |
| | 1.00e-04 | No | 0.446 | 0.619 | +0.013 | -0.028 |
| | 1.00e-03 | No | 0.444 | 0.619 | +0.013 | -0.028 |
| | 1.00e-02 | No | 0.426 | 0.619 | +0.013 | -0.028 |
| | 5.00e-02 | No | 0.362 | 0.619 | +0.013 | -0.030 |
| | 2.00e-01 | No | 0.235 | 0.619 | +0.013 | -0.040 |
| A (fixed), $p_F=10$, $n=200$, $R^2=0.05$ | 2.49e-05 | Yes | 0.638 | 0.661 | +0.084 | -0.027 |

| Condition | Lambda | Main rule | $\lVert\beta\rVert$ | AUROC naive | Delta naive | Delta subject |
|---|---|---|---|---|---|---|
| | 1.00e-04 | No | 0.638 | 0.661 | +0.084 | -0.027 |
| | 1.00e-03 | No | 0.635 | 0.661 | +0.084 | -0.027 |
| | 1.00e-02 | No | 0.604 | 0.661 | +0.084 | -0.027 |
| | 5.00e-02 | No | 0.503 | 0.661 | +0.084 | -0.028 |
| | 2.00e-01 | No | 0.320 | 0.660 | +0.083 | -0.035 |
| A (fixed), $p_F=2$, $n=50$, $R^2=0.3$ | 1.00e-04 | No | 1.428 | 0.785 | +0.024 | -0.035 |
| | 3.96e-04 | Yes | 1.422 | 0.785 | +0.024 | -0.035 |
| | 1.00e-03 | No | 1.410 | 0.785 | +0.024 | -0.035 |
| | 1.00e-02 | No | 1.272 | 0.785 | +0.024 | -0.035 |
| | 5.00e-02 | No | 0.964 | 0.785 | +0.024 | -0.038 |
| | 2.00e-01 | No | 0.569 | 0.785 | +0.024 | -0.053 |
| A (fixed), $p_F=10$, $n=50$, $R^2=0.3$ | 1.00e-04 | No | 2.468 | 0.851 | +0.163 | -0.056 |
| | 3.96e-04 | Yes | 2.386 | 0.851 | +0.163 | -0.056 |
| | 1.00e-03 | No | 2.300 | 0.851 | +0.163 | -0.055 |
| | 1.00e-02 | No | 1.840 | 0.850 | +0.160 | -0.051 |
| | 5.00e-02 | No | 1.243 | 0.847 | +0.154 | -0.052 |
| | 2.00e-01 | No | 0.693 | 0.841 | +0.148 | -0.063 |
| A (fixed), $p_F=2$, $n=200$, $R^2=0.3$ | 2.49e-05 | Yes | 1.202 | 0.769 | +0.000 | -0.015 |
| | 1.00e-04 | No | 1.201 | 0.769 | +0.000 | -0.015 |
| | 1.00e-03 | No | 1.192 | 0.769 | +0.000 | -0.015 |
| | 1.00e-02 | No | 1.109 | 0.769 | +0.000 | -0.015 |

| Condition | Lambda | Main rule | $\|\beta\|$ | AUROC naive | Delta naive | Delta subject |
|---|---|---|---|---|---|---|
| | 5.00e-02 | No | 0.876 | 0.769 | +0.000 | -0.016 |
| | 2.00e-01 | No | 0.530 | 0.769 | +0.000 | -0.020 |
| A (fixed), $p_F$=10, n=200, $R^2$=0.3 | 2.49e-05 | Yes | 1.399 | 0.794 | +0.046 | -0.010 |
| | 1.00e-04 | No | 1.398 | 0.794 | +0.046 | -0.010 |
| | 1.00e-03 | No | 1.385 | 0.794 | +0.046 | -0.010 |
| | 1.00e-02 | No | 1.271 | 0.794 | +0.046 | -0.010 |
| | 5.00e-02 | No | 0.977 | 0.794 | +0.046 | -0.010 |
| | 2.00e-01 | No | 0.581 | 0.793 | +0.045 | -0.014 |
| B (long), $p_L$=2, n=50, $R^2$=0.15 | 1.00e-04 | No | 0.735 | 0.715 | +0.038 | -0.059 |
| | 3.96e-04 | Yes | 0.733 | 0.715 | +0.038 | -0.059 |
| | 1.00e-03 | No | 0.730 | 0.715 | +0.038 | -0.059 |
| | 1.00e-02 | No | 0.692 | 0.715 | +0.038 | -0.061 |
| | 5.00e-02 | No | 0.571 | 0.715 | +0.038 | -0.068 |
| | 2.00e-01 | No | 0.359 | 0.715 | +0.037 | -0.095 |
| B (long), $p_L$=5, n=50, $R^2$=0.15 | 1.00e-04 | No | 0.886 | 0.749 | +0.105 | -0.056 |
| | 3.96e-04 | Yes | 0.884 | 0.749 | +0.105 | -0.056 |
| | 1.00e-03 | No | 0.880 | 0.749 | +0.105 | -0.056 |
| | 1.00e-02 | No | 0.828 | 0.749 | +0.105 | -0.058 |
| | 5.00e-02 | No | 0.671 | 0.748 | +0.104 | -0.064 |
| | 2.00e-01 | No | 0.418 | 0.747 | +0.102 | -0.088 |
| B (long), $p_L$=2, n=200, $R^2$=0.15 | 2.49e-05 | Yes | 0.651 | 0.698 | +0.008 | -0.014 |

| Condition | Lambda | Main rule | $\|\beta\|$ | AUROC naive | Delta naive | Delta subject |
|---|---|---|---|---|---|---|
| | 1.00e-04 | No | 0.651 | 0.698 | +0.008 | -0.014 |
| | 1.00e-03 | No | 0.648 | 0.698 | +0.008 | -0.015 |
| | 1.00e-02 | No | 0.618 | 0.698 | +0.008 | -0.015 |
| | 5.00e-02 | No | 0.517 | 0.698 | +0.008 | -0.017 |
| | 2.00e-01 | No | 0.331 | 0.698 | +0.008 | -0.025 |
| B (long), $p_L$=5, n=200, $R^2$=0.15 | 2.49e-05 | Yes | 0.683 | 0.707 | +0.029 | -0.017 |
| | 1.00e-04 | No | 0.682 | 0.707 | +0.029 | -0.017 |
| | 1.00e-03 | No | 0.679 | 0.707 | +0.029 | -0.017 |
| | 1.00e-02 | No | 0.647 | 0.707 | +0.029 | -0.018 |
| | 5.00e-02 | No | 0.540 | 0.707 | +0.029 | -0.020 |
| | 2.00e-01 | No | 0.345 | 0.707 | +0.029 | -0.028 |

Supplementary Table S8. Mixed-fingerprint stability by fixed-predictor composition, 216 conditions. $s_F$ is the fixed-fingerprint stability; $s_L$ is the longitudinal-fingerprint stability; $s_{joint}$ is the joint fingerprint stability. Increment is $s_{joint} - \max(s_F, s_L)$, indicating the disambiguation contribution of combining fixed and longitudinal fingerprints; a negative increment indicates that the joint fingerprint is less stable than the better of the two individual fingerprints (complementary disambiguation). — denotes conditions with no fixed predictors. $p_L$, number of longitudinal predictors; ICC, intraclass correlation; $\rho$, lag-1 autocorrelation.

| Composition | $p_L$ | ICC | rho | n | $s_F$ | $s_L$ | $s_{joint}$ | Increment |
|---|---|---|---|---|---|---|---|---|
| none | 2 | 0.3 | 0.3 | 50 | — | 0.123 | 0.123 | +0.000 |
| | | | | 100 | — | 0.071 | 0.071 | +0.000 |
| | | | | 200 | — | 0.041 | 0.041 | +0.000 |
| | | | 0.7 | 50 | — | 0.154 | 0.154 | +0.000 |
| | | | | 100 | — | 0.090 | 0.090 | +0.000 |
| | | | | 200 | — | 0.054 | 0.054 | +0.000 |
| | | 0.7 | 0.3 | 50 | — | 0.302 | 0.302 | +0.000 |
| | | | | 100 | — | 0.197 | 0.197 | +0.000 |
| | | | | 200 | — | 0.122 | 0.122 | +0.000 |
| | | | 0.7 | 50 | — | 0.338 | 0.338 | +0.000 |
| | | | | 100 | — | 0.223 | 0.223 | +0.000 |
| | | | | 200 | — | 0.140 | 0.140 | +0.000 |
| | | 0.9 | 0.3 | 50 | — | 0.555 | 0.555 | +0.000 |
| | | | | 100 | — | 0.410 | 0.410 | +0.000 |
| | | | | 200 | — | 0.281 | 0.281 | +0.000 |
| | | | 0.7 | 50 | — | 0.584 | 0.584 | +0.000 |
| | | | | 100 | — | 0.440 | 0.440 | +0.000 |

| Composition | $p_L$ | ICC | rho | n | $s_F$ | $s_L$ | $s_{joint}$ | Increment |
|---|---|---|---|---|---|---|---|---|
| | | | | 200 | — | 0.309 | 0.309 | +0.000 |
| | 5 | 0.3 | 0.3 | 50 | — | 0.351 | 0.351 | +0.000 |
| | | | | 100 | — | 0.256 | 0.256 | +0.000 |
| | | | | 200 | — | 0.178 | 0.178 | +0.000 |
| | | | 0.7 | 50 | — | 0.455 | 0.455 | +0.000 |
| | | | | 100 | — | 0.353 | 0.353 | +0.000 |
| | | | | 200 | — | 0.259 | 0.259 | +0.000 |
| | | 0.7 | 0.3 | 50 | — | 0.805 | 0.805 | +0.000 |
| | | | | 100 | — | 0.720 | 0.720 | +0.000 |
| | | | | 200 | — | 0.623 | 0.623 | +0.000 |
| | | | 0.7 | 50 | — | 0.843 | 0.843 | +0.000 |
| | | | | 100 | — | 0.768 | 0.768 | +0.000 |
| | | | | 200 | — | 0.681 | 0.681 | +0.000 |
| | | 0.9 | 0.3 | 50 | — | 0.976 | 0.976 | +0.000 |
| | | | | 100 | — | 0.954 | 0.954 | +0.000 |
| | | | | 200 | — | 0.927 | 0.927 | +0.000 |
| | | | 0.7 | 50 | — | 0.981 | 0.981 | +0.000 |
| | | | | 100 | — | 0.965 | 0.965 | +0.000 |
| | | | | 200 | — | 0.940 | 0.940 | +0.000 |
| 1 continuous | 2 | 0.3 | 0.3 | 50 | 1.000 | 0.121 | 0.391 | -0.609 |
| | | | | 100 | 1.000 | 0.071 | 0.288 | -0.712 |
| | | | | 200 | 1.000 | 0.041 | 0.206 | -0.794 |

| Composition | $p_L$ | ICC | rho | n | $s_F$ | $s_L$ | $s_{joint}$ | Increment |
|---|---|---|---|---|---|---|---|---|
| | | | 0.7 | 50 | 1.000 | 0.151 | 0.446 | -0.554 |
| | | | | 100 | 1.000 | 0.093 | 0.339 | -0.661 |
| | | | | 200 | 1.000 | 0.054 | 0.249 | -0.751 |
| | | 0.7 | 0.3 | 50 | 1.000 | 0.303 | 0.674 | -0.326 |
| | | | | 100 | 1.000 | 0.196 | 0.555 | -0.445 |
| | | | | 200 | 1.000 | 0.123 | 0.441 | -0.559 |
| | | | 0.7 | 50 | 1.000 | 0.338 | 0.708 | -0.292 |
| | | | | 100 | 1.000 | 0.222 | 0.596 | -0.404 |
| | | | | 200 | 1.000 | 0.140 | 0.483 | -0.517 |
| | | 0.9 | 0.3 | 50 | 1.000 | 0.549 | 0.883 | -0.117 |
| | | | | 100 | 1.000 | 0.404 | 0.812 | -0.188 |
| | | | | 200 | 1.000 | 0.281 | 0.725 | -0.275 |
| | | | 0.7 | 50 | 1.000 | 0.587 | 0.902 | -0.098 |
| | | | | 100 | 1.000 | 0.438 | 0.839 | -0.161 |
| | | | | 200 | 1.000 | 0.311 | 0.756 | -0.244 |
| | 5 | 0.3 | 0.3 | 50 | 1.000 | 0.351 | 0.574 | -0.426 |
| | | | | 100 | 1.000 | 0.254 | 0.469 | -0.531 |
| | | | | 200 | 1.000 | 0.181 | 0.370 | -0.630 |
| | | | 0.7 | 50 | 1.000 | 0.451 | 0.665 | -0.335 |
| | | | | 100 | 1.000 | 0.349 | 0.566 | -0.434 |
| | | | | 200 | 1.000 | 0.259 | 0.469 | -0.531 |
| | | 0.7 | 0.3 | 50 | 1.000 | 0.807 | 0.919 | -0.081 |

| Composition | $p_L$ | ICC | rho | n | $s_F$ | $s_L$ | $s_{joint}$ | Increment |
|---|---|---|---|---|---|---|---|---|
| | | | | 100 | 1.000 | 0.721 | 0.872 | -0.128 |
| | | | | 200 | 1.000 | 0.621 | 0.811 | -0.189 |
| | | | 0.7 | 50 | 1.000 | 0.843 | 0.937 | -0.063 |
| | | | | 100 | 1.000 | 0.771 | 0.898 | -0.102 |
| | | | | 200 | 1.000 | 0.683 | 0.849 | -0.151 |
| | | 0.9 | 0.3 | 50 | 1.000 | 0.976 | 0.994 | -0.006 |
| | | | | 100 | 1.000 | 0.957 | 0.989 | -0.011 |
| | | | | 200 | 1.000 | 0.926 | 0.980 | -0.020 |
| | | | 0.7 | 50 | 1.000 | 0.980 | 0.995 | -0.005 |
| | | | | 100 | 1.000 | 0.965 | 0.991 | -0.009 |
| | | | | 200 | 1.000 | 0.941 | 0.985 | -0.015 |
| 2 continuous | 2 | 0.3 | 0.3 | 50 | 1.000 | 0.121 | 0.664 | -0.336 |
| | | | | 100 | 1.000 | 0.072 | 0.563 | -0.437 |
| | | | | 200 | 1.000 | 0.041 | 0.460 | -0.540 |
| | | | 0.7 | 50 | 1.000 | 0.152 | 0.711 | -0.289 |
| | | | | 100 | 1.000 | 0.092 | 0.616 | -0.384 |
| | | | | 200 | 1.000 | 0.054 | 0.517 | -0.483 |
| | | 0.7 | 0.3 | 50 | 1.000 | 0.302 | 0.877 | -0.123 |
| | | | | 100 | 1.000 | 0.198 | 0.812 | -0.188 |
| | | | | 200 | 1.000 | 0.122 | 0.737 | -0.263 |
| | | | 0.7 | 50 | 1.000 | 0.336 | 0.894 | -0.106 |
| | | | | 100 | 1.000 | 0.225 | 0.841 | -0.159 |

| Composition | $p_L$ | ICC | rho | n | $s_F$ | $s_L$ | $s_{joint}$ | Increment |
|---|---|---|---|---|---|---|---|---|
| | | | | 200 | 1.000 | 0.140 | 0.769 | -0.231 |
| | | 0.9 | 0.3 | 50 | 1.000 | 0.555 | 0.977 | -0.023 |
| | | | | 100 | 1.000 | 0.409 | 0.957 | -0.043 |
| | | | | 200 | 1.000 | 0.280 | 0.928 | -0.072 |
| | | | 0.7 | 50 | 1.000 | 0.580 | 0.981 | -0.019 |
| | | | | 100 | 1.000 | 0.438 | 0.965 | -0.035 |
| | | | | 200 | 1.000 | 0.308 | 0.939 | -0.061 |
| | 5 | 0.3 | 0.3 | 50 | 1.000 | 0.350 | 0.753 | -0.247 |
| | | | | 100 | 1.000 | 0.256 | 0.669 | -0.331 |
| | | | | 200 | 1.000 | 0.179 | 0.572 | -0.428 |
| | | | 0.7 | 50 | 1.000 | 0.461 | 0.814 | -0.186 |
| | | | | 100 | 1.000 | 0.349 | 0.741 | -0.259 |
| | | | | 200 | 1.000 | 0.260 | 0.662 | -0.338 |
| | | 0.7 | 0.3 | 50 | 1.000 | 0.804 | 0.967 | -0.033 |
| | | | | 100 | 1.000 | 0.720 | 0.944 | -0.056 |
| | | | | 200 | 1.000 | 0.624 | 0.914 | -0.086 |
| | | | 0.7 | 50 | 1.000 | 0.846 | 0.974 | -0.026 |
| | | | | 100 | 1.000 | 0.769 | 0.957 | -0.043 |
| | | | | 200 | 1.000 | 0.683 | 0.933 | -0.067 |
| | | 0.9 | 0.3 | 50 | 1.000 | 0.975 | 0.999 | -0.001 |
| | | | | 100 | 1.000 | 0.957 | 0.997 | -0.003 |
| | | | | 200 | 1.000 | 0.927 | 0.995 | -0.005 |

| Composition | $p_L$ | ICC | rho | n | $s_F$ | $s_L$ | $s_{joint}$ | Increment |
|---|---|---|---|---|---|---|---|---|
| | | | 0.7 | 50 | 1.000 | 0.981 | 0.999 | -0.001 |
| | | | | 100 | 1.000 | 0.964 | 0.998 | -0.002 |
| | | | | 200 | 1.000 | 0.941 | 0.996 | -0.004 |
| 2 continuous + 3 binary | 2 | 0.3 | 0.3 | 50 | 1.000 | 0.121 | 0.902 | -0.098 |
| | | | | 100 | 1.000 | 0.070 | 0.838 | -0.162 |
| | | | | 200 | 1.000 | 0.041 | 0.755 | -0.245 |
| | | | 0.7 | 50 | 1.000 | 0.150 | 0.917 | -0.083 |
| | | | | 100 | 1.000 | 0.091 | 0.865 | -0.135 |
| | | | | 200 | 1.000 | 0.053 | 0.792 | -0.208 |
| | | 0.7 | 0.3 | 50 | 1.000 | 0.303 | 0.973 | -0.027 |
| | | | | 100 | 1.000 | 0.196 | 0.953 | -0.047 |
| | | | | 200 | 1.000 | 0.123 | 0.922 | -0.078 |
| | | | 0.7 | 50 | 1.000 | 0.337 | 0.979 | -0.021 |
| | | | | 100 | 1.000 | 0.225 | 0.962 | -0.038 |
| | | | | 200 | 1.000 | 0.142 | 0.934 | -0.066 |
| | | 0.9 | 0.3 | 50 | 1.000 | 0.546 | 0.997 | -0.003 |
| | | | | 100 | 1.000 | 0.407 | 0.993 | -0.007 |
| | | | | 200 | 1.000 | 0.280 | 0.987 | -0.013 |
| | | | 0.7 | 50 | 1.000 | 0.581 | 0.997 | -0.003 |
| | | | | 100 | 1.000 | 0.438 | 0.995 | -0.005 |
| | | | | 200 | 1.000 | 0.310 | 0.989 | -0.011 |
| | 5 | 0.3 | 0.3 | 50 | 1.000 | 0.355 | 0.932 | -0.068 |

| Composition | $p_L$ | ICC | rho | n | $s_F$ | $s_L$ | $s_{joint}$ | Increment |
|---|---|---|---|---|---|---|---|---|
| | | | | 100 | 1.000 | 0.254 | 0.886 | -0.114 |
| | | | | 200 | 1.000 | 0.181 | 0.827 | -0.173 |
| | | | 0.7 | 50 | 1.000 | 0.454 | 0.952 | -0.048 |
| | | | | 100 | 1.000 | 0.350 | 0.917 | -0.083 |
| | | | | 200 | 1.000 | 0.261 | 0.872 | -0.128 |
| | | 0.7 | 0.3 | 50 | 1.000 | 0.804 | 0.994 | -0.006 |
| | | | | 100 | 1.000 | 0.722 | 0.989 | -0.011 |
| | | | | 200 | 1.000 | 0.623 | 0.980 | -0.020 |
| | | | 0.7 | 50 | 1.000 | 0.843 | 0.995 | -0.005 |
| | | | | 100 | 1.000 | 0.770 | 0.992 | -0.008 |
| | | | | 200 | 1.000 | 0.682 | 0.985 | -0.015 |
| | | 0.9 | 0.3 | 50 | 1.000 | 0.976 | 1.000 | -0.000 |
| | | | | 100 | 1.000 | 0.957 | 1.000 | -0.000 |
| | | | | 200 | 1.000 | 0.926 | 0.999 | -0.001 |
| | | | 0.7 | 50 | 1.000 | 0.980 | 1.000 | -0.000 |
| | | | | 100 | 1.000 | 0.965 | 1.000 | -0.000 |
| | | | | 200 | 1.000 | 0.940 | 0.999 | -0.001 |
| 5 continuous | 2 | 0.3 | 0.3 | 50 | 1.000 | 0.120 | 0.969 | -0.031 |
| | | | | 100 | 1.000 | 0.072 | 0.950 | -0.050 |
| | | | | 200 | 1.000 | 0.041 | 0.923 | -0.077 |
| | | | 0.7 | 50 | 1.000 | 0.150 | 0.975 | -0.025 |
| | | | | 100 | 1.000 | 0.090 | 0.959 | -0.041 |

| Composition | $p_L$ | ICC | rho | n | $s_F$ | $s_L$ | $s_{joint}$ | Increment |
|---|---|---|---|---|---|---|---|---|
| | | | | 200 | 1.000 | 0.054 | 0.938 | -0.062 |
| | | 0.7 | 0.3 | 50 | 1.000 | 0.303 | 0.995 | -0.005 |
| | | | | 100 | 1.000 | 0.196 | 0.991 | -0.009 |
| | | | | 200 | 1.000 | 0.122 | 0.986 | -0.014 |
| | | | 0.7 | 50 | 1.000 | 0.336 | 0.996 | -0.004 |
| | | | | 100 | 1.000 | 0.223 | 0.994 | -0.006 |
| | | | | 200 | 1.000 | 0.142 | 0.989 | -0.011 |
| | | 0.9 | 0.3 | 50 | 1.000 | 0.549 | 1.000 | -0.000 |
| | | | | 100 | 1.000 | 0.410 | 1.000 | -0.000 |
| | | | | 200 | 1.000 | 0.280 | 0.999 | -0.001 |
| | | | 0.7 | 50 | 1.000 | 0.580 | 1.000 | -0.000 |
| | | | | 100 | 1.000 | 0.441 | 1.000 | -0.000 |
| | | | | 200 | 1.000 | 0.311 | 0.999 | -0.001 |
| | 5 | 0.3 | 0.3 | 50 | 1.000 | 0.354 | 0.966 | -0.034 |
| | | | | 100 | 1.000 | 0.254 | 0.945 | -0.055 |
| | | | | 200 | 1.000 | 0.177 | 0.919 | -0.081 |
| | | | 0.7 | 50 | 1.000 | 0.462 | 0.975 | -0.025 |
| | | | | 100 | 1.000 | 0.353 | 0.960 | -0.040 |
| | | | | 200 | 1.000 | 0.260 | 0.940 | -0.060 |
| | | 0.7 | 0.3 | 50 | 1.000 | 0.804 | 0.998 | -0.002 |
| | | | | 100 | 1.000 | 0.723 | 0.996 | -0.004 |
| | | | | 200 | 1.000 | 0.624 | 0.993 | -0.007 |

| Composition | $p_L$ | ICC | rho | n | $s_F$ | $s_L$ | $s_{joint}$ | Increment |
|---|---|---|---|---|---|---|---|---|
| | | | 0.7 | 50 | 1.000 | 0.844 | 0.999 | -0.001 |
| | | | | 100 | 1.000 | 0.771 | 0.998 | -0.002 |
| | | | | 200 | 1.000 | 0.682 | 0.996 | -0.004 |
| | | 0.9 | 0.3 | 50 | 1.000 | 0.975 | 1.000 | -0.000 |
| | | | | 100 | 1.000 | 0.955 | 1.000 | -0.000 |
| | | | | 200 | 1.000 | 0.927 | 1.000 | -0.000 |
| | | | 0.7 | 50 | 1.000 | 0.980 | 1.000 | -0.000 |
| | | | | 100 | 1.000 | 0.965 | 1.000 | -0.000 |
| | | | | 200 | 1.000 | 0.940 | 1.000 | -0.000 |
| 5 binary | 2 | 0.3 | 0.3 | 50 | 0.524 | 0.124 | 0.768 | +0.244 |
| | | | | 100 | 0.319 | 0.072 | 0.626 | +0.307 |
| | | | | 200 | 0.167 | 0.041 | 0.460 | +0.293 |
| | | | 0.7 | 50 | 0.522 | 0.152 | 0.803 | +0.281 |
| | | | | 100 | 0.318 | 0.091 | 0.674 | +0.356 |
| | | | | 200 | 0.167 | 0.053 | 0.518 | +0.351 |
| | | 0.7 | 0.3 | 50 | 0.521 | 0.296 | 0.902 | +0.382 |
| | | | | 100 | 0.318 | 0.197 | 0.834 | +0.516 |
| | | | | 200 | 0.167 | 0.123 | 0.726 | +0.559 |
| | | | 0.7 | 50 | 0.523 | 0.335 | 0.914 | +0.391 |
| | | | | 100 | 0.317 | 0.225 | 0.850 | +0.532 |
| | | | | 200 | 0.167 | 0.142 | 0.753 | +0.586 |
| | | 0.9 | 0.3 | 50 | 0.525 | 0.547 | 0.969 | +0.421 |

| Composition | $p_L$ | ICC | rho | n | $s_F$ | $s_L$ | $s_{joint}$ | Increment |
|---|---|---|---|---|---|---|---|---|
| | | | | 100 | 0.318 | 0.405 | 0.940 | +0.534 |
| | | | | 200 | 0.167 | 0.280 | 0.886 | +0.605 |
| | | | 0.7 | 50 | 0.524 | 0.585 | 0.973 | +0.388 |
| | | | | 100 | 0.317 | 0.440 | 0.946 | +0.506 |
| | | | | 200 | 0.167 | 0.309 | 0.899 | +0.590 |
| | 5 | 0.3 | 0.3 | 50 | 0.527 | 0.348 | 0.892 | +0.365 |
| | | | | 100 | 0.317 | 0.256 | 0.815 | +0.498 |
| | | | | 200 | 0.167 | 0.179 | 0.711 | +0.531 |
| | | | 0.7 | 50 | 0.527 | 0.454 | 0.926 | +0.399 |
| | | | | 100 | 0.318 | 0.351 | 0.866 | +0.515 |
| | | | | 200 | 0.167 | 0.259 | 0.786 | +0.527 |
| | | 0.7 | 0.3 | 50 | 0.520 | 0.809 | 0.987 | +0.178 |
| | | | | 100 | 0.318 | 0.725 | 0.976 | +0.251 |
| | | | | 200 | 0.167 | 0.624 | 0.955 | +0.331 |
| | | | 0.7 | 50 | 0.519 | 0.841 | 0.991 | +0.150 |
| | | | | 100 | 0.319 | 0.772 | 0.982 | +0.210 |
| | | | | 200 | 0.167 | 0.680 | 0.966 | +0.286 |
| | | 0.9 | 0.3 | 50 | 0.526 | 0.975 | 0.999 | +0.024 |
| | | | | 100 | 0.317 | 0.957 | 0.998 | +0.041 |
| | | | | 200 | 0.167 | 0.926 | 0.996 | +0.071 |
| | | | 0.7 | 50 | 0.524 | 0.980 | 0.999 | +0.019 |

| Composition | $p_L$ | ICC | rho | n | $s_F$ | $s_L$ | $s_{joint}$ | Increment |
|---|---|---|---|---|---|---|---|---|
| | | | | 100 | 0.317 | 0.966 | 0.999 | +0.033 |
| | | | | 200 | 0.167 | 0.940 | 0.997 | +0.057 |

Supplementary Table S9. Empirical illustration: secondary outcome and reduced-predictor sensitivity analysis. AUROC values are means across 50 fold-assignment replications for naive and subject-level cross-validation; the leave-one-cluster-out (LOCO) estimate is deterministic with a 95% confidence interval by the DeLong method. Delta values are optimism relative to LOCO. LR, penalized logistic regression; LOCO, leave-one-cluster-out.

Panel A. Secondary outcome (severe retinopathy of prematurity, 15 events among 100 subjects). Full predictor set: 8 fixed covariates and 7 longitudinal oxygenation variables.

| Learner | Configuration | AUROC, naive | AUROC, subject-level | AUROC, LOCO (95% CI) | Δ naive | Δ subject-level |
| --- | --- | --- | --- | --- | --- | --- |
| LR | Fixed-only | 0.864 | 0.706 | 0.701 (0.507 to 0.896) | +0.163 | +0.005 |
| | Longitudinal-only | 0.700 | 0.508 | 0.507 (0.365 to 0.648) | +0.193 | +0.001 |
| | Mixed | 0.885 | 0.708 | 0.707 (0.513 to 0.902) | +0.177 | +0.001 |
| XGBoost | Fixed-only | 1.000 | 0.735 | 0.744 (0.604 to 0.884) | +0.256 | −0.010 |
| | Longitudinal-only | 0.790 | 0.557 | 0.570 (0.429 to 0.712) | +0.220 | −0.013 |
| | Mixed | 1.000 | 0.747 | 0.751 (0.612 to 0.890) | +0.249 | −0.003 |

Panel B. Reduced predictor set matched to simulation conditions ($p_F = 2$, $p_L = 2$): fixed covariates limited to birth weight and gestational age; longitudinal predictors limited to Avg_FiO2 and Avg_SpO2. Primary outcome (any retinopathy of prematurity, 48 events among 101 subjects). The reduced set does not include the five-minute Apgar score, so the subject excluded from the full-set analyses for a missing Apgar score is retained (101 subjects).

| Learner | Configuration | AUROC, naive | AUROC, subject-level | AUROC, LOCO (95% CI) | Δ naive | Δ subject-level |
| --- | --- | --- | --- | --- | --- | --- |
| LR | Fixed-only | 0.657 | 0.607 | 0.609 (0.497 to 0.722) | +0.048 | −0.002 |
| | Longitudinal-only | 0.667 | 0.588 | 0.603 (0.491 to 0.715) | +0.064 | −0.015 |
| | Mixed | 0.688 | 0.624 | 0.624 (0.513 to 0.735) | +0.065 | +0.001 |
| XGBoost | Fixed-only | 0.992 | 0.470 | 0.456 (0.340 to 0.571) | +0.537 | +0.015 |
| | Longitudinal-only | 0.680 | 0.598 | 0.606 (0.494 to 0.717) | +0.074 | −0.008 |

| Learner | Configuration | AUROC, naive | AUROC, subject-level | AUROC, LOCO (95% CI) | Δ naive | Δ subject-level |
|---|---|---|---|---|---|---|
| | Mixed | 0.999 | 0.531 | 0.524 (0.407 to 0.640) | +0.475 | +0.007 |

Panel C. Reduced predictor set as in Panel B. Secondary outcome (severe retinopathy of prematurity, 15 events among 101 subjects).

| Learner | Configuration | AUROC, naive | AUROC, subject-level | AUROC, LOCO (95% CI) | Δ naive | Δ subject-level |
|---|---|---|---|---|---|---|
| LR | Fixed-only | 0.705 | 0.649 | 0.648 (0.487 to 0.809) | +0.057 | +0.001 |
| | Longitudinal-only | 0.681 | 0.510 | 0.513 (0.367 to 0.660) | +0.167 | −0.003 |
| | Mixed | 0.733 | 0.654 | 0.660 (0.498 to 0.821) | +0.073 | −0.005 |
| XGBoost | Fixed-only | 0.996 | 0.616 | 0.647 (0.493 to 0.800) | +0.350 | −0.031 |
| | Longitudinal-only | 0.712 | 0.575 | 0.572 (0.440 to 0.704) | +0.140 | +0.003 |
| | Mixed | 1.000 | 0.629 | 0.638 (0.489 to 0.787) | +0.362 | −0.009 |

Supplementary Table S10. Condition-level Brier-scale optimism for all three simulation arms, both learners. Brier Delta naive is the mean of ($\text{Brier}_{\text{ext}} - \text{Brier}_{\text{naive}}$) across 500 iterations per condition; Brier Delta subject is the corresponding subject-level quantity. Positive values indicate optimism (naive CV underestimates prediction error). Arms B and C are collapsed over signal strength; Arm C is additionally collapsed over dependence parameters and signal allocation, consistent with Tables S2 and S3. MCSE, Monte Carlo standard error. LR, penalized logistic regression.

| Arm | Learner | Condition | Brier Delta naive | Brier Delta subject | MCSE |
|---|---|---|---|---|---|
| A | LR | $p_F=2$, $n=50$, $R^2=0.05$ | +0.029 | -0.001 | 0.00117 |
| | | $p_F=2$, $n=50$, $R^2=0.15$ | +0.026 | -0.002 | 0.00138 |
| | | $p_F=2$, $n=50$, $R^2=0.3$ | +0.021 | -0.005 | 0.00139 |
| | | $p_F=5$, $n=50$, $R^2=0.05$ | +0.060 | -0.003 | 0.00154 |
| | | $p_F=5$, $n=50$, $R^2=0.15$ | +0.057 | -0.003 | 0.00170 |
| | | $p_F=5$, $n=50$, $R^2=0.3$ | +0.049 | -0.008 | 0.00161 |
| | | $p_F=10$, $n=50$, $R^2=0.05$ | +0.116 | -0.012 | 0.00214 |
| | | $p_F=10$, $n=50$, $R^2=0.15$ | +0.115 | -0.007 | 0.00236 |
| | | $p_F=10$, $n=50$, $R^2=0.3$ | +0.109 | -0.011 | 0.00236 |
| | | $p_F=2$, $n=100$, $R^2=0.05$ | +0.014 | -0.000 | 0.00069 |
| | | $p_F=2$, $n=100$, $R^2=0.15$ | +0.012 | -0.002 | 0.00080 |
| | | $p_F=2$, $n=100$, $R^2=0.3$ | +0.011 | -0.001 | 0.00090 |
| | | $p_F=5$, $n=100$, $R^2=0.05$ | +0.028 | -0.002 | 0.00091 |
| | | $p_F=5$, $n=100$, $R^2=0.15$ | +0.027 | -0.002 | 0.00096 |
| | | $p_F=5$, $n=100$, $R^2=0.3$ | +0.026 | +0.000 | 0.00109 |
| | | $p_F=10$, $n=100$, $R^2=0.05$ | +0.056 | -0.002 | 0.00108 |
| | | $p_F=10$, $n=100$, $R^2=0.15$ | +0.052 | -0.003 | 0.00115 |

| Arm | Learner | Condition | Brier Delta naive | Brier Delta subject | MCSE |
|---|---|---|---|---|---|
| | | $p_F=10$, $n=100$, $R^2=0.3$ | +0.045 | -0.007 | 0.00117 |
| | | $p_F=2$, $n=200$, $R^2=0.05$ | +0.006 | -0.001 | 0.00039 |
| | | $p_F=2$, $n=200$, $R^2=0.15$ | +0.006 | -0.000 | 0.00052 |
| | | $p_F=2$, $n=200$, $R^2=0.3$ | +0.005 | -0.001 | 0.00063 |
| | | $p_F=5$, $n=200$, $R^2=0.05$ | +0.014 | -0.001 | 0.00047 |
| | | $p_F=5$, $n=200$, $R^2=0.15$ | +0.013 | -0.001 | 0.00060 |
| | | $p_F=5$, $n=200$, $R^2=0.3$ | +0.012 | -0.001 | 0.00065 |
| | | $p_F=10$, $n=200$, $R^2=0.05$ | +0.026 | -0.002 | 0.00057 |
| | | $p_F=10$, $n=200$, $R^2=0.15$ | +0.026 | -0.001 | 0.00067 |
| | | $p_F=10$, $n=200$, $R^2=0.3$ | +0.023 | -0.002 | 0.00075 |
| | XGBoost | $p_F=2$, $n=50$, $R^2=0.05$ | +0.322 | +0.001 | 0.00106 |
| | | $p_F=2$, $n=50$, $R^2=0.15$ | +0.302 | -0.007 | 0.00109 |
| | | $p_F=2$, $n=50$, $R^2=0.3$ | +0.278 | -0.003 | 0.00111 |
| | | $p_F=5$, $n=50$, $R^2=0.05$ | +0.354 | -0.007 | 0.00094 |
| | | $p_F=5$, $n=50$, $R^2=0.15$ | +0.332 | -0.010 | 0.00107 |
| | | $p_F=5$, $n=50$, $R^2=0.3$ | +0.304 | -0.011 | 0.00104 |
| | | $p_F=10$, $n=50$, $R^2=0.05$ | +0.362 | -0.003 | 0.00096 |
| | | $p_F=10$, $n=50$, $R^2=0.15$ | +0.343 | -0.004 | 0.00109 |
| | | $p_F=10$, $n=50$, $R^2=0.3$ | +0.317 | -0.007 | 0.00106 |
| | | $p_F=2$, $n=100$, $R^2=0.05$ | +0.244 | -0.003 | 0.00098 |
| | | $p_F=2$, $n=100$, $R^2=0.15$ | +0.233 | -0.005 | 0.00093 |
| | | $p_F=2$, $n=100$, $R^2=0.3$ | +0.216 | -0.004 | 0.00086 |

| Arm | Learner | Condition | Brier Delta naive | Brier Delta subject | MCSE |
|---|---|---|---|---|---|
| | | $p_F$=5, n=100, $R^2$=0.05 | +0.294 | -0.005 | 0.00084 |
| | | $p_F$=5, n=100, $R^2$=0.15 | +0.277 | -0.006 | 0.00076 |
| | | $p_F$=5, n=100, $R^2$=0.3 | +0.253 | -0.005 | 0.00071 |
| | | $p_F$=10, n=100, $R^2$=0.05 | +0.311 | -0.003 | 0.00074 |
| | | $p_F$=10, n=100, $R^2$=0.15 | +0.293 | -0.004 | 0.00070 |
| | | $p_F$=10, n=100, $R^2$=0.3 | +0.269 | -0.008 | 0.00067 |
| | | $p_F$=2, n=200, $R^2$=0.05 | +0.171 | -0.003 | 0.00068 |
| | | $p_F$=2, n=200, $R^2$=0.15 | +0.163 | -0.004 | 0.00064 |
| | | $p_F$=2, n=200, $R^2$=0.3 | +0.152 | -0.002 | 0.00061 |
| | | $p_F$=5, n=200, $R^2$=0.05 | +0.223 | -0.004 | 0.00071 |
| | | $p_F$=5, n=200, $R^2$=0.15 | +0.212 | -0.003 | 0.00063 |
| | | $p_F$=5, n=200, $R^2$=0.3 | +0.194 | -0.004 | 0.00055 |
| | | $p_F$=10, n=200, $R^2$=0.05 | +0.246 | -0.004 | 0.00065 |
| | | $p_F$=10, n=200, $R^2$=0.15 | +0.237 | -0.001 | 0.00057 |
| | | $p_F$=10, n=200, $R^2$=0.3 | +0.219 | -0.003 | 0.00047 |
| B | LR | $p_L$=2, ICC=0.3, $\rho$=0.3, n=50 | +0.013 | -0.001 | 0.00067 |
| | | $p_L$=2, ICC=0.3, $\rho$=0.3, n=100 | +0.007 | -0.000 | 0.00039 |
| | | $p_L$=2, ICC=0.3, $\rho$=0.3, n=200 | +0.004 | +0.000 | 0.00025 |
| | | $p_L$=2, ICC=0.3, $\rho$=0.7, n=50 | +0.015 | -0.001 | 0.00074 |
| | | $p_L$=2, ICC=0.3, $\rho$=0.7, n=100 | +0.008 | -0.000 | 0.00043 |
| | | $p_L$=2, ICC=0.3, $\rho$=0.7, n=200 | +0.004 | -0.000 | 0.00026 |
| | | $p_L$=2, ICC=0.7, $\rho$=0.3, n=50 | +0.020 | -0.001 | 0.00099 |

| Arm | Learner | Condition | Brier Delta naive | Brier Delta subject | MCSE |
|---|---|---|---|---|---|
| | | $p_L$=2, ICC=0.7, ρ=0.3, n=100 | +0.010 | -0.001 | 0.00057 |
| | | $p_L$=2, ICC=0.7, ρ=0.3, n=200 | +0.005 | -0.000 | 0.00038 |
| | | $p_L$=2, ICC=0.7, ρ=0.7, n=50 | +0.021 | -0.001 | 0.00098 |
| | | $p_L$=2, ICC=0.7, ρ=0.7, n=100 | +0.010 | -0.000 | 0.00061 |
| | | $p_L$=2, ICC=0.7, ρ=0.7, n=200 | +0.005 | -0.001 | 0.00040 |
| | | $p_L$=2, ICC=0.9, ρ=0.3, n=50 | +0.023 | -0.002 | 0.00116 |
| | | $p_L$=2, ICC=0.9, ρ=0.3, n=100 | +0.011 | -0.001 | 0.00071 |
| | | $p_L$=2, ICC=0.9, ρ=0.3, n=200 | +0.007 | +0.000 | 0.00046 |
| | | $p_L$=2, ICC=0.9, ρ=0.7, n=50 | +0.024 | -0.001 | 0.00119 |
| | | $p_L$=2, ICC=0.9, ρ=0.7, n=100 | +0.012 | -0.001 | 0.00072 |
| | | $p_L$=2, ICC=0.9, ρ=0.7, n=200 | +0.006 | -0.000 | 0.00047 |
| | | $p_L$=5, ICC=0.3, ρ=0.3, n=50 | +0.023 | -0.000 | 0.00079 |
| | | $p_L$=5, ICC=0.3, ρ=0.3, n=100 | +0.012 | -0.000 | 0.00045 |
| | | $p_L$=5, ICC=0.3, ρ=0.3, n=200 | +0.006 | +0.000 | 0.00025 |
| | | $p_L$=5, ICC=0.3, ρ=0.7, n=50 | +0.026 | -0.001 | 0.00083 |
| | | $p_L$=5, ICC=0.3, ρ=0.7, n=100 | +0.013 | -0.000 | 0.00047 |
| | | $p_L$=5, ICC=0.3, ρ=0.7, n=200 | +0.007 | +0.000 | 0.00029 |
| | | $p_L$=5, ICC=0.7, ρ=0.3, n=50 | +0.039 | -0.002 | 0.00114 |
| | | $p_L$=5, ICC=0.7, ρ=0.3, n=100 | +0.020 | -0.001 | 0.00067 |
| | | $p_L$=5, ICC=0.7, ρ=0.3, n=200 | +0.009 | -0.001 | 0.00043 |
| | | $p_L$=5, ICC=0.7, ρ=0.7, n=50 | +0.040 | -0.003 | 0.00118 |
| | | $p_L$=5, ICC=0.7, ρ=0.7, n=100 | +0.020 | -0.001 | 0.00069 |

| Arm | Learner | Condition | Brier Delta naive | Brier Delta subject | MCSE |
|---|---|---|---|---|---|
| | | $p_L$=5, ICC=0.7, ρ=0.7, n=200 | +0.010 | -0.000 | 0.00043 |
| | | $p_L$=5, ICC=0.9, ρ=0.3, n=50 | +0.050 | -0.003 | 0.00147 |
| | | $p_L$=5, ICC=0.9, ρ=0.3, n=100 | +0.024 | -0.001 | 0.00084 |
| | | $p_L$=5, ICC=0.9, ρ=0.3, n=200 | +0.012 | -0.001 | 0.00052 |
| | | $p_L$=5, ICC=0.9, ρ=0.7, n=50 | +0.050 | -0.003 | 0.00149 |
| | | $p_L$=5, ICC=0.9, ρ=0.7, n=100 | +0.024 | -0.002 | 0.00086 |
| | | $p_L$=5, ICC=0.9, ρ=0.7, n=200 | +0.012 | -0.001 | 0.00051 |
| | XGBoost | $p_L$=2, ICC=0.3, ρ=0.3, n=50 | +0.014 | -0.002 | 0.00066 |
| | | $p_L$=2, ICC=0.3, ρ=0.3, n=100 | +0.008 | -0.000 | 0.00038 |
| | | $p_L$=2, ICC=0.3, ρ=0.3, n=200 | +0.004 | +0.000 | 0.00024 |
| | | $p_L$=2, ICC=0.3, ρ=0.7, n=50 | +0.018 | -0.001 | 0.00072 |
| | | $p_L$=2, ICC=0.3, ρ=0.7, n=100 | +0.010 | -0.000 | 0.00042 |
| | | $p_L$=2, ICC=0.3, ρ=0.7, n=200 | +0.005 | -0.000 | 0.00025 |
| | | $p_L$=2, ICC=0.7, ρ=0.3, n=50 | +0.031 | -0.001 | 0.00093 |
| | | $p_L$=2, ICC=0.7, ρ=0.3, n=100 | +0.016 | -0.001 | 0.00055 |
| | | $p_L$=2, ICC=0.7, ρ=0.3, n=200 | +0.008 | -0.000 | 0.00036 |
| | | $p_L$=2, ICC=0.7, ρ=0.7, n=50 | +0.035 | -0.002 | 0.00094 |
| | | $p_L$=2, ICC=0.7, ρ=0.7, n=100 | +0.018 | -0.001 | 0.00057 |
| | | $p_L$=2, ICC=0.7, ρ=0.7, n=200 | +0.009 | -0.001 | 0.00037 |
| | | $p_L$=2, ICC=0.9, ρ=0.3, n=50 | +0.058 | -0.003 | 0.00113 |
| | | $p_L$=2, ICC=0.9, ρ=0.3, n=100 | +0.031 | -0.001 | 0.00070 |
| | | $p_L$=2, ICC=0.9, ρ=0.3, n=200 | +0.017 | +0.000 | 0.00045 |

| Arm | Learner | Condition | Brier Delta naive | Brier Delta subject | MCSE |
|---|---|---|---|---|---|
| | | $p_L$=2, ICC=0.9, ρ=0.7, n=50 | +0.063 | -0.002 | 0.00115 |
| | | $p_L$=2, ICC=0.9, ρ=0.7, n=100 | +0.034 | -0.001 | 0.00074 |
| | | $p_L$=2, ICC=0.9, ρ=0.7, n=200 | +0.017 | -0.001 | 0.00046 |
| | | $p_L$=5, ICC=0.3, ρ=0.3, n=50 | +0.032 | -0.000 | 0.00079 |
| | | $p_L$=5, ICC=0.3, ρ=0.3, n=100 | +0.017 | -0.000 | 0.00044 |
| | | $p_L$=5, ICC=0.3, ρ=0.3, n=200 | +0.009 | +0.000 | 0.00025 |
| | | $p_L$=5, ICC=0.3, ρ=0.7, n=50 | +0.048 | -0.001 | 0.00081 |
| | | $p_L$=5, ICC=0.3, ρ=0.7, n=100 | +0.027 | -0.000 | 0.00045 |
| | | $p_L$=5, ICC=0.3, ρ=0.7, n=200 | +0.015 | +0.000 | 0.00029 |
| | | $p_L$=5, ICC=0.7, ρ=0.3, n=50 | +0.100 | -0.002 | 0.00100 |
| | | $p_L$=5, ICC=0.7, ρ=0.3, n=100 | +0.059 | -0.001 | 0.00065 |
| | | $p_L$=5, ICC=0.7, ρ=0.3, n=200 | +0.033 | -0.001 | 0.00041 |
| | | $p_L$=5, ICC=0.7, ρ=0.7, n=50 | +0.115 | -0.004 | 0.00102 |
| | | $p_L$=5, ICC=0.7, ρ=0.7, n=100 | +0.069 | -0.002 | 0.00064 |
| | | $p_L$=5, ICC=0.7, ρ=0.7, n=200 | +0.040 | -0.001 | 0.00042 |
| | | $p_L$=5, ICC=0.9, ρ=0.3, n=50 | +0.188 | -0.005 | 0.00117 |
| | | $p_L$=5, ICC=0.9, ρ=0.3, n=100 | +0.121 | -0.002 | 0.00078 |
| | | $p_L$=5, ICC=0.9, ρ=0.3, n=200 | +0.073 | -0.002 | 0.00054 |
| | | $p_L$=5, ICC=0.9, ρ=0.7, n=50 | +0.200 | -0.002 | 0.00114 |
| | | $p_L$=5, ICC=0.9, ρ=0.7, n=100 | +0.131 | -0.003 | 0.00078 |
| | | $p_L$=5, ICC=0.9, ρ=0.7, n=200 | +0.079 | -0.002 | 0.00052 |
| C | LR | $p_F$=2, $p_L$=2, n=50 | +0.036 | -0.002 | 0.00128 |

| Arm | Learner | Condition | Brier Delta naive | Brier Delta subject | MCSE |
|---|---|---|---|---|---|
| | | $p_F=2, p_L=2, n=100$ | +0.018 | -0.001 | 0.00073 |
| | | $p_F=2, p_L=2, n=200$ | +0.009 | -0.001 | 0.00046 |
| | | $p_F=5, p_L=2, n=50$ | +0.067 | -0.004 | 0.00166 |
| | | $p_F=5, p_L=2, n=100$ | +0.032 | -0.002 | 0.00090 |
| | | $p_F=5, p_L=2, n=200$ | +0.016 | -0.001 | 0.00052 |
| | | $p_F=5, p_L=5, n=50$ | +0.082 | -0.005 | 0.00173 |
| | | $p_F=5, p_L=5, n=100$ | +0.039 | -0.002 | 0.00094 |
| | | $p_F=5, p_L=5, n=200$ | +0.019 | -0.001 | 0.00055 |
| | | $p_F=10, p_L=5, n=50$ | +0.141 | -0.010 | 0.00231 |
| | | $p_F=10, p_L=5, n=100$ | +0.064 | -0.004 | 0.00117 |
| | | $p_F=10, p_L=5, n=200$ | +0.031 | -0.002 | 0.00063 |
| | XGBoost | $p_F=2, p_L=2, n=50$ | +0.317 | -0.007 | 0.00123 |
| | | $p_F=2, p_L=2, n=100$ | +0.240 | -0.005 | 0.00100 |
| | | $p_F=2, p_L=2, n=200$ | +0.167 | -0.004 | 0.00070 |
| | | $p_F=5, p_L=2, n=50$ | +0.338 | -0.006 | 0.00101 |
| | | $p_F=5, p_L=2, n=100$ | +0.279 | -0.006 | 0.00083 |
| | | $p_F=5, p_L=2, n=200$ | +0.208 | -0.004 | 0.00068 |
| | | $p_F=5, p_L=5, n=50$ | +0.342 | -0.005 | 0.00107 |
| | | $p_F=5, p_L=5, n=100$ | +0.282 | -0.005 | 0.00084 |
| | | $p_F=5, p_L=5, n=200$ | +0.211 | -0.003 | 0.00069 |
| | | $p_F=10, p_L=5, n=50$ | +0.353 | -0.006 | 0.00101 |

| Arm | Learner | Condition | Brier Delta naive | Brier Delta subject | MCSE |
| --- | --- | --- | --- | --- | --- |
| | | $p_F=10$, $p_L=5$, $n=100$ | +0.302 | -0.005 | 0.00073 |
| | | $p_F=10$, $p_L=5$, $n=200$ | +0.239 | -0.004 | 0.00064 |

Supplementary Table S11. Between-iteration variability of subject-level cross-validated AUROC in the simulation, by condition.

| Fixed predictors | $R^2$ | Median AUROC | 2.5th percentile | 97.5th percentile | Width | SD |
| --- | --- | --- | --- | --- | --- | --- |
| 2 | 0.05 | 0.565 | 0.308 | 0.701 | 0.393 | 0.095 |
| 2 | 0.15 | 0.658 | 0.522 | 0.768 | 0.246 | 0.063 |
| 2 | 0.30 | 0.748 | 0.644 | 0.835 | 0.192 | 0.051 |
| 5 | 0.05 | 0.544 | 0.348 | 0.698 | 0.350 | 0.089 |
| 5 | 0.15 | 0.643 | 0.493 | 0.763 | 0.271 | 0.072 |
| 5 | 0.30 | 0.737 | 0.605 | 0.832 | 0.227 | 0.058 |
| 10 | 0.05 | 0.544 | 0.373 | 0.675 | 0.301 | 0.078 |
| 10 | 0.15 | 0.622 | 0.471 | 0.755 | 0.284 | 0.073 |
| 10 | 0.30 | 0.703 | 0.547 | 0.821 | 0.274 | 0.067 |

Arm A (fixed-only predictors), penalized logistic regression, n = 100 subjects, outcome prevalence targeted at 48.0%; 500 iterations per condition. Percentiles are of subject-level 10-fold cross-validated AUROC across iterations, and width is the difference between the 97.5th and 2.5th percentiles. Subject-level cross-validated AUROC is used as a proxy for the leave-one-cluster-out estimate, which was not computed in the simulation. For comparison, the empirical subject-level AUROC for the fixed-only configuration under penalized logistic regression was 0.703, and the width of the DeLong 95% confidence interval for the corresponding leave-one-cluster-out estimate (0.603 to 0.810) was 0.207.

Supplementary Table S12. Linear-learner approximation to the expected cross-validated generalized leverage (Appendix A.7) against the simulated mean $G_i$ under penalized logistic regression, by condition ($T = 30$; 100 replicates per condition). $\bar{r}$, average within-subject correlation of each longitudinal predictor; MCSE, Monte Carlo standard error. Mean $G_i$ under gradient boosted trees is shown for comparison; no approximation is available for that learner. Conditions below the rule are the sensitivity conditions with $\rho = 0.3$.

| Predictor set | n | $R^2$ | ICC | $\rho$ | $\bar{r}$ (longitudinal) | Approximate E(G) | Simulated mean G (MCSE) | Ratio | XGBoost mean G |
|---|---|---|---|---|---|---|---|---|---|
| Fixed-only | 50 | 0.15 | – | – | – | 0.1161 | 0.1214 (0.00039) | 0.96 | 0.913 |
| Fixed-only | 50 | 0.30 | – | – | – | 0.1161 | 0.1245 (0.00049) | 0.93 | 0.919 |
| Fixed-only | 200 | 0.15 | – | – | – | 0.0290 | 0.0293 (0.00001) | 0.99 | 0.555 |
| Fixed-only | 200 | 0.30 | – | – | – | 0.0290 | 0.0295 (0.00001) | 0.98 | 0.583 |
| Longitudinal-only | 50 | 0.15 | 0.3 | 0.7 | 0.400 | 0.0581 | 0.0571 (0.00023) | 1.02 | 0.109 |
| Longitudinal-only | 50 | 0.15 | 0.7 | 0.7 | 0.743 | 0.0912 | 0.0915 (0.00026) | 1.00 | 0.285 |
| Longitudinal-only | 50 | 0.15 | 0.9 | 0.7 | 0.914 | 0.1078 | 0.1098 (0.00028) | 0.98 | 0.505 |
| Longitudinal-only | 50 | 0.30 | 0.3 | 0.7 | 0.400 | 0.0581 | 0.0573 (0.00021) | 1.01 | 0.110 |
| Longitudinal-only | 50 | 0.30 | 0.7 | 0.7 | 0.743 | 0.0912 | 0.0923 (0.00027) | 0.99 | 0.288 |
| Longitudinal-only | 50 | 0.30 | 0.9 | 0.7 | 0.914 | 0.1078 | 0.1134 (0.00034) | 0.95 | 0.525 |
| Longitudinal-only | 200 | 0.15 | 0.3 | 0.7 | 0.400 | 0.0145 | 0.0145 (0.00003) | 1.00 | 0.032 |
| Longitudinal-only | 200 | 0.15 | 0.7 | 0.7 | 0.743 | 0.0228 | 0.0228 (0.00002) | 1.00 | 0.096 |
| Longitudinal-only | 200 | 0.15 | 0.9 | 0.7 | 0.914 | 0.0269 | 0.0271 (0.00001) | 0.99 | 0.193 |
| Longitudinal-only | 200 | 0.30 | 0.3 | 0.7 | 0.400 | 0.0145 | 0.0145 (0.00003) | 1.00 | 0.032 |
| Longitudinal-only | 200 | 0.30 | 0.7 | 0.7 | 0.743 | 0.0228 | 0.0229 (0.00002) | 1.00 | 0.097 |
| Longitudinal-only | 200 | 0.30 | 0.9 | 0.7 | 0.914 | 0.0269 | 0.0272 (0.00002) | 0.99 | 0.198 |
| Mixed | 50 | 0.15 | 0.3 | 0.7 | 0.400 | 0.1548 | 0.1571 (0.00049) | 0.99 | 0.907 |
| Mixed | 50 | 0.15 | 0.7 | 0.7 | 0.743 | 0.1879 | 0.1924 (0.00062) | 0.98 | 0.902 |
| Mixed | 50 | 0.30 | 0.3 | 0.7 | 0.400 | 0.1548 | 0.1601 (0.00060) | 0.97 | 0.905 |
| Mixed | 50 | 0.30 | 0.7 | 0.7 | 0.743 | 0.1879 | 0.1994 (0.00094) | 0.94 | 0.904 |
| Mixed | 200 | 0.15 | 0.3 | 0.7 | 0.400 | 0.0387 | 0.0388 (0.00003) | 1.00 | 0.529 |
| Mixed | 200 | 0.15 | 0.7 | 0.7 | 0.743 | 0.0470 | 0.0473 (0.00003) | 0.99 | 0.533 |

| Predictor set | n | $R^2$ | ICC | ρ | $\bar{r}$ (longitudinal) | Approximate E(G) | Simulated mean G (MCSE) | Ratio | XGBoost mean G |
|---|---|---|---|---|---|---|---|---|---|
| Mixed | 200 | 0.30 | 0.3 | 0.7 | 0.400 | 0.0387 | 0.0390 (0.00004) | 0.99 | 0.528 |
| Mixed | 200 | 0.30 | 0.7 | 0.7 | 0.743 | 0.0470 | 0.0477 (0.00003) | 0.99 | 0.538 |
| Longitudinal-only | 50 | 0.15 | 0.7 | 0.3 | 0.708 | 0.0879 | 0.0873 (0.00024) | 1.01 | 0.243 |
| Longitudinal-only | 200 | 0.15 | 0.7 | 0.3 | 0.708 | 0.0220 | 0.0220 (0.00002) | 1.00 | 0.080 |
| Mixed | 50 | 0.15 | 0.7 | 0.3 | 0.708 | 0.1846 | 0.1903 (0.00074) | 0.97 | 0.902 |
| Mixed | 200 | 0.15 | 0.7 | 0.3 | 0.708 | 0.0461 | 0.0464 (0.00003) | 0.99 | 0.528 |

Supplementary Table S13. Identity check, external optimism, AUROC, and row-level matching rate in the validation simulation, by condition and learner (100 replicates per condition). $O_{same} - C$, difference between same-predictor optimism and the covariance penalty, with its Monte Carlo standard error (MCSE); external Brier optimism equals $O_{same}$ plus the remainder. AUROC was computed by the Mann-Whitney formula, and an asterisk marks naive AUROC of 0.99 or higher. Row-level matching rate, proportion of held-out rows whose nearest training row (standardized predictors) belongs to the same subject. The final rows ($\rho = 0.3$) are the sensitivity conditions.

| Predictors | ICC | ρ | n | $R^2$ | Learner | $O_{same} - C$ (MCSE) | External Brier optimism | $O_{same}$ | Remainder | AUROC naive | AUROC subject | AUROC external | AUROC optimism (naive) | Row-level matching rate | Mean $G_i$ |
|---|---|---|---|---|---|---|---|---|---|---|---|---|---|---|---|
| Fixed only | – | – | 50 | 0.15 | Penalized LR | 0.0048 (0.0038) | 0.0617 | 0.0579 | 0.0038 | 0.759 | 0.608 | 0.645 | 0.114 | 1.000 | 0.121 |
| | | | | | XGBoost | -0.0014 (0.0018) | 0.3320 | 0.4019 | -0.0698 | 1.000* | 0.549 | 0.582 | 0.418 | 1.000 | 0.913 |
| Longitudinal only | 0.3 | 0.7 | | | Penalized LR | 0.0002 (0.0015) | 0.0261 | 0.0248 | 0.0013 | 0.733 | 0.552 | 0.646 | 0.087 | 0.194 | 0.057 |
| | | | | | XGBoost | -0.0008 (0.0014) | 0.0479 | 0.0459 | 0.0020 | 0.843 | 0.533 | 0.628 | 0.215 | 0.194 | 0.109 |
| Longitudinal only | 0.7 | 0.7 | | | Penalized LR | 0.0040 (0.0028) | 0.0454 | 0.0437 | 0.0017 | 0.758 | 0.607 | 0.647 | 0.110 | 0.567 | 0.091 |
| | | | | | XGBoost | 0.0010 (0.0023) | 0.1188 | 0.1234 | -0.0047 | 0.942 | 0.577 | 0.618 | 0.324 | 0.567 | 0.285 |
| Longitudinal only | 0.9 | 0.7 | | | Penalized LR | -0.0035 (0.0027) | 0.0452 | 0.0445 | 0.0007 | 0.740 | 0.587 | 0.644 | 0.096 | 0.918 | 0.110 |
| | | | | | XGBoost | -0.0011 (0.0023) | 0.1989 | 0.2192 | -0.0202 | 0.990* | 0.557 | 0.597 | 0.393 | 0.918 | 0.505 |
| Mixed | 0.3 | 0.7 | | | Penalized LR | 0.0022 (0.0029) | 0.0779 | 0.0714 | 0.0065 | 0.787 | 0.581 | 0.606 | 0.181 | 0.978 | 0.157 |

| Predictors | ICC | $\rho$ | n | $R^2$ | Learner | $O_{same} - C$ (MCSE) | External Brier optimism | $O_{same}$ | Remainder | AUROC naive | AUROC subject | AUROC external | AUROC optimism (naive) | Row-level matching rate | Mean $G_i$ |
|---|---|---|---|---|---|---|---|---|---|---|---|---|---|---|---|
| | | | | | XGBoost | -0.0013 (0.0020) | 0.3484 | 0.3997 | -0.0513 | 1.000* | 0.530 | 0.543 | 0.457 | 0.978 | 0.907 |
| Mixed | 0.7 | 0.7 | | | Penalized LR | -0.0044 (0.0034) | 0.0876 | 0.0805 | 0.0071 | 0.793 | 0.555 | 0.610 | 0.183 | 0.999 | 0.192 |
| | | | | | XGBoost | 0.0018 (0.0016) | 0.3390 | 0.4019 | -0.0629 | 1.000* | 0.501 | 0.545 | 0.455 | 0.999 | 0.902 |
| Fixed only | – | – | | 0.30 | Penalized LR | 0.0008 (0.0035) | 0.0527 | 0.0499 | 0.0028 | 0.813 | 0.694 | 0.732 | 0.080 | 1.000 | 0.125 |
| | | | | | XGBoost | -0.0019 (0.0023) | 0.3027 | 0.3564 | -0.0537 | 1.000* | 0.601 | 0.642 | 0.358 | 1.000 | 0.919 |
| Longitudinal only | 0.3 | 0.7 | | | Penalized LR | 0.0013 (0.0017) | 0.0248 | 0.0229 | 0.0019 | 0.808 | 0.683 | 0.733 | 0.075 | 0.194 | 0.057 |
| | | | | | XGBoost | 0.0004 (0.0018) | 0.0452 | 0.0411 | 0.0041 | 0.882 | 0.658 | 0.716 | 0.166 | 0.194 | 0.110 |
| Longitudinal only | 0.7 | 0.7 | | | Penalized LR | -0.0004 (0.0025) | 0.0366 | 0.0349 | 0.0017 | 0.808 | 0.690 | 0.729 | 0.079 | 0.561 | 0.092 |
| | | | | | XGBoost | 0.0003 (0.0020) | 0.1066 | 0.1073 | -0.0007 | 0.952 | 0.658 | 0.694 | 0.257 | 0.561 | 0.288 |
| Longitudinal only | 0.9 | 0.7 | | | Penalized LR | 0.0063 (0.0026) | 0.0527 | 0.0506 | 0.0022 | 0.829 | 0.724 | 0.735 | 0.094 | 0.921 | 0.113 |
| | | | | | XGBoost | 0.0019 (0.0021) | 0.1874 | 0.2009 | -0.0136 | 0.993* | 0.676 | 0.682 | 0.311 | 0.921 | 0.525 |
| Mixed | 0.3 | 0.7 | | | Penalized LR | 0.0009 (0.0033) | 0.0703 | 0.0628 | 0.0075 | 0.819 | 0.634 | 0.678 | 0.141 | 0.978 | 0.160 |
| | | | | | XGBoost | 0.0033 (0.0022) | 0.3304 | 0.3552 | -0.0249 | 1.000* | 0.525 | 0.574 | 0.426 | 0.978 | 0.905 |
| Mixed | 0.7 | 0.7 | | | Penalized LR | -0.0000 (0.0037) | 0.0863 | 0.0785 | 0.0078 | 0.845 | 0.645 | 0.692 | 0.153 | 0.999 | 0.199 |
| | | | | | XGBoost | 0.0003 (0.0020) | 0.3167 | 0.3535 | -0.0369 | 1.000* | 0.541 | 0.593 | 0.407 | 0.999 | 0.904 |
| Fixed only | – | – | 200 | 0.15 | Penalized LR | 0.0002 (0.0013) | 0.0134 | 0.0130 | 0.0004 | 0.708 | 0.667 | 0.678 | 0.030 | 1.000 | 0.029 |
| | | | | | XGBoost | 0.0002 (0.0009) | 0.2119 | 0.2444 | -0.0326 | 0.999* | 0.601 | 0.614 | 0.386 | 1.000 | 0.555 |
| Longitudinal only | 0.3 | 0.7 | | | Penalized LR | 0.0004 (0.0005) | 0.0072 | 0.0066 | 0.0005 | 0.708 | 0.657 | 0.675 | 0.034 | 0.075 | 0.014 |

| Predictors | ICC | ρ | n | $R^2$ | Learner | $O_{same} - C$ (MCSE) | External Brier optimism | $O_{same}$ | Remainder | AUROC naive | AUROC subject | AUROC external | AUROC optimism (naive) | Row-level matching rate | Mean $G_i$ |
|---|---|---|---|---|---|---|---|---|---|---|---|---|---|---|---|
| | | | | | XGBoost | 0.0003 (0.0006) | 0.0148 | 0.0139 | 0.0008 | 0.751 | 0.647 | 0.666 | 0.085 | 0.075 | 0.032 |
| Longitudinal only | 0.7 | 0.7 | | | Penalized LR | 0.0006 (0.0009) | 0.0110 | 0.0105 | 0.0005 | 0.713 | 0.668 | 0.678 | 0.035 | 0.315 | 0.023 |
| | | | | | XGBoost | -0.0002 (0.0010) | 0.0407 | 0.0408 | -0.0001 | 0.809 | 0.641 | 0.660 | 0.149 | 0.315 | 0.096 |
| Longitudinal only | 0.9 | 0.7 | | | Penalized LR | -0.0013 (0.0009) | 0.0108 | 0.0106 | 0.0002 | 0.706 | 0.661 | 0.680 | 0.026 | 0.779 | 0.027 |
| | | | | | XGBoost | -0.0012 (0.0010) | 0.0792 | 0.0816 | -0.0025 | 0.878 | 0.625 | 0.644 | 0.235 | 0.779 | 0.193 |
| Mixed | 0.3 | 0.7 | | | Penalized LR | 0.0011 (0.0011) | 0.0194 | 0.0182 | 0.0013 | 0.709 | 0.637 | 0.648 | 0.061 | 0.932 | 0.039 |
| | | | | | XGBoost | 0.0012 (0.0010) | 0.2173 | 0.2344 | -0.0170 | 0.999* | 0.560 | 0.565 | 0.434 | 0.932 | 0.529 |
| Mixed | 0.7 | 0.7 | | | Penalized LR | -0.0024 (0.0011) | 0.0190 | 0.0185 | 0.0006 | 0.717 | 0.642 | 0.663 | 0.054 | 0.996 | 0.047 |
| | | | | | XGBoost | 0.0004 (0.0010) | 0.2107 | 0.2350 | -0.0243 | 1.000* | 0.566 | 0.583 | 0.416 | 0.996 | 0.533 |
| Fixed only | – | – | | 0.30 | Penalized LR | 0.0029 (0.0013) | 0.0142 | 0.0147 | -0.0004 | 0.786 | 0.757 | 0.760 | 0.026 | 1.000 | 0.030 |
| | | | | | XGBoost | -0.0007 (0.0009) | 0.1967 | 0.2265 | -0.0298 | 0.999* | 0.684 | 0.694 | 0.305 | 1.000 | 0.583 |
| Longitudinal only | 0.3 | 0.7 | | | Penalized LR | -0.0006 (0.0006) | 0.0059 | 0.0048 | 0.0010 | 0.774 | 0.737 | 0.757 | 0.017 | 0.075 | 0.014 |
| | | | | | XGBoost | -0.0004 (0.0005) | 0.0131 | 0.0113 | 0.0018 | 0.806 | 0.728 | 0.748 | 0.058 | 0.075 | 0.032 |
| Longitudinal only | 0.7 | 0.7 | | | Penalized LR | -0.0002 (0.0011) | 0.0092 | 0.0086 | 0.0006 | 0.780 | 0.749 | 0.759 | 0.021 | 0.316 | 0.023 |
| | | | | | XGBoost | -0.0005 (0.0009) | 0.0364 | 0.0354 | 0.0010 | 0.850 | 0.728 | 0.742 | 0.108 | 0.316 | 0.097 |
| Longitudinal only | 0.9 | 0.7 | | | Penalized LR | 0.0004 (0.0013) | 0.0111 | 0.0111 | 0.0000 | 0.780 | 0.751 | 0.760 | 0.020 | 0.775 | 0.027 |
| | | | | | XGBoost | 0.0002 (0.0011) | 0.0733 | 0.0747 | -0.0014 | 0.903 | 0.719 | 0.728 | 0.175 | 0.775 | 0.198 |

| Predictors | ICC | ρ | n | $R^2$ | Learner | $O_{same} - C$ (MCSE) | External Brier optimism | $O_{same}$ | Remainder | AUROC naive | AUROC subject | AUROC external | AUROC optimism (naive) | Row-level matching rate | Mean $G_i$ |
|---|---|---|---|---|---|---|---|---|---|---|---|---|---|---|---|
| Mixed | 0.3 | 0.7 | | | Penalized LR | -0.0000 (0.0011) | 0.0161 | 0.0153 | 0.0009 | 0.766 | 0.714 | 0.727 | 0.039 | 0.932 | 0.039 |
| | | | | | XGBoost | 0.0004 (0.0008) | 0.2015 | 0.2057 | -0.0041 | 0.999* | 0.604 | 0.619 | 0.380 | 0.932 | 0.528 |
| Mixed | 0.7 | 0.7 | | | Penalized LR | -0.0018 (0.0011) | 0.0180 | 0.0172 | 0.0008 | 0.787 | 0.731 | 0.746 | 0.041 | 0.997 | 0.048 |
| | | | | | XGBoost | -0.0007 (0.0009) | 0.1959 | 0.2082 | -0.0123 | 0.999* | 0.632 | 0.644 | 0.355 | 0.997 | 0.538 |
| Longitudinal only | 0.7 | 0.3 | 50 | 0.15 | Penalized LR | -0.0019 (0.0023) | 0.0369 | 0.0359 | 0.0011 | 0.740 | 0.582 | 0.642 | 0.098 | 0.398 | 0.087 |
| | | | | | XGBoost | 0.0015 (0.0025) | 0.1026 | 0.1054 | -0.0028 | 0.920 | 0.563 | 0.614 | 0.306 | 0.398 | 0.243 |
| Mixed | 0.7 | 0.3 | | | Penalized LR | 0.0012 (0.0032) | 0.0919 | 0.0848 | 0.0071 | 0.815 | 0.597 | 0.619 | 0.195 | 0.995 | 0.190 |
| | | | | | XGBoost | -0.0041 (0.0020) | 0.3383 | 0.3934 | -0.0551 | 1.000* | 0.539 | 0.551 | 0.449 | 0.995 | 0.902 |
| Longitudinal only | 0.7 | 0.3 | 200 | | Penalized LR | -0.0009 (0.0009) | 0.0083 | 0.0086 | -0.0003 | 0.702 | 0.657 | 0.680 | 0.022 | 0.188 | 0.022 |
| | | | | | XGBoost | -0.0008 (0.0008) | 0.0328 | 0.0331 | -0.0003 | 0.787 | 0.635 | 0.661 | 0.126 | 0.188 | 0.080 |
| Mixed | 0.7 | 0.3 | | | Penalized LR | -0.0003 (0.0011) | 0.0205 | 0.0202 | 0.0003 | 0.718 | 0.638 | 0.661 | 0.057 | 0.983 | 0.046 |
| | | | | | XGBoost | -0.0000 (0.0008) | 0.2105 | 0.2327 | -0.0222 | 0.999* | 0.556 | 0.578 | 0.422 | 0.983 | 0.528 |

External Brier optimism = $O_{same}$ + remainder. AUROC by the Mann-Whitney formula. *Naive AUROC ≥ 0.99 (ceiling). Row-level matching rate: proportion of held-out rows whose nearest training row (standardized predictors, row-level 10-fold split) belongs to the same subject.

Supplementary Table S14. The intraclass correlation bridge. Mean naive optimism in Arm B at each intraclass correlation, against Arm A at matched predictor count and sample size. Fixed covariates have an intraclass correlation of one by construction, so the Arm A column serves as the reference value. Under LR the values at 0.9 and the Arm A reference value agree to within 0.001 AUROC units in five of six comparisons. Figure 2 presents this comparison graphically.

| Predictors | n | LR: ICC 0.3 | LR: 0.7 | LR: 0.9 | LR: limit | XGB: ICC 0.3 | XGB: 0.7 | XGB: 0.9 | XGB: limit |
|---|---|---|---|---|---|---|---|---|---|
| 2 | 50 | +0.032 | +0.036 | +0.038 | +0.038 | +0.051 | +0.096 | +0.164 | +0.423 |

| Predictors | n | LR: ICC 0.3 | LR: 0.7 | LR: 0.9 | LR: limit | XGB: ICC 0.3 | XGB: 0.7 | XGB: 0.9 | XGB: limit |
|---|---|---|---|---|---|---|---|---|---|
| 2 | 100 | +0.015 | +0.017 | +0.017 | +0.018 | +0.032 | +0.058 | +0.095 | +0.406 |
| 2 | 200 | +0.008 | +0.009 | +0.010 | +0.007 | +0.019 | +0.033 | +0.053 | +0.367 |
| 5 | 50 | +0.093 | +0.104 | +0.109 | +0.109 | +0.190 | +0.311 | +0.385 | +0.419 |
| 5 | 100 | +0.052 | +0.058 | +0.060 | +0.061 | +0.130 | +0.239 | +0.321 | +0.400 |
| 5 | 200 | +0.027 | +0.030 | +0.031 | +0.032 | +0.081 | +0.161 | +0.234 | +0.383 |

Supplementary Table S15. Fixed-predictor composition factorial. All compositions comprise five predictors, so composition is not confounded with dimensionality. Binary predictors are generated at a prevalence of 0.5, which maximizes the number of distinct equivalence classes and is therefore the conservative choice. $u_{raw}$ is the proportion of subjects in a singleton equivalence class defined by raw unbinned values. The upper panel reports all five compositions, averaged across sample size and signal strength; the lower panel gives the sample-size gradient for the two extreme compositions. Classes equals n wherever a continuous covariate is present, every subject then occupying its own class. Values are averaged across 500 iterations per condition. Figure 3 presents this comparison graphically.

| Composition | $u_{raw}$ | Classes | Largest class | LR: $\Delta_{naive}$ | XGB: $AUROC_{naive}$ | XGB: $\Delta_{naive}$ |
|---|---|---|---|---|---|---|
| 5 continuous | 1.000 | n | 1.0 | +0.071 | 1.000 | +0.400 |
| 3 continuous + 2 binary | 1.000 | n | 1.0 | +0.069 | 0.999 | +0.405 |
| 2 continuous + 3 binary | 1.000 | n | 1.0 | +0.069 | 0.999 | +0.405 |
| 1 continuous + 4 binary | 1.000 | n | 1.0 | +0.069 | 0.990 | +0.391 |
| 5 binary | 0.086 | 29.4 | 8.0 | +0.064 | 0.842 | +0.224 |

Sample-size gradient, all-continuous against all-binary, showing that the divergence is carried by the flexible learner:

| Composition | n | $u_{raw}$ | Classes | Largest class | LR: $\Delta_{naive}$ | XGB: $\Delta_{naive}$ |
|---|---|---|---|---|---|---|
| 5 continuous | 50 | 1.000 | 50.0 | 1.0 | +0.113 | +0.417 |
| 5 continuous | 100 | 1.000 | 100.0 | 1.0 | +0.064 | +0.401 |
| 5 continuous | 200 | 1.000 | 200.0 | 1.0 | +0.034 | +0.384 |
| 5 binary | 50 | 0.212 | 25.5 | 4.6 | +0.104 | +0.309 |
| 5 binary | 100 | 0.043 | 30.7 | 7.3 | +0.058 | +0.225 |
| 5 binary | 200 | 0.002 | 32.0 | 12.0 | +0.031 | +0.137 |

The full breakdown of all five compositions by sample size and signal strength appears in Supplementary Table S6.

Supplementary Table S16. Covariance-penalty identity and decomposition in the validation simulation, by condition and learner (100 replicates per condition). $O_{same}$, same-predictor Brier optimism of naive cross-validation; C, covariance penalty; $\Delta$, Brier partitioning gap (subject-level minus naive cross-validated Brier score); EED, estimation-error difference; $C/\Delta$, ratio of the penalty to the gap. Values are means over replicates with Monte Carlo standard errors in parentheses. The final rows ($\rho = 0.3$) are the sensitivity conditions. LR, penalized logistic regression; XGBoost, gradient boosted trees.

| Predictors | ICC | $\rho$ | n | $R^2$ | Learner | $O_{same}$ (MCSE) | C (MCSE) | $\Delta$ (MCSE) | EED (MCSE) | C/$\Delta$ (MCSE) |
|---|---|---|---|---|---|---|---|---|---|---|
| Fixed only | – | – | 50 | 0.15 | Penalized LR | 0.0579 (0.0040) | 0.0530 (0.0002) | 0.0594 (0.0012) | -0.0072 (0.0004) | 0.892 (0.020) |
| | | | | | XGBoost | 0.4019 (0.0022) | 0.4032 (0.0014) | 0.3365 (0.0070) | 0.0630 (0.0020) | 1.198 (0.027) |
| Longitudinal only | 0.3 | 0.7 | | | Penalized LR | 0.0248 (0.0015) | 0.0246 (0.0001) | 0.0278 (0.0006) | -0.0026 (0.0002) | 0.886 (0.020) |
| | | | | | XGBoost | 0.0459 (0.0014) | 0.0467 (0.0003) | 0.0504 (0.0009) | -0.0032 (0.0003) | 0.927 (0.015) |
| Longitudinal only | 0.7 | 0.7 | | | Penalized LR | 0.0437 (0.0029) | 0.0397 (0.0001) | 0.0425 (0.0010) | -0.0039 (0.0003) | 0.933 (0.022) |
| | | | | | XGBoost | 0.1234 (0.0025) | 0.1225 (0.0008) | 0.1196 (0.0024) | 0.0007 (0.0007) | 1.024 (0.020) |
| Longitudinal only | 0.9 | 0.7 | | | Penalized LR | 0.0445 (0.0028) | 0.0480 (0.0002) | 0.0535 (0.0010) | -0.0058 (0.0003) | 0.896 (0.017) |
| | | | | | XGBoost | 0.2192 (0.0029) | 0.2203 (0.0012) | 0.2080 (0.0034) | 0.0149 (0.0014) | 1.059 (0.018) |
| Mixed | 0.3 | 0.7 | | | Penalized LR | 0.0714 (0.0031) | 0.0692 (0.0003) | 0.0759 (0.0014) | -0.0097 (0.0005) | 0.911 (0.019) |
| | | | | | XGBoost | 0.3997 (0.0023) | 0.4011 (0.0013) | 0.3405 (0.0061) | 0.0475 (0.0021) | 1.178 (0.023) |
| Mixed | 0.7 | 0.7 | | | Penalized LR | 0.0805 (0.0036) | 0.0849 (0.0004) | 0.0973 (0.0016) | -0.0134 (0.0007) | 0.873 (0.016) |
| | | | | | XGBoost | 0.4019 (0.0020) | 0.4001 (0.0013) | 0.3503 (0.0060) | 0.0535 (0.0019) | 1.142 (0.021) |
| Fixed only | – | – | | 0.30 | Penalized LR | 0.0499 (0.0038) | 0.0491 (0.0004) | 0.0570 (0.0013) | -0.0079 (0.0005) | 0.861 (0.023) |
| | | | | | XGBoost | 0.3564 (0.0024) | 0.3583 (0.0015) | 0.3134 (0.0063) | 0.0455 (0.0024) | 1.144 (0.024) |
| Longitudinal only | 0.3 | 0.7 | | | Penalized LR | 0.0229 (0.0018) | 0.0216 (0.0001) | 0.0243 (0.0006) | -0.0035 (0.0001) | 0.890 (0.021) |
| | | | | | XGBoost | 0.0411 (0.0018) | 0.0407 (0.0003) | 0.0451 (0.0008) | -0.0057 (0.0003) | 0.901 (0.015) |
| Longitudinal only | 0.7 | 0.7 | | | Penalized LR | 0.0349 (0.0025) | 0.0353 (0.0002) | 0.0387 (0.0009) | -0.0039 (0.0003) | 0.911 (0.022) |
| | | | | | XGBoost | 0.1073 (0.0023) | 0.1070 (0.0008) | 0.1083 (0.0019) | -0.0011 (0.0007) | 0.988 (0.017) |
| Longitudinal only | 0.9 | 0.7 | | | Penalized LR | 0.0506 (0.0027) | 0.0443 (0.0002) | 0.0464 (0.0010) | -0.0049 (0.0003) | 0.953 (0.021) |
| | | | | | XGBoost | 0.2009 (0.0027) | 0.1991 (0.0013) | 0.1791 (0.0035) | 0.0119 (0.0014) | 1.111 (0.022) |
| Mixed | 0.3 | 0.7 | | | Penalized LR | 0.0628 (0.0035) | 0.0620 (0.0003) | 0.0733 (0.0012) | -0.0117 (0.0006) | 0.845 (0.016) |
| | | | | | XGBoost | 0.3552 (0.0026) | 0.3519 (0.0015) | 0.3441 (0.0050) | 0.0170 (0.0033) | 1.023 (0.015) |
| Mixed | 0.7 | 0.7 | | | Penalized LR | 0.0785 (0.0040) | 0.0785 (0.0005) | 0.0948 (0.0019) | -0.0164 (0.0007) | 0.828 (0.019) |
| | | | | | XGBoost | 0.3535 (0.0024) | 0.3532 (0.0015) | 0.3348 (0.0064) | 0.0254 (0.0026) | 1.055 (0.021) |
| Fixed only | – | – | 200 | 0.15 | Penalized LR | 0.0130 (0.0013) | 0.0128 (0.0000) | 0.0131 (0.0002) | -0.0009 (0.0000) | 0.977 (0.019) |

| Predictors | ICC | $\rho$ | n | $R^2$ | Learner | $O_{same}$ (MCSE) | C (MCSE) | $\Delta$ (MCSE) | EED (MCSE) | $C/\Delta$ (MCSE) |
|---|---|---|---|---|---|---|---|---|---|---|
| | | | | | XGBoost | 0.2444 (0.0018) | 0.2442 (0.0015) | 0.2162 (0.0017) | 0.0282 (0.0007) | 1.130 (0.010) |
| Longitudinal only | 0.3 | 0.7 | | | Penalized LR | 0.0066 (0.0005) | 0.0062 (0.0000) | 0.0069 (0.0002) | -0.0006 (0.0000) | 0.904 (0.021) |
| | | | | | XGBoost | 0.0139 (0.0006) | 0.0136 (0.0001) | 0.0146 (0.0002) | -0.0009 (0.0000) | 0.930 (0.011) |
| Longitudinal only | 0.7 | 0.7 | | | Penalized LR | 0.0105 (0.0009) | 0.0099 (0.0000) | 0.0108 (0.0002) | -0.0007 (0.0000) | 0.919 (0.017) |
| | | | | | XGBoost | 0.0408 (0.0009) | 0.0410 (0.0002) | 0.0420 (0.0005) | -0.0007 (0.0001) | 0.975 (0.010) |
| Longitudinal only | 0.9 | 0.7 | | | Penalized LR | 0.0106 (0.0010) | 0.0118 (0.0000) | 0.0130 (0.0003) | -0.0008 (0.0000) | 0.910 (0.018) |
| | | | | | XGBoost | 0.0816 (0.0011) | 0.0828 (0.0004) | 0.0823 (0.0009) | 0.0012 (0.0002) | 1.006 (0.009) |
| Mixed | 0.3 | 0.7 | | | Penalized LR | 0.0182 (0.0011) | 0.0170 (0.0000) | 0.0194 (0.0003) | -0.0017 (0.0001) | 0.880 (0.013) |
| | | | | | XGBoost | 0.2344 (0.0019) | 0.2332 (0.0014) | 0.2179 (0.0019) | 0.0140 (0.0007) | 1.070 (0.009) |
| Mixed | 0.7 | 0.7 | | | Penalized LR | 0.0185 (0.0011) | 0.0208 (0.0000) | 0.0226 (0.0003) | -0.0017 (0.0001) | 0.924 (0.014) |
| | | | | | XGBoost | 0.2350 (0.0019) | 0.2346 (0.0014) | 0.2158 (0.0017) | 0.0202 (0.0007) | 1.087 (0.008) |
| Fixed only | – | – | | 0.30 | Penalized LR | 0.0147 (0.0013) | 0.0118 (0.0000) | 0.0125 (0.0003) | -0.0009 (0.0000) | 0.941 (0.020) |
| | | | | | XGBoost | 0.2265 (0.0016) | 0.2272 (0.0011) | 0.1994 (0.0017) | 0.0251 (0.0006) | 1.139 (0.011) |
| Longitudinal only | 0.3 | 0.7 | | | Penalized LR | 0.0048 (0.0006) | 0.0054 (0.0000) | 0.0063 (0.0001) | -0.0008 (0.0000) | 0.862 (0.019) |
| | | | | | XGBoost | 0.0113 (0.0005) | 0.0118 (0.0001) | 0.0136 (0.0002) | -0.0017 (0.0001) | 0.865 (0.011) |
| Longitudinal only | 0.7 | 0.7 | | | Penalized LR | 0.0086 (0.0011) | 0.0088 (0.0000) | 0.0095 (0.0002) | -0.0007 (0.0000) | 0.927 (0.020) |
| | | | | | XGBoost | 0.0354 (0.0010) | 0.0359 (0.0002) | 0.0376 (0.0004) | -0.0015 (0.0001) | 0.956 (0.010) |
| Longitudinal only | 0.9 | 0.7 | | | Penalized LR | 0.0111 (0.0013) | 0.0107 (0.0000) | 0.0111 (0.0002) | -0.0007 (0.0000) | 0.963 (0.021) |
| | | | | | XGBoost | 0.0747 (0.0013) | 0.0746 (0.0005) | 0.0732 (0.0009) | 0.0004 (0.0002) | 1.018 (0.013) |
| Mixed | 0.3 | 0.7 | | | Penalized LR | 0.0153 (0.0011) | 0.0153 (0.0000) | 0.0168 (0.0003) | -0.0018 (0.0001) | 0.912 (0.017) |
| | | | | | XGBoost | 0.2057 (0.0016) | 0.2052 (0.0013) | 0.2060 (0.0015) | 0.0007 (0.0008) | 0.996 (0.008) |
| Mixed | 0.7 | 0.7 | | | Penalized LR | 0.0172 (0.0011) | 0.0190 (0.0000) | 0.0210 (0.0003) | -0.0017 (0.0001) | 0.905 (0.014) |
| | | | | | XGBoost | 0.2082 (0.0017) | 0.2089 (0.0012) | 0.1989 (0.0016) | 0.0104 (0.0007) | 1.050 (0.008) |
| Longitudinal only | 0.7 | 0.3 | 50 | 0.15 | Penalized LR | 0.0359 (0.0023) | 0.0378 (0.0001) | 0.0428 (0.0009) | -0.0036 (0.0002) | 0.884 (0.020) |
| | | | | | XGBoost | 0.1054 (0.0027) | 0.1039 (0.0007) | 0.1062 (0.0018) | -0.0004 (0.0006) | 0.978 (0.016) |

| Predictors | ICC | ρ | n | $R^2$ | Learner | $O_{same}$ (MCSE) | C (MCSE) | Δ (MCSE) | EED (MCSE) | C/Δ (MCSE) |
|---|---|---|---|---|---|---|---|---|---|---|
| Mixed | 0.7 | 0.3 | | | Penalized LR | 0.0848 (0.0034) | 0.0837 (0.0004) | 0.0945 (0.0017) | -0.0130 (0.0005) | 0.885 (0.018) |
| | | | | | XGBoost | 0.3934 (0.0024) | 0.3975 (0.0013) | 0.3369 (0.0055) | 0.0489 (0.0020) | 1.180 (0.020) |
| Longitudinal only | 0.7 | 0.3 | 200 | | Penalized LR | 0.0086 (0.0009) | 0.0095 (0.0000) | 0.0100 (0.0002) | -0.0007 (0.0000) | 0.954 (0.021) |
| | | | | | XGBoost | 0.0331 (0.0008) | 0.0339 (0.0002) | 0.0349 (0.0005) | -0.0009 (0.0001) | 0.970 (0.012) |
| Mixed | 0.7 | 0.3 | | | Penalized LR | 0.0202 (0.0011) | 0.0205 (0.0000) | 0.0231 (0.0004) | -0.0017 (0.0001) | 0.886 (0.014) |
| | | | | | XGBoost | 0.2327 (0.0016) | 0.2327 (0.0013) | 0.2173 (0.0019) | 0.0181 (0.0007) | 1.071 (0.008) |

Supplementary Table S17. Pooled cross-validated AUROC pessimism in the diagnostic simulation (fixed-only conditions, 200 iterations per condition). $AUROC_{ext}$ is the external AUROC of the model fitted to all subjects. Training size is the mean external AUROC of the ten subject-level fold models minus $AUROC_{ext}$; Pooling is the pooled subject-level 10-fold AUROC minus that mean, so that the two components sum to the pooled optimism. Optimism columns give each estimator minus $AUROC_{ext}$: pooled subject-level 10-fold, mean within-fold AUROC, leave-one-cluster-out (LOCO), and leave-pair-out (LPO; all event-nonevent pairs at n = 50 and 400 random pairs at n = 200). The final column is subject-level optimism on the Brier scale ($Brier_{ext}$ minus $Brier_{subject}$). $R^2 = 0$ is the null-signal case. Monte Carlo standard errors are at most 0.012 AUROC units and 0.006 Brier units. LR, penalized logistic regression; XGBoost, gradient boosted trees.

| | | | | | Components | | Optimism relative to $AUROC_{ext}$ | | | | |
|---|---|---|---|---|---|---|---|---|---|---|---|
| Learner | n | $p_F$ | $R^2$ | $AUROC_{ext}$ | Training size | Pooling | Pooled 10-fold | Within-fold | LOCO | LPO | Brier, subject-level |
| LR | 50 | 2 | 0.00 | 0.499 | 0.000 | −0.082 | −0.082 | +0.007 | −0.106 | 0.000 | −0.002 |
| | 50 | 2 | 0.05 | 0.581 | −0.003 | −0.075 | −0.078 | 0.000 | −0.085 | −0.005 | −0.003 |
| | 50 | 2 | 0.30 | 0.760 | −0.001 | −0.031 | −0.033 | +0.001 | −0.033 | +0.002 | −0.001 |
| | 50 | 5 | 0.00 | 0.500 | 0.000 | −0.051 | −0.051 | −0.001 | −0.056 | 0.000 | −0.005 |
| | 50 | 5 | 0.05 | 0.558 | −0.002 | −0.035 | −0.037 | +0.003 | −0.035 | +0.012 | −0.002 |
| | 50 | 5 | 0.30 | 0.729 | −0.004 | −0.032 | −0.036 | −0.002 | −0.033 | 0.000 | −0.004 |
| | 200 | 2 | 0.00 | 0.499 | 0.000 | −0.041 | −0.041 | +0.002 | −0.062 | +0.001 | 0.000 |
| | 200 | 2 | 0.05 | 0.603 | −0.001 | −0.025 | −0.026 | −0.002 | −0.026 | +0.001 | −0.001 |
| | 200 | 2 | 0.30 | 0.767 | 0.000 | −0.004 | −0.004 | +0.005 | −0.004 | +0.003 | +0.001 |
| | 200 | 5 | 0.00 | 0.501 | 0.000 | −0.027 | −0.027 | −0.001 | −0.031 | −0.003 | −0.001 |
| | 200 | 5 | 0.05 | 0.590 | −0.002 | −0.016 | −0.017 | +0.001 | −0.015 | +0.004 | −0.001 |
| | 200 | 5 | 0.30 | 0.759 | −0.001 | −0.010 | −0.011 | −0.003 | −0.009 | −0.003 | −0.001 |
| XGBoost | 50 | 2 | 0.00 | 0.499 | 0.000 | −0.021 | −0.021 | +0.003 | −0.025 | +0.003 | −0.003 |
| | 50 | 2 | 0.05 | 0.525 | −0.001 | −0.029 | −0.030 | 0.000 | −0.030 | −0.003 | −0.007 |
| | 50 | 2 | 0.30 | 0.641 | −0.004 | −0.030 | −0.035 | −0.008 | −0.032 | −0.006 | −0.008 |
| | 50 | 5 | 0.00 | 0.499 | 0.000 | −0.025 | −0.025 | +0.001 | −0.030 | −0.001 | −0.003 |
| | 50 | 5 | 0.05 | 0.529 | −0.001 | −0.031 | −0.033 | −0.007 | −0.038 | −0.005 | −0.010 |
| | 50 | 5 | 0.30 | 0.641 | −0.004 | −0.021 | −0.024 | +0.004 | −0.023 | +0.006 | −0.002 |
| | 200 | 2 | 0.00 | 0.499 | 0.000 | −0.011 | −0.011 | −0.001 | −0.015 | −0.003 | −0.004 |
| | 200 | 2 | 0.05 | 0.538 | −0.002 | −0.018 | −0.019 | −0.009 | −0.018 | −0.009 | −0.007 |
| | 200 | 2 | 0.30 | 0.687 | −0.003 | −0.002 | −0.005 | +0.003 | −0.003 | +0.003 | −0.001 |

| | | | | | Components | | Optimism relative to $AUROC_{ext}$ | | | | |
|---|---|---|---|---|---|---|---|---|---|---|---|
| Learner | n | $p_F$ | $R^2$ | $AUROC_{ext}$ | Training size | Pooling | Pooled 10-fold | Within-fold | LOCO | LPO | Brier, subject-level |
| | 200 | 5 | 0.00 | 0.500 | 0.000 | −0.006 | −0.006 | +0.004 | −0.005 | +0.005 | −0.003 |
| | 200 | 5 | 0.05 | 0.543 | −0.001 | −0.006 | −0.007 | +0.002 | −0.005 | +0.004 | −0.003 |
| | 200 | 5 | 0.30 | 0.691 | −0.003 | −0.010 | −0.013 | −0.005 | −0.009 | −0.002 | −0.005 |

Supplementary Table S18. Extension of the validation simulation: number of rows per subject ($T = 2, 5, 10$; $R^2 = 0.15$) and null signal ($T = 30$; $R^2 = 0$), $n = 50$, 100 replicates per condition. Fixed-only, $p_F = 5$; longitudinal-only, $p_L = 5$, ICC 0.7, $\rho = 0.7$. O is same-predictor Brier optimism under naive cross-validation, C is the covariance penalty, and z is $(O - C)/MCSE$. $C/\Delta$ is the ratio of the penalty to the Brier partitioning gap. Mean G is the mean cross-validated generalized leverage with its Monte Carlo standard error; Proposition 1 is the first-order value of Section 2.6, derived for penalized logistic regression, and Ratio is mean G divided by that value (for gradient boosted trees the ratio shows the excess over the linear-learner value). Intercept-only gives the leverage of an intercept-only model computed exactly from each realized fold assignment, averaged over replicates, against $(T - 1)/(nT - 1)$. External Brier optimism is $Brier_{ext}$ minus $Brier_{naive}$. AUROC columns give the pooled naive cross-validated and external AUROC. LR, penalized logistic regression; XGBoost, gradient boosted trees.

| | | | | Identity (Brier) | | | | Leverage | | | Intercept-only | | AUROC | |
|---|---|---|---|---|---|---|---|---|---|---|---|---|---|---|
| Learner | Predictor set | T | $R^2$ | O | C | z | $C/\Delta$ | Mean G (MCSE) | Proposition 1 | Ratio | Simulated / exact | External Brier optimism | Naive | External |
| LR | Fixed-only | 2 | 0.15 | 0.0364 | 0.0289 | 1.84 | 0.82 | 0.0659 (0.0004) | 0.0606 | 1.09 | 0.01006 / 0.01010 | 0.039 | 0.699 | 0.644 |
| | | 5 | 0.15 | 0.0422 | 0.0445 | −0.73 | 0.82 | 0.1018 (0.0003) | 0.0964 | 1.06 | 0.01609 / 0.01606 | 0.047 | 0.721 | 0.638 |
| | | 10 | 0.15 | 0.0509 | 0.0498 | 0.30 | 0.86 | 0.1135 (0.0003) | 0.1082 | 1.05 | 0.01806 / 0.01804 | 0.054 | 0.738 | 0.639 |
| | | 30 | 0 | 0.0594 | 0.0587 | 0.21 | 0.87 | 0.1175 (0.0002) | 0.1161 | 1.01 | 0.01935 / 0.01935 | 0.062 | 0.670 | 0.501 |
| | Longitudinal-only | 2 | 0.15 | 0.0243 | 0.0261 | −0.57 | 0.81 | 0.0599 (0.0003) | 0.0561 | 1.07 | 0.01008 / 0.01010 | 0.025 | 0.673 | 0.639 |
| | | 5 | 0.15 | 0.0362 | 0.0378 | −0.52 | 0.82 | 0.0871 (0.0003) | 0.0848 | 1.03 | 0.01606 / 0.01606 | 0.039 | 0.716 | 0.643 |
| | | 10 | 0.15 | 0.0431 | 0.0399 | 1.02 | 0.90 | 0.0917 (0.0002) | 0.0906 | 1.01 | 0.01805 / 0.01804 | 0.045 | 0.734 | 0.636 |
| | | 30 | 0 | 0.0444 | 0.0447 | −0.12 | 0.90 | 0.0895 (0.0002) | 0.0912 | 0.98 | 0.01934 / 0.01935 | 0.046 | 0.662 | 0.500 |
| XGBoost | Fixed-only | 2 | 0.15 | 0.1684 | 0.1618 | 1.92 | 0.99 | 0.3632 (0.0028) | 0.0606 | 5.99 | 0.01006 / 0.01010 | 0.173 | 0.925 | 0.591 |
| | | 5 | 0.15 | 0.3315 | 0.3310 | 0.32 | 1.10 | 0.7486 (0.0011) | 0.0964 | 7.77 | 0.01609 / 0.01606 | 0.291 | 1.000 | 0.579 |
| | | 10 | 0.15 | 0.3797 | 0.3779 | 1.04 | 1.19 | 0.8536 (0.0017) | 0.1082 | 7.89 | 0.01806 / 0.01804 | 0.319 | 1.000 | 0.579 |
| | | 30 | 0 | 0.4503 | 0.4504 | −0.08 | 1.19 | 0.9022 (0.0023) | 0.1161 | 7.77 | 0.01935 / 0.01935 | 0.368 | 1.000 | 0.499 |
| | Longitudinal-only | 2 | 0.15 | 0.0589 | 0.0615 | −0.75 | 0.89 | 0.1401 (0.0015) | 0.0561 | 2.50 | 0.01008 / 0.01010 | 0.065 | 0.728 | 0.596 |
| | | 5 | 0.15 | 0.1143 | 0.1169 | −0.91 | 0.94 | 0.2689 (0.0018) | 0.0848 | 3.17 | 0.01606 / 0.01606 | 0.118 | 0.882 | 0.604 |
| | | 10 | 0.15 | 0.1351 | 0.1297 | 1.82 | 1.00 | 0.2989 (0.0019) | 0.0906 | 3.30 | 0.01805 / 0.01804 | 0.134 | 0.932 | 0.599 |
| | | 30 | 0 | 0.1405 | 0.1379 | 1.08 | 1.05 | 0.2763 (0.0022) | 0.0912 | 3.03 | 0.01934 / 0.01935 | 0.132 | 0.938 | 0.500 |

### Supplementary Text S1. Cross-validated generalized leverage in the empirical illustration

$G_i$ was computed in the empirical cohort to illustrate the penalty where the true probabilities are unknown. The analysis used the reduced configuration of Section 2.8 (101 subjects, 48 with any retinopathy of prematurity), with birth weight and gestational age as fixed predictors and two pairs of oxygenation measures as longitudinal predictors (V1, average $FiO_2$ and severe hypoxemia; V2, average $FiO_2$ and average $SpO_2$), giving five predictor sets (fixed-only, longitudinal-only V1 and V2, mixed V1 and V2). For each set and learner, naive and subject-level 10-fold cross-validation were repeated with 10 fold assignments, $G_i$ was computed for every subject by outcome flipping as in Section 2.7, and $G_i$ under subject-level partitioning was computed as a control. Because $p_i$ was unknown, the penalty was computed with estimated probabilities, which corresponds to Efron's plug-in estimate (Efron, 2004, equation 3.22). The primary estimates were the subject-level cross-validated predictions of penalized logistic regression with the mixed V1 set, used for both learners (Efron, 2004, Remark A); each learner's own subject-level cross-validated predictions and its leave-one-cluster-out predictions were used as sensitivity analyses.

$G_i$ under subject-level partitioning was exactly zero, and $G_i$ under naive partitioning was nonnegative for every subject. Mean $G_i$ under penalized logistic regression was 0.017 to 0.037 across predictor sets. Under gradient boosted trees it was 0.024 for the longitudinal-only sets but 0.48 for the fixed-only set and 0.56 for the mixed sets, so that changing a subject's outcome moved its own naive held-out prediction by about half the probability scale when birth weight and gestational age were included. With the primary plug-in, the ratio of the penalty to the observed Brier partitioning gap was 0.79 to 0.86 under penalized logistic regression and 0.82 to 0.98 under gradient boosted trees, a range similar to that of the simulation for penalized logistic regression. With each learner's own predictions, the ratios for the gradient boosted tree fixed-only and mixed sets were lower (0.61 to 0.80), because leak-free predictions from that learner were close to 0 or 1 and reduced the estimated Bernoulli variances. The illustration is therefore approximate, and the comparison of penalty and gap does not test the identity, which requires the true probabilities.

Supplementary Figure S1. Empirical illustration of cross-validation optimism by predictor configuration and learner, primary outcome (any retinopathy of prematurity, 48 events among 100 subjects). AUROC is shown for naive 10-fold cross-validation (filled circle), subject-level 10-fold cross-validation (open circle), and leave-one-cluster-out cross-validation (filled diamond) under penalized logistic regression (LR, left panel) and gradient boosted trees (XGBoost, right panel). Error bars for subject-level and leave-one-cluster-out estimates represent 95% percentile intervals across 50 fold-assignment replications and DeLong 95% confidence intervals, respectively; wide confidence intervals reflect the small cohort size. Percentile intervals for naive 10-fold estimates are not visible in any configuration because fold-assignment variation was negligible; under gradient boosted trees, naive AUROC additionally reached the scale ceiling of 1.000 in every replicate for the fixed-only and mixed configurations. LR, penalized logistic regression; LOCO, leave-one-cluster-out.

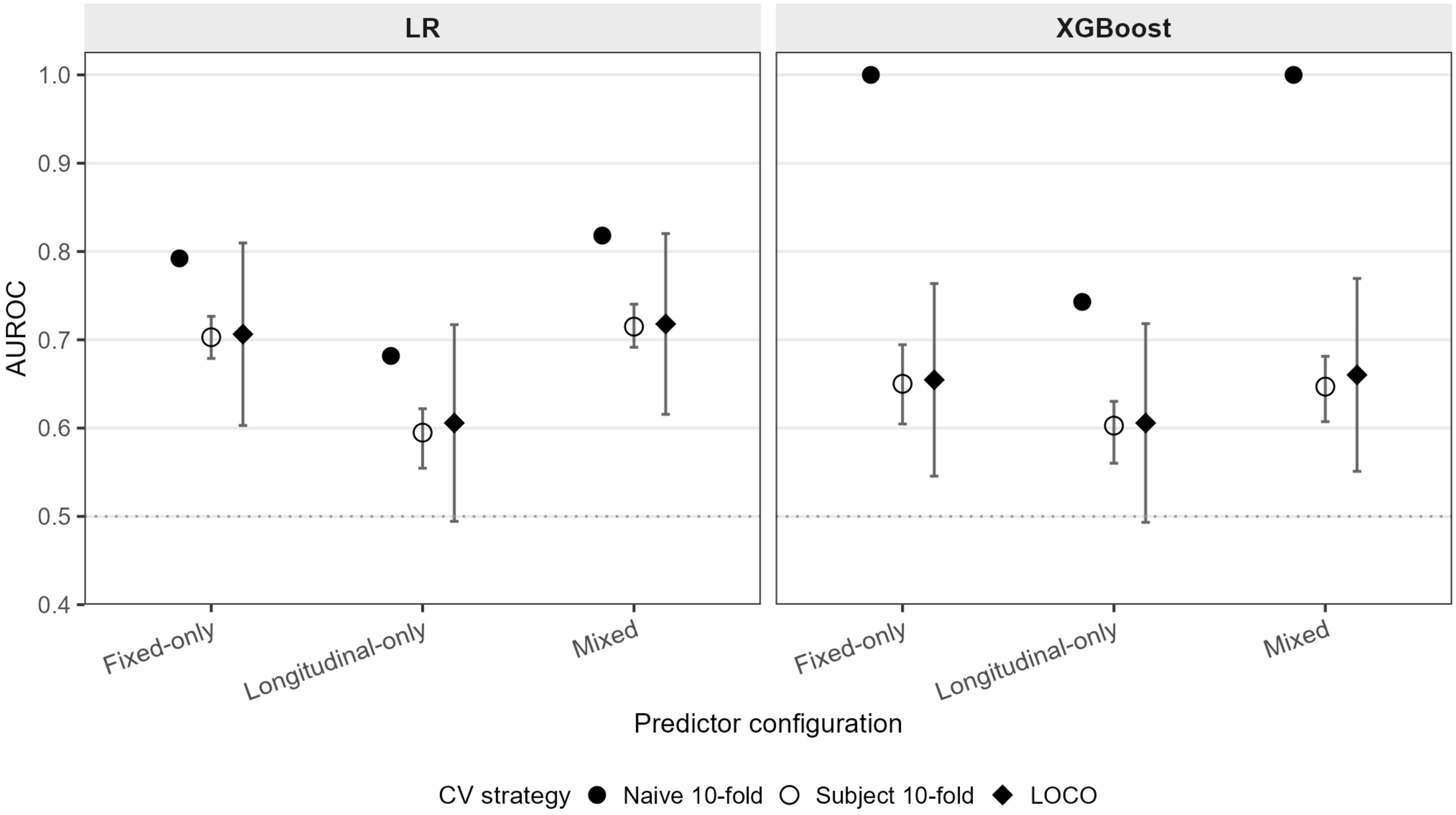
LR
XGBoost
AUROC
1.0
0.9
0.8
0.7
0.6
0.5
0.4
Fixed-only
Longitudinal-only
Mixed
Fixed-only
Longitudinal-only
Mixed
Predictor configuration
CV strategy
Naive 10-fold
Subject 10-fold
LOCO
